# Concordant and sex-specific genetic associations with skinfold thickness among adult Samoans

**DOI:** 10.64898/2026.12.17.26370746

**Authors:** Amit K. Srivastava, Chen’ao Qian, Lauren M. Spor, Toni-Ann J. Yapp, Mohanraj Krishnan, Shuwei Liu, Samantha L. Manna, Lacey W. Heinsberg, Hong Cheng, Take Naseri, Muagututi‘a Sefuiva Reupena, Satupa‘itea Viali, John Tuitele, Ranjan Deka, Nicola L. Hawley, Stephen T. McGarvey, Ryan L. Minster, Charleston W. K. Chiang, Jenna C. Carlson, Daniel E. Weeks

## Abstract

Skinfold thickness serves as a surrogate of subcutaneous body fat distribution which predicts cardiometabolic risk beyond overall obesity. Despite extensive genome-wide association studies (GWAS) of obesity and body fat distribution in various populations, a comprehensive GWAS of skinfold thickness is missing to date, particularly among Samoans who experience a high burden of obesity and cardiometabolic diseases. We performed sex-stratified GWAS of skinfold thickness measured at abdominal, forearm, subscapular, suprailiac, and triceps sites in up to 4,870 adult Samoans (2,062 males, 2,808 females). Meta-analysis identified four conditionally independent genome-wide significant loci including two significantly associated with forearm skinfold (3:12441019:G:T; rs980493892, ∼6kb downstream of *PPARG* and ∼34kb upstream of *TSEN2,* meta-analysis p = 1.04E-13, heterogeneity p = 9.83E-05; and 17:50555682:G:A; rs11559099, 3’ UTR of *SPATA20,* meta-analysis p = 3.62E-16, heterogeneity p = 4.08E-03), one significantly associated with subscapular skinfold (5:18788713:C:T; rs12163980, intergenic, meta-analysis p = 4.40E-08, heterogeneity p = 1.50E-01), and one significantly associated with suprailiac skinfold thickness (1:94129998:T:G; rs11803430, ∼8kb upstream of *ABCA4*, meta-analysis p = 6.89E-09, heterogeneity p = 8.65E-01). Sex-stratified analysis recovered both forearm loci in females and identified an additional locus associated with suprailiac skinfold thickness (rs844589, intronic variant in *SAMD5*, male-stratified p = 4.85E-08, heterogeneity p = 9.31E-05) only in males. The current study reveals both concordant and sex-specific genetic associations with skinfold thickness among adult Samoans.

**Author Summary:** Skinfold thickness represents the fat stored just under the skin which is a predictor of cardiometabolic risk beyond overall obesity. Although several studies have revealed hundreds of genetic regions linked to obesity and body fat distribution, none have focused specifically on skinfold thickness, which although less precise than dual-energy x-ray absorptiometry or magnetic resonance imaging, are more practically collected in large population-based studies. We independently tested over 7 million genetic variants to identify genetic regions linked to skinfold thickness at five body sites – the abdomen, forearm, upper back, upper hip, and upper arm. These measurements were obtained from up to 4,870 adult Samoans including 2,062 males and 2,808 females who experience a high risk of cardiometabolic diseases. Since skinfold measurements differ by sex, we analyzed males and females, separately, then combined the results. The combined results revealed four genetic regions - two linked to forearm skinfold (chromosome 3, *PPARG-TSEN2;* chromosome 17, *SPATA20*), one linked to upper back skinfold (chromosome 5), and one linked to upper hip skinfold (chromosome 1, *ABCA4*). Male-specific analyses identified an additional genetic region linked to upper hip skinfold (chromosome 6, *SAMD5*), while female-specific analyses confirmed the two regions linked to forearm skinfold found in the combined results. The current study elucidates shared and sex-specific genetic links to skinfold thickness in a high-risk understudied population.

## Introduction

Obesity is a major public health concern associated with several health complications, including cardiometabolic diseases [1,2]. Beyond overall obesity, body fat distribution predicts differential risk of cardiometabolic diseases [3–5]. Various fat-depot specific gene expression studies have revealed that visceral fat, stored around internal organs, confers greater health risks for obese individuals than subcutaneous fat [6,7]. Subcutaneous fat, however, is not uniformly benign, as its distribution across body sites is itself associated with cardiometabolic risk, with lower-body depots conferring relative protection and truncal depots relative risk [8,9].

Characterizing these regional differences in disease risk requires measures that extend beyond the visceral-subcutaneous dichotomy to quantify adipose deposition at discrete anatomical sites. Over the years, dual-energy X-ray absorptiometry (DXA), bioelectrical impedance (BIA) and magnetic resonance imaging (MRI) have emerged as gold-standard methods for measuring body fat distribution [10]. Nevertheless, anthropometric measurements such as body mass index (BMI), hip circumference (HC), waist circumference (WC), Waist-Hip ratio (WHR) and skinfold thickness remain extensively used as surrogates for overall obesity as well as body fat distribution. Unlike circumference-based measures, which reflect the combined contributions of subcutaneous fat, visceral fat, muscle, and bone, skinfold thickness isolates the subcutaneous depot and can be assessed at multiple discrete anatomical sites. They have long served as direct input into fat mass (FM) prediction equations [11,12] and are least affected by day-to-day variability as compared to contemporary methods like DXA and BIA [13]. Despite these strengths, skinfold thickness has been markedly underexplored for characterizing subcutaneous fat distribution and obesity.

Family and twin studies have demonstrated substantial heritability (50 – 80%) of skinfold thickness [14–16] with strong genetic correlations (0.75 - 0.98) with BMI and body fat implicating shared genetic pathways in the regulation of subcutaneous adiposity [16]. Yet, while prior GWAS have identified hundreds of genetic loci associated with obesity [17,18], body fat distribution [10,19] and its surrogates like BMI [20], WC, HC, and WHR [19], skinfold thickness has only been examined in a few candidate gene [21], genome-wide [22,23], and genetic risk score [24] association studies and a comprehensive GWAS is missing to date[25]. This knowledge gap is particularly notable among Samoans who experience a disproportionately high burden of obesity and cardiometabolic diseases [26]. Moreover, body fat distribution has evident sexual dimorphism - subtle at early childhood but more pronounced after puberty and shifting again at menopause [27]. While males tend to have more visceral adipose, females tend to have more subcutaneous adipose [28]. Like obesity [29], body fat distribution [10,30], and its anthropometric surrogates [19,31–33], skinfold thickness differs clearly between males and females. Therefore, skinfold thickness warrants a sex-stratified GWAS to understand the genetic architecture of sexual dimorphism in subcutaneous fat distribution.

Here, we present a comprehensive sex-stratified GWAS of BMI-adjusted skinfold thickness measured at five body sites—abdominal, forearm, subscapular, suprailiac, and triceps - in up to 4,870 adult Samoans including 2,062 males and 2,808 females. Meta-analysis across sex revealed four independent loci: two significantly associated with forearm skinfold (lead SNP: 3:12441019:G:T; rs980493892 at 3p25 in *PPARG-TSEN2*; lead SNP: 17:50555682:G:A; rs11559099 at 17q21 in *SPATA20*), one with subscapular skinfold (lead SNP: rs12163980 at 5p14, intergenic), and one with suprailiac skinfold thickness (lead SNP: 5:18788713:C:T; rs11803430 at 1p22 in *ABCA4*). In addition, sex-stratified association analyses recovered both forearm-associated loci in females and identified an additional locus significantly associated with male suprailiac skinfold thickness (lead SNP: rs844589 at 6q24 in *SAMD5* gene). This study not only elucidates the genetic architecture of skinfold thickness but also reveals genetic signatures for sexual dimorphism in skinfold thickness in an underrepresented population.

## Results

### Distribution of skinfold thicknesses in Samoa

Skinfold thicknesses were measured in 4,870 adult Samoans from five cohorts recruited from different years and polities: 1990 American Samoa, 1991 Samoa, 2002 American Samoa, 2003 Samoa, and 2010 Samoa. All skinfold thickness measurements were right censored with a maximum limit of 67 mm (see Methods). A description of skinfold thicknesses along with age and BMI in the combined dataset are presented in Table 1. Cohort-specific distributions of skinfold thicknesses are presented in S1 Figure and S1 Table. Females tended to have greater skinfold thicknesses and BMI than males across all cohorts.

**Table 1:** Sex-stratified distribution of age, BMI and skinfold thicknesses in combined data. While we compared mean of age and BMI, median was compared for skinfold measurements with censored data. Censored datapoints for skinfold measurements were included as 67 mm during median calculation.

|  |  | **Combined Data** |  |  |
| **Trait** | **Statistic** | **Overall**<br>N = 4,870 | **Male**<br>N = 2,062 | **Female**<br>N = 2,808 |
|---|---|---|---|---|
| **Age (years)** | N (non-missing)<br>Missing<br>Min<br>Mean (SD)<br>Max | 4,869<br>1<br>18.0<br>43 (12)<br>88.0 | 2,061<br>1<br>18.0<br>43 (13)<br>88.0 | 2,808<br>0<br>18.0<br>43 (12)<br>83.4 |
| **BMI (kg/m<sup>2</sup>)** | N (non-missing)<br>Missing<br>Min<br>Mean (SD)<br>Max | 4,851<br>19<br>16.7<br>33 (7)<br>76.4 | 2,050<br>12<br>18.6<br>31 (6)<br>76.4 | 2,801<br>7<br>16.7<br>35 (7)<br>69.0 |
| **Abdominal Skinfold (mm)** | N (observed)<br>Censored (%)<br>Missing<sup>1</sup><br>Min<br>Median (Q1, Q3) | 4,085<br>728 (14.9%)<br>57<br>3<br>39 (27.5, 52) | 1837<br>208 (10.1%)<br>17<br>3<br>30 (20.5, 40.5) | 2,248<br>520 (18.5%)<br>40<br>5.5<br>45.5 (35.5, 55.8) |
| **Forearm Skinfold (mm)** | N (observed)<br>Censored (%)<br>Missing<sup>1</sup><br>Min<br>Median (Q1, Q3) | 4,802<br>41 (0.8%)<br>27<br>2<br>10 (7, 14.5) | 2,045<br>0 (0%)<br>17<br>3<br>8 (6, 10.5) | 2,757<br>41 (1.5%)<br>10<br>2<br>12 (8, 18) |
| **Subscapular Skinfold (mm)** | N (observed)<br>Censored (%)<br>Missing<sup>1</sup><br>Min<br>Median (Q1, Q3) | 4,416<br>413 (8.5%)<br>41<br>4<br>34.5 (24.5, 46.5) | 1,912<br>133 (6.5%)<br>17<br>4<br>26 (18, 34.5) | 2,504<br>280 (10%)<br>24<br>5<br>41 (32, 50.5) |
| **Suprailiac Skinfold (mm)** | N (observed)<br>Censored (%)<br>Missing<sup>1</sup><br>Min<br>Median (Q1, Q3) | 4,478<br>327 (6.7%)<br>65<br>3.5<br>34 (22, 45.5) | 2,009<br>35 (1.7%)<br>18<br>3.5<br>22.5 (15, 33.1) | 2,469<br>292 (10.4%)<br>47<br>4<br>41 (31.5, 50) |
| **Triceps Skinfold (mm)** | N (observed)<br>Censored (%)<br>Missing<sup>1</sup><br>Min<br>Median (Q1, Q3) | 4,677<br>170 (3.5%)<br>23<br>4<br>29 (18, 40) | 2,038<br>11 (0.5%)<br>13<br>4<br>17 (13, 22) | 2,639<br>159 (5.7%)<br>10<br>5<br>37.5 (30.5, 44.5) |

*<sup>1</sup>Missing percentage is shown out of overall male or female samples.*

### Phenotypic Correlations among skinfold, anthropometric, and biochemical measurements

We first examined the correlation between skinfold thickness measures and age, BMI, systolic blood pressure (SBP), diastolic blood pressure (DBP), leptin, glucose, insulin, triglycerides, and total, low-density lipoprotein (LDL), and high-density lipoprotein (HDL) cholesterol. We observed significant positive correlations (0.30 ≤ r ≤ 0.82) among skinfold measurements and with BMI, leptin, and insulin in both males and females (S2 Figure). In general, males tended to have slightly stronger correlations among these traits than those in females. Skinfold measurements had moderate correlations (0.14 ≤ r ≤ 0.44) with SBP, DBP, total cholesterol, LDL cholesterol, triglycerides, and glucose (S2 Figure). As expected, skinfold measurements had negative correlations with HDL in both males and females. Interestingly, while most of the skinfold measurements (except forearm skinfold) were positively correlated with triglycerides in males, they were either negatively or not correlated with triglycerides in females. We also observed that age was moderately correlated with skinfold measurements (S2 Figure).

### Genetic associations with Skinfold thicknesses

We performed sex-stratified genome-wide association (GWA) tests for five skinfold measures using Cox mixed effects regression modeling, accounting for fixed effects of age, BMI, cohort, principal components of ancestry, and a random kinship effect, in up to 2,062 adult male and 2,808 adult female Samoans. λ_GC_ ranged between 1.02 and 1.08 for each skinfold measurement (S3-8 Figures).

Meta-analyses of male and female GWAS followed by conditional and joint (COJO) analysis yielded four conditionally independent loci with genome-wide significant marginal association (p < 5E-08, Table 2). Two loci were significantly associated with forearm skinfold thickness (Figure 2): at 3p25 (lead SNP: 3:12441019:G:T; rs980493892, ∼ 6kb downstream of *PPARG* and ∼ 34kb upstream of *TSEN2*, meta-analysis p = 1.04E-13, heterogeneity p = 9.83E-05) and at 17q21 (lead SNP: 17:50555682:G:A; rs11559099, 3’ UTR of *SPATA20*, meta-analysis p = 3.62E-16, heterogeneity p = 4.08E-03). We observed one locus in association with subscapular skinfold thickness at 5p14 (lead SNP: 5:18788713:C:T; rs12163980; intergenic; meta-analysis p = 4.40E-08, heterogeneity p = 1.50E-01) and one locus in association with suprailiac skinfold thickness at 1p22 (lead SNP 1:94129998:T:G; rs11803430, ∼ 8kb upstream of *ABCA4*, meta-analysis p = 6.89E-09, heterogeneity p = 8.65E-01). COJO stepwise selection at a suggestive threshold (p < 5E-06) identified an additional 57 conditionally independent SNPs, including 10 SNPs associated with abdominal, 10 with forearm, 11 with subscapular, 14 with suprailiac and 12 with triceps skinfold thickness (S2-6 Tables). Two of these, both associated with subscapular skinfold thickness on chromosome 17, met the threshold only in the joint model (marginal p = 1.11E-05 and 7.65E-06).

**Table 2:** Summary of genome-wide significant independent SNPs identified from meta-analysis and sex-stratified GWAS. Genome-wide significance (p < 5×10⁻⁸) was assessed on the marginal p values. Table is split into multiple sub-tables - a) GWAS Summary; b) Conditional and Joint analysis; c) Annotation of lead SNPs with Variant Effect Predictor (VEP); d) Bayesian fine mapping with number of SNPs in 95% credible set and top SNP in each credible set with annotation. Frequency and effect correspond to RefA (effect allele). COJO analysis shows estimated frequency, sample size, effect, standard error, p value. Bayesian fine-mapping shows number of SNPs in 95% credible set (cs), number of SNPs with posterior inclusion probability (PIP) > 0.9, 0.5, and 0.1, top hit with corresponding PIP.

| **a) GWAS Summary** |  |  |  |  |  |  |  |  |  |  |  |  |  |  |
|  |  |  |  |  | ***Test Statistics in Meta-analysis*** |  |  | ***Test Statistics in Males*** |  |  | ***Test Statistics in Females*** |  |  |  |
| **Trait<br>(*N*)** | **Analysis Design** | **Nearest Gene** | **SNP** | **RefA** | **Meta-Freq** | **Meta-Effect (SE)** | **Meta-P**<sup>*†*</sup> | **Male-Freq** | **Male-Effect (SE)** | **Male-P** | **Fem-Freq** | **Fem-Effect (SE)** | **Fem-P** | **HET_P** |
|---|---|---|---|---|---|---|---|---|---|---|---|---|---|---|
| Forearm<br>(*Total: 4837, Males: 2041, Females: 2796*) | Meta & Sex-stratified (Female) | PPARG | 3:12441019:G:T | T | 0.150 | 0.256 (0.035) | **1.04E-13** | 0.156 | 0.122 (0.049) | 1.25E-02 | 0.143 | 0.391 (0.049) | **1.12E-15** | 9.83E-05 |
| Forearm<br>(*Total: 4837, Males: 2041, Females: 2796*) | Meta | SPATA20 | 17:50555682:G:A | A | 0.185 | 0.258 (0.032) | **3.62E-16** | 0.179 | 0.160 (0.047) | 5.89E-04 | 0.190 | 0.343 (0.043) | **2.21E-15** | 4.08E-03 |
| Forearm<br>(*Total: 4837, Males: 2041, Females: 2796*) | Sex-stratified (Female) | CACN1AG | 17:50560158:C:T | T | 0.185 | 0.257 (0.032) | **4.56E-16** | 0.179 | 0.157 (0.047) | 7.42E-04 | 0.191 | 0.342 (0.043) | **1.95E-15** | 3.52E-03 |
| Subscapular<br>(*Total: 4824, Males: 2042, Females: 2782*) | Meta | CDH18 | 5:18788713:C:T | T | 0.031 | 0.443 (0.081) | **4.40E-08** | 0.033 | 0.320 (0.118) | 6.48E-03 | 0.030 | 0.553 (0.111) | 6.96E-07 | 1.50E-01 |
| Suprailiac<br>(*Total: 4801, Males: 2042, Females: 2759*) | Meta | ABCA4 | 1:94129998:T:G | T | 0.343 | 0.182 (0.031) | **6.89E-09** | 0.345 | 0.176 (0.048) | 2.30E-04 | 0.342 | 0.186 (0.042) | 7.65E-06 | 8.65E-01 |
| Suprailiac<br>(*Total: 4801, Males: 2042, Females: 2759*) | Sex-stratified (Male) | SAMD5 | 6:147570369:A:G | G | 0.466 | 0.115 (0.030) | 1.30E-04 | 0.465 | 0.253 (0.046) | **4.85E-08** | 0.466 | 0.015 (0.040) | 7.11E-01 | 9.31E-05 |
| **b) Conditional and Joint analysis** |  |  |  |  |  |  |  |  |  |  |  |  |  |  |
|  |  |  |  | **COJO Analysis** |  |  |  |  |  |  |  |  |  |  |
| **Trait** | **Analysis Design** | **SNP** | **RefA** | **Est.<br>Freq** | **Joint beta** | **SE** | **Joint P** | **Est.<br>N** |  |  |  |  |  |  |
| **Forearm** | Meta | 3:12441019:G:T | T | 0.148 | 0.256 | 0.035 | **1.47E-13** | 4792 |  |  |  |  |  |  |
| **Forearm** | Sex-stratified (Female) | 3:12441019:G:T | T | 0.143 | 0.391 | 0.049 | **2.34E-15** | 2726 |  |  |  |  |  |  |
| **Forearm** | Meta | 17:50555682:G:A | A | 0.185 | 0.258 | 0.032 | **5.96E-16** | 4784 |  |  |  |  |  |  |
| **Forearm** | Sex-stratified (Female) | 17:50560158:C:T | T | 0.190 | 0.342 | 0.044 | **3.93E-15** | 2780 |  |  |  |  |  |  |
| **Subscapular** | Meta | 5:18788713:C:T | T | 0.031 | 0.443 | 0.081 | **4.90E-08** | 4879 |  |  |  |  |  |  |
| **Suprailiac** | Meta | 1:94129998:T:G | T | 0.344 | 0.182 | 0.032 | **8.06E-09** | 4793 |  |  |  |  |  |  |
| **Suprailiac** | Sex-stratified (Male) | 6:147570369:A:G | G | 0.464 | 0.253 | 0.047 | **6.07E-08** | 1945 |  |  |  |  |  |  |
| **c) Annotation of lead SNPs** |  |  |  |  |  |  |  |  |  |  |  |  |  |  |
| **Trait** | **Lead SNP** | **Nearby Genes from Lead SNP** | **Consequence** | **Impact** | **Biotype** |  |  |  |  |  |  |  |  |  |
| Forearm | 3:12441019:G:T | ENSG00000296333 | upstream gene variant | MODIFIER | lncRNA |  |  |  |  |  |  |  |  |  |
| Forearm | 17:50555682:G:A | SPATA20;<br>CACNA1G-AS1 | 3’ UTR variant;<br>non-coding transcript exon variant;<br>3 prime UTR variant, NMD transcript variant;<br>downstream gene variant | MODIFIER | Protein coding |  |  |  |  |  |  |  |  |  |
| Forearm | 17:50560158:C:T | SPATA20;<br>CACNA1G;<br>CACNA1G-AS1 | downstream gene variant;<br>upstream gene variant;<br>intron variant, non-coding transcript variant | MODIFIER | Protein coding |  |  |  |  |  |  |  |  |  |
| Subscapular | 5:18788713:C:T | - | intergenic variant | MODIFIER | - |  |  |  |  |  |  |  |  |  |
| Suprailiac | 1:94129998:T:G | - | intergenic variant | MODIFIER | - |  |  |  |  |  |  |  |  |  |
| Suprailiac | 6:147570369:A:G | SAMD5 | downstream gene variant;<br>intron variant | MODIFIER | Protein coding |  |  |  |  |  |  |  |  |  |
| **d) Bayesian fine mapping with number of SNPs in 95% credible set and top SNP in each credible set with annotation** |  |  |  |  |  |  |  |  |  |  |  |  |  |  |
| **Trait** | **Analysis Design** | **Lead SNP** | **Chr** | **Range_cs (kb)** | **SNPs_cs** | **SNPs (pip>0.9)** | **SNPs (pip>0.5)** | **SNPs (pip>0.1)** | **Top_SNP** | **Top_PIP** | **Nearby Genes from Top SNP** | **Consequence** | **Impact** | **Biotype** |
| Forearm | Meta | 3:12441019:G:T | 3 | 149 | 6 | 0 | 1 | 2 | 3:12441019:G:T | 0.628 | ENSG00000296333 | upstream gene variant; regulatory region variant | MODIFIER | lncRNA |
| Forearm | Sex-stratified (Female) | 3:12441019:G:T | 3 | 149 | 5 | 0 | 1 | 1 | 3:12441019:G:T | 0.787 | ENSG00000296333 | upstream gene variant; regulatory region variant | MODIFIER | lncRNA |
| Forearm | Meta | 17:50555682:G:A | 17 | 21.8 | 11 | 0 | 0 | 2 | 17:50559636:T:C | 0.206 | SPATA20;<br>CACNA1G;<br>CACNA1G-AS1 | downstream gene variant; upstream gene variant; intron variant, non-coding transcript variant; regulatory region variant | MODIFIER | Protein coding |
| Forearm | Sex-stratified (Female) | 17:50560158:C:T | 17 | 19.2 | 10 | 0 | 0 | 3 | 17:50550799:A:G | 0.429 | SPATA20 | missense variant; downstream gene variant; non-coding transcript exon variant; 3 prime UTR variant, NMD transcript variant; missense variant, NMD transcript variant | MODERATE | Protein coding |
| Subscapular | Meta | 5:18788713:C:T | 5 | 43.2 | 12 | 0 | 0 | 1 | 5:18788713:C:T | 0.397 | - | Intergenic variant | MODIFIER | - |
| Suprailiac | Meta | 1:94129998:T:G | 1 | 8.9 | 8 | 0 | 0 | 6 | 1:94129998:T:G | 0.229 | - | Intergenic variant | MODIFIER | - |
| Suprailiac | Sex-stratified (Male) | 6:147570369:A:G | 6 | 30.7 | 24 | 0 | 0 | 1 | 6:147579874:A:G | 0.210 | SAMD5 | intron variant; regulatory region variant | MODIFIER | Protein coding |

*<sup>†</sup>Genome-wide significance (P < 5×10 <sup>−8</sup>) was assessed on the marginal p values.*

### Genetic signatures of sexual dimorphism in skinfold thicknesses

Sex-stratified analyses of skinfold thicknesses followed by COJO analyses revealed three conditionally independent loci including two of the loci identified in the meta-analysis as well as an additional locus in association with suprailiac skinfold thickness in males (lead SNP: 6:147570369:A:G; rs844589; intronic variant in *SAMD5*, male-stratified p = 4.85E-08, heterogeneity p = 9.31E-05). These SNPs had the same direction in both males and females, but the magnitude varied (Figure 2; Table 2a). COJO stepwise selection at p < 5E-06 identified an additional 91 conditionally independent SNPs in the sex-stratified analyses. Of these, 6 and 11 SNPs were associated with abdominal skinfold thickness in males and females, respectively; 3 and 9 with forearm; 12 and 11 with subscapular; 12 and 7 SNPs with suprailiac; and 11 and 9 with triceps skinfold thickness (S7-11 Tables).

### Fine mapping of conditionally independent SNPs

Bayesian statistical fine-mapping was performed with PAINTOR v3.1 for every conditionally independent signal from the meta-analysis (61 signals) and the sex-stratified analyses (94 signals including 45 male and 49 female signals), using in-sample LD and four functional annotations (missense, regulatory, UTR and splice-region variants). Annotation enrichment was estimated jointly across all loci in separate fine-mapping of meta-analysis signals, male signals, and female signals. Each signal was fine-mapped in a ±500 kb window assuming one causal variant (exact enumeration), and 95% credible sets were formed by adding variants in decreasing order of posterior inclusion probability (PIP) until the cumulative PIP reached 0.95 (see Methods). Seven signals (two from the meta-analysis and five from the sex-stratified analyses), all with weak lead associations in windows of 2,300–4,700 variants, could not be fine-mapped because PAINTOR’s estimate of the prior effect variance was not positive; they are listed without credible sets (S2-11 Tables). Results for the five genome-wide significant loci are shown in Table 2d.

Among 148 fine-mapped signals, 34 had pure (min |r| > 0.5) 95% credible sets (14 meta-analysis, 14 male and 6 female), including all five genome-wide significant loci. In 47 additional signals (20 meta-analysis, 14 male and 13 female), a single LD block containing the top SNP carried at least 80% of the posterior probability, the remainder being low-PIP variants were added to reach 95% coverage. Likewise in 15 signals (8 meta-analysis, 2 male and 5 female), a major block carried at least 80% and a minor block ≥ 5% of the posterior probability. The remaining 52 signals (17 meta-analysis, 14 male and 21 female) were not localized. Among them, 20 carried at least 80% of the posterior probability on variants that were moderately correlated with the top SNP (|r| ≥ 0.5) but didn’t form a single LD block, while in the other 32 signals credible sets were spread across many weakly correlated variants (median 434 variants per set). Interestingly, localization was less frequent in the female-stratified analysis (24 of 45 signals) than in the meta-analysis (42 of 59) or the male-stratified analysis (30 of 44). The top SNP was either the lead SNP, or in perfect LD with it, at 134 of the 148 signals, and in strong LD with the lead SNP (|r| ≥ 0.8) at the remaining 14 signals (S12 Table).

Fine-mapping of the 3p25 locus (lead SNP: 3:12441019:G:T; rs980493892) associated with forearm skinfold produced credible sets that converged on the *PPARG* region across the meta-analysis and sex-stratified analysis in females. Credible sets from the meta-analysis (6 variants) and the female-stratified analysis (5 variants) both spanned 149 kb (3:12,292,011–12,441,019) and identified the GWAS lead SNP (3:12441019:G:T; rs980493892) as the top variant (PIP 0.63 in the meta-analysis and 0.79 in females; Table 2d). The female credible set was a subset of the meta-analysis set, which additionally contained 3:12314561:A:G (rs149580660).

At 17q21, the two GWAS lead SNPs (17:50555682:G:A, rs11559099, in the meta-analysis and 17:50560158:C:T, rs198537, in females) are ∼4.5 kb apart and in near-perfect linkage disequilibrium (r² > 0.99). Their credible sets from the meta-analysis (11 variants, 21.8 kb) and the female-stratified analysis (10 variants, 19.2 kb) covered the same LD block in the SPATA20 region and shared nine variants, including both GWAS lead SNPs. Neither analysis resolved the signal to a single variant. The top variants were 17:50559636:T:C (rs198536; PIP 0.21), a regulatory region variant near *SPATA20*, *CACNA1G* and *CACNA1G-AS1*, in the meta-analysis and the *SPATA20* missense variant 17:50550799:A:G (rs62621401; PIP 0.43) in females (Table 2d). Because the variants in this block had nearly identical association statistics (Z = 8.02–8.15 in the meta-analysis and Z = 7.71–7.94 in females), their ranking reflects the functional annotation prior rather than the association data.

Fine-mapping of the 5p14 locus (lead SNP: 5:18788713:C:T; rs12163980) associated with subscapular skinfold thickness and the 1p22 locus (lead SNP: 1:94129998:T:G; rs11803430) associated with suprailiac skinfold thickness identified only in the meta-analysis, produced credible sets of 12 and 8 variants (spanning 43.2 and 8.9 kb, respectively), each with the GWAS lead SNP as the top variant (PIP 0.40 and 0.23, respectively; Table 2d). Neither locus was resolved to a single variant. While no protein-coding gene was proximal to the credible-set variants at 5p14, lead SNP at 1p22 lied ∼8 kb upstream to *ABCA4*.

At the 6q24 locus, fine-mapping of the lead SNP (6:147570369:A:G, rs844589) associated with suprailiac skinfold thickness in males (marginal p = 4.85E-08) led a credible set with 24 variants spanning 30.7 kb. The top variant, 6:147579874:A:G (rs7757902; PIP 0.21), is an intronic and regulatory region variant in *SAMD5*, ∼9.5 kb from the GWAS lead variant (Table 2d).

### eQTL analysis

Of the five independently associated lead SNPs from meta- and sex-stratified analyses, four overlapped with the Samoan subcutaneous adipose cis-eQTL summary statistics in 90 participants of the 2010 cohort [34] (one locus, on chromosome 5p14, had no overlapping eQTL variant in the available dataset). At these four loci, a total of 13 genes were tested against the lead variant in the cis-eQTL summary statistics and were evaluated as candidate effector genes (S13 Table).

The strongest single-SNP eQTL evidence was observed at the forearm skinfold locus on chromosome 17q21, where the lead variant rs198537 was associated with expression of the *MYCBPAP* and an *EPN3* antisense lncRNA in adipose tissue (per-SNP Bayes-factor–derived evidence 0.91 and 0.48, respectively), with weaker evidence for EPN3 and several other neighboring genes (S13 Table). Other loci showed weaker per-SNP eQTL evidence; rs980493892 (forearm skinfold, 3p25) was nominally associated with *TSEN2* expression, and rs844589 (suprailiac skinfold, 6q24) with *SAMD5* expression. The suprailiac locus at 1p22 yielded weak evidence for *ABCA4* and *ARHGAP29* at the two lead variants tested.

### Heritability and genetic correlations among skinfold thicknesses

Using GREML implemented via GCTA on individual level data, we estimated SNP heritability of all five skinfolds in males and female separately. SNP heritability estimates ranged from 19% for abdominal skinfold to 32% in subscapular, suprailiac and triceps skinfold thickness. We also used bivariate GREML to estimate within- and between-sex genetic correlations. We observed significant genetic correlations among different skinfold measurements, including a strong genetic correlation among abdominal, subscapular and suprailiac skinfold thickness (r > 0.6). Likewise, forearm and triceps skinfold thickness emerged strongly correlated. Interestingly, genetic correlations within sex across skinfold measure tended to be stronger as compared to those for the same skinfold measure between sexes (S14 Table).

## Discussion

In the current study, we performed meta-analysis and sex-stratified GWAS of five skinfold thicknesses measured at abdominal, forearm, subscapular, suprailiac and triceps sites in up to 4,870 adult Samoans including 2,062 males and 2,808 females from American Samoa and Samoa. While meta-analysis identified four genome-wide significant loci associated with forearm, subscapular and suprailiac skinfold thickness, sex-stratified analyses recovered both forearm loci in females and identified an additional locus associated with suprailiac skinfold thickness in males. In addition, we performed statistical fine-mapping to prioritize candidate causal variants and queried subcutaneous adipose tissue cis-eQTL summary statistics within ± 100 bp of the lead variant at each independently associated locus. We further estimated SNP-heritability and genetic correlations among skinfold thicknesses using individual-level data to estimate the additive genetic contribution to skinfold thicknesses and shared genetic basis for these highly correlated features of body fat distribution.

Bayesian statistical fine-mapping using PAINTOR v3.1 with in-sample LD and functional annotation priors produced credible sets of varying resolution across the identified loci. Although most credible sets (114 of 148 fine-mapped loci) were impure by the criterion used in Sum of Single Effects (SuSiE) [37] (min |r| < 0.5), partitioning them into LD blocks (variants with pairwise |r| ≥ 0.5) revealed why. In about 40% of impure sets, a single block containing the top SNP carried ≥ 80% of the posterior probability and the set was impure primarily due to low-PIP variants added to reach 95% coverage (one LD block; S12 Table). A smaller group had a major and a minor block that could not be merged at |r| ≥ 0.5 (predominantly one LD block; S12 Table). Differences in allele frequency, which limits |r| between variants on the same haplotype, could further lower purity without implying a second signal. In addition, the extended LD expected in a founder population such as Samoa can produce credible sets with many moderately correlated variants with or without forming a single LD block; 20 non-localized sets carried ≥ 80% of the posterior probability on variants correlated with the top SNP without forming a single block, while five pure sets, each forming a single block, spanned more than 500 kb. The remaining impure sets were unresolved, as expected for suggestive signals under a single-causal model, where variants in moderate LD with the lead have similar Bayes factors and no single variant or block stands out.

At the 3p25 locus associated with forearm skinfold thickness, both the meta-analysis and female-stratified analysis converged on credible sets within the *PPARG* gene region. The female credible set (5 variants) was contained within the meta-analysis credible set (6 variants), and both identified the GWAS lead SNP as the top variant, providing converging statistical evidence at the 3p25 locus. *PPARG* encodes the key transcription factor regulating adipocyte differentiation and lipid storage [38], has been implicated in adiposity, type 2 diabetes, and lipid metabolism across multiple populations [39], and is the molecular target of the thiazolidinedione class of antidiabetic drugs [40]. The convergence of both analyses on the *PPARG* locus, combined with its well-established role in adipose biology suggests that *PPARG* is the most plausible causal gene at this locus. In addition, identification of the lead SNP as the top variant in both analyses (PIP 0.63 in the meta-analysis and 0.79 in females) suggests that rs980493892 or a tightly linked variant could be a causal variant contributing to variation in forearm skinfold thickness in adult Samoans.

Interestingly, population allele frequency data indicate that the lead variant at 3p25 (3:12441019:G:T; rs980493892) is restricted to Oceanian samples in HGDP (allele frequency 0.036 in Oceanians, 0.000 in European, African, East Asian, Middle Eastern, Native American, and Central/South Asian samples). Other databases like 1KG and gnomAD show a similar frequency. The frequency of rs980493892 in our combined dataset used for meta-analysis was 0.15 (T). This frequency profile is like the *CREBRF* missense variant rs373863828, which is common among Pacific Islander individuals (minor allele frequency up to ∼25%) but is rare or absent in most other global populations, and which has been shown to influence BMI and type 2 diabetes risk in Polynesian populations [17,35,41–44].

At the 17q21 locus associated with forearm skinfold thickness, the meta-analysis and female-stratified lead SNPs were in near-perfect LD, and their credible sets covered the same ∼20 kb LD block in the *SPATA20* region, sharing nine variants including both lead SNPs. The variants in this block had nearly identical association statistics, so the data alone could not distinguish among them Therefore, their ranking reflects the functional annotation prior: the top-ranked variants were 17:50559636:T:C (rs198536), a regulatory region variant near *SPATA20*, *CACNA1G* and *CACNA1G-AS1*, in the meta-analysis, and the *SPATA20* missense variant 17:50550799:A:G (rs62621401; p.K422R) in females. *SPATA20*, a spermatogenesis associated gene has previously been associated with regional obesity, particularly arm fat [45]. Further sex-stratified eQTL data and targeted experiments in adipocyte models will be required to functionally dissect the role of this locus in adiposity.

Fine-mapping of the 6q24 locus associated with male suprailiac skinfold thickness (lead SNP: rs844589) produced a credible set of 24 variants spanning 30.7 kb within *SAMD5*, with an intronic variant (6:147579874:A:G; rs198537; PIP 0.21) as the top variant. Both the top signal and lead SNP are highly common across various global populations. *SAMD5* has previously been associated with child obesity [46]. The remaining loci, at 5p14 and 1p22, produced credible sets with modest top posterior probabilities. At the 1p22 locus, the lead SNP, which was also the top fine-mapped variant, lies ∼8 kb upstream of *ABCA4*, a gene mainly recognized for its role in retinal photoreceptor function and Stargardt disease [47,48], however a direct role for *ABCA4* in adipose biology has not been previously reported. In contrast, no clear protein-coding candidate gene was proximal to the top fine-mapped variants at 5p14 locus. Follow-up studies will be required to refine the underlying causal variants.

We additionally queried cis-eQTL summary statistics from subcutaneous adipose tissue in 90 participants of the 2010 cohort to identify candidate effector genes at each locus. This analysis served as a single-variant eQTL lookup at each GWAS lead within ± 100 bp rather than a formal regional genetic colocalization analysis; posterior probabilities from fastENLOC in this configuration reflect the strength of the eQTL signal at the lead variant alone and do not distinguish between a shared causal variant and an eQTL in linkage disequilibrium with the trait-associated variant. The strongest single-variant eQTL evidence was observed at the chromosome 17q21 forearm-skinfold locus, where the female-stratified lead variant was associated in adipose tissue with the expression of MYC-binding protein (*MYCBP*) associated protein (*MYCBPAP*) and an Epsin 3 (*EPN3*) antisense long non-coding RNA, with weaker evidence for *EPN3* and several other neighboring genes. Neither *MYCBPAP* nor *EPN3* has been previously implicated in obesity or body fat distribution. Modest single-variant eQTL evidence was also observed for *TSEN2* at chromosome 3p25 and *SAMD5* at chromosome 6q24. While TSEN2 has not been previously reported in association with obesity and body fat distribution, SAMD5 has been previously reported with child obesity [46]. Formal regional colocalization analysis with a larger window and including eQTL data from GTEx subcutaneous adipose tissue is required to confirm whether these eQTL signals share causal variants with the corresponding GWAS associations.

Several limitations are noteworthy in the current study. Because skin compressibility varies with age, sex and individual handling of caliper, skinfold thickness is more susceptible to errors particularly in individuals with obesity [49]. Measurements in all cohorts were taken by trained personnel following standardized anatomical landmarking procedures (see Methods), which should limit but not eliminate this source of error. Although the current study includes the largest sample size for genome-wide association study of skinfold thickness in adult Samoans, the moderate sample size provides limited power to detect genome-wide association particularly for low frequency variants. Due to small sample size and relatedness among them, genetic correlations could be biased and further examination with larger set of unrelated samples will be required. Further, genetic colocalization with a larger window spanning each GWAS hit, evolutionary analysis and in-vitro studies in adipocyte models are needed to reveal functional and evolutionary consequences of these top signals obtained from Bayesian fine-mapping.

The current study identified shared and sex-specific genetic associations with forearm, subscapular and suprailiac skinfold thickness suggesting the influence of common genetic variants on regional adiposity in a founder population. A significant sex-heterogeneity at three of the five loci (*PPARG*, *SAMD5*, and CACNA1G-SPATA20; heterogeneity P = 9.8×10^⁻5^ to 3.5×10⁻³) indicates that part of the genetic architecture of skinfold thickness is sex-specific. As the most comprehensive GWAS of skinfold thickness in adult Samoans and American Samoans to date, this study highlights the importance of site-specific skinfold measurements for studying the genetic underpinnings of subcutaneous fat distribution beyond overall adiposity.

## Methods

### Study participants

Participants included in the current study were recruited from American Samoa and Samoa during early 1990s (1990-91), early 2000s (2002-03) and 2010. The 1990 American Samoa cohort included a total of 308 participants (143 males, and 165 females) and the 1991 Samoa cohort included 516 participants (243 males, and 273 females). The participants recruited between 1990-91 were from a longitudinal study of adiposity and cardiovascular disease risk factors and were free from diagnoses of hypertension and type 2 diabetes at time of enrollment [50–52]. The 2002 American Samoa cohort consisted of 531 participants (223 males, and 308 females) and the 2003 Samoa cohort included 413 participants including 201 males, and 212 females. The 2002-03 cohorts were recruited as an extended family-based genetic linkage study of cardiometabolic traits; participants were unselected for obesity or related phenotypes [53–56]. The 2010 cohort consisting of 3,102 participants (1,252 males, and 1,850 females) were recruited from Samoa for a population-based study of adiposity and cardiometabolic disease risk factors and participants were unselected for obesity or related phenotypes [26]; data from this cohort is available via dbGaP (accession number: phs000914.v1.p1). Across all cohorts, participants self-reported Samoan ancestry (having four Samoan grandparents). Additional details about the sample selection, data collection methods, phenotyping methods, including the laboratory assays, and comparison of the cohorts have been previously reported [26,35,36]. The studies were approved by the institutional review boards of The Miriam Hospital, Providence, RI, Brown University, the American Samoa Department of Health, and the Health Research Committee of the Samoa Ministry of Health. Consent forms were written in Samoan and study procedures were explained to participants by bilingual research staff. All participants gave written informed consent.

In each cohort, anthropometric traits including height, weight, body composition, circumferences, and skinfold thicknesses were measured. Prior to skinfolds measurement, careful marks were created using pencil on the left side of the body. All landmarks were either on the trunk of the body or at midpoints between two well defined bones on the limbs. A caliper with maximum limit of 67 mm was used for all measurements. If skinfolds were beyond limit, the maximum value of 67 mm was recorded and marked as censored for analysis. In addition, peripheral whole blood samples were collected for biochemical and genetic assays from fasting participants.

### Genotyping, imputation, and quality control

Participants were genotyped using two different platforms. Genotyping of the 1990, 1991, 2002, and 2003 cohorts was performed using the Infinium Global Screening Array-24 v.3.0 BeadChip (Illumina) with custom content; genotyping of the 2010 cohort was performed on the Affymetrix Genome-Wide Human SNP 6.0 array [36]. We performed extensive quality control using a pipeline developed by Laurie et al. [57]. Additional details for sample genotyping and genotype quality control are described in Minster et al. [35]. We performed genome-wide genotype imputation separately for each genotyping platform using a Samoan-specific genotype reference pane l[58]. We retained imputed genotype dosages from variants with imputation r² > 0.3.

### Phenotypic correlation among skinfold, anthropometric and biochemical measurements

For correlation analyses, we truncated skinfold measurements that exceeded caliper limits at the maximum value (67) and used Spearman’s rank correlation to measure correlation among skinfold, anthropometric and biochemical measurements. We compared central tendency between males and females using the mean (for age and BMI) and median for skinfold thickness measurements (Table 1; S1 Table).

### Genetic analyses

To account for the right censoring of the skinfold measurements, we used the Cox Mixed-Effects Model for Genome-Wide Association Studies (COXMEG) [59] to test SNP association with skinfold measurements. All analyses were performed in a combined dataset, including five cohorts - American Samoa (1990), Samoa (1991), American Samoa (2002), Samoa (2003), and Samoa (2010) (Figure 1, S1 Table). GWA tests were performed using 7,482,021 SNPs with minor allele frequency (MAF) > 1% and imputation r^2^ > 0.3. As there were significant differences between male and female skinfold measurements, we performed sex-stratified analyses adjusting for fixed effects of age (mean-centered) and age^2^, cohort, BMI, and the first four principal components of ancestry, and a SNP-based empirical kinship matrix as random effect. We used sex-stratified GWAS output to perform meta-analysis of males and females using an inverse-variance analysis scheme via the METAL [60]. After harmonizing the METAL output with PLINK files such that A1 allele in METAL output is consistent with A1 allele in PLINK file [61], we performed post-GWAS analyses to detect secondary signals and causal variations within ± 500 kb of each independently associated SNP. We performed conditional and joint analysis (COJO) [62] implemented via *cojo-selct* in GCTA [63] with default options (collinearity cutoff = 0.9 and window size = 10 Mb) to detect secondary signals. Two Subscapular signals on chromosome 17 met the selection threshold (5.00×10⁻⁶) only in the joint model (marginal p values - 1.11×10⁻⁵ and 7.65×10⁻⁶). We used all independently associated variations identified from COJO to perform PAINTOR analysis [64,65] which utilizes a Bayesian approach to detect the variations with their posterior probability of causation in a user provided window (± 500 kb). We extracted all SNPs within ± 500 kb of each independent SNP; annotated with Variant Effect Predictor (VEP) [66] command-line tool; calculated the LD correlation matrix for these SNPs via PLINK V1.9 and ran PAINTOR analysis via PAINTOR V3.1 [64,65] assuming one causal variant (exact enumeration) to estimate posterior probabilities of causality for each variant in the region. Functional annotations predicted via VEP were categorized as missense, regulatory, UTR, and splice-region variants which were used in calculation of priors in PAINTOR analysis. We also created 95% credible set for each locus (independent hit identified from COJO) by ranking variants by posterior probability until the cumulative posterior probability reached 0.95.

**Figure 1:**
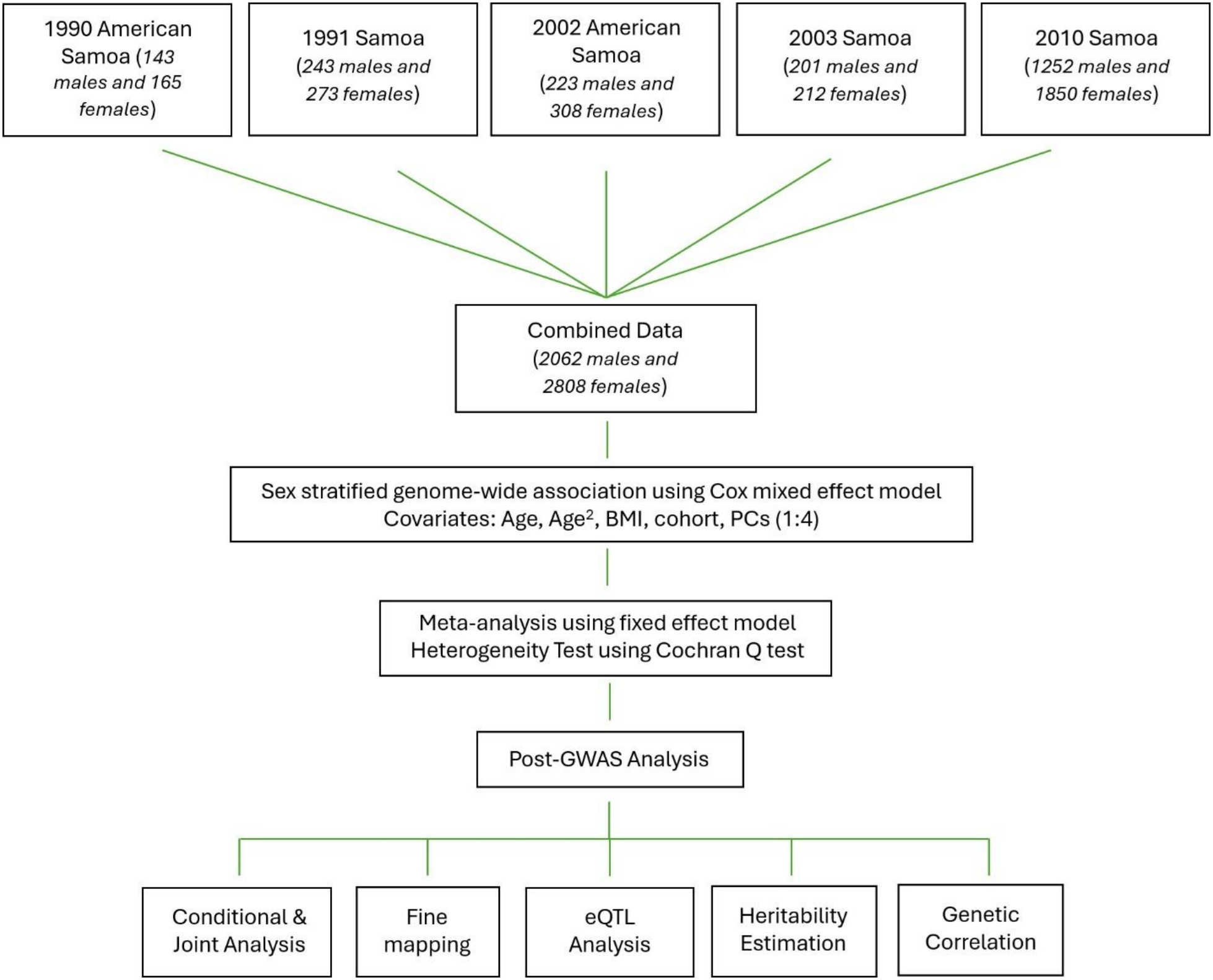
Schematic of study design for sex-stratified GWAS, meta-analysis and post-GWAS analyses using combined data from all cohorts

**Figure 2:**
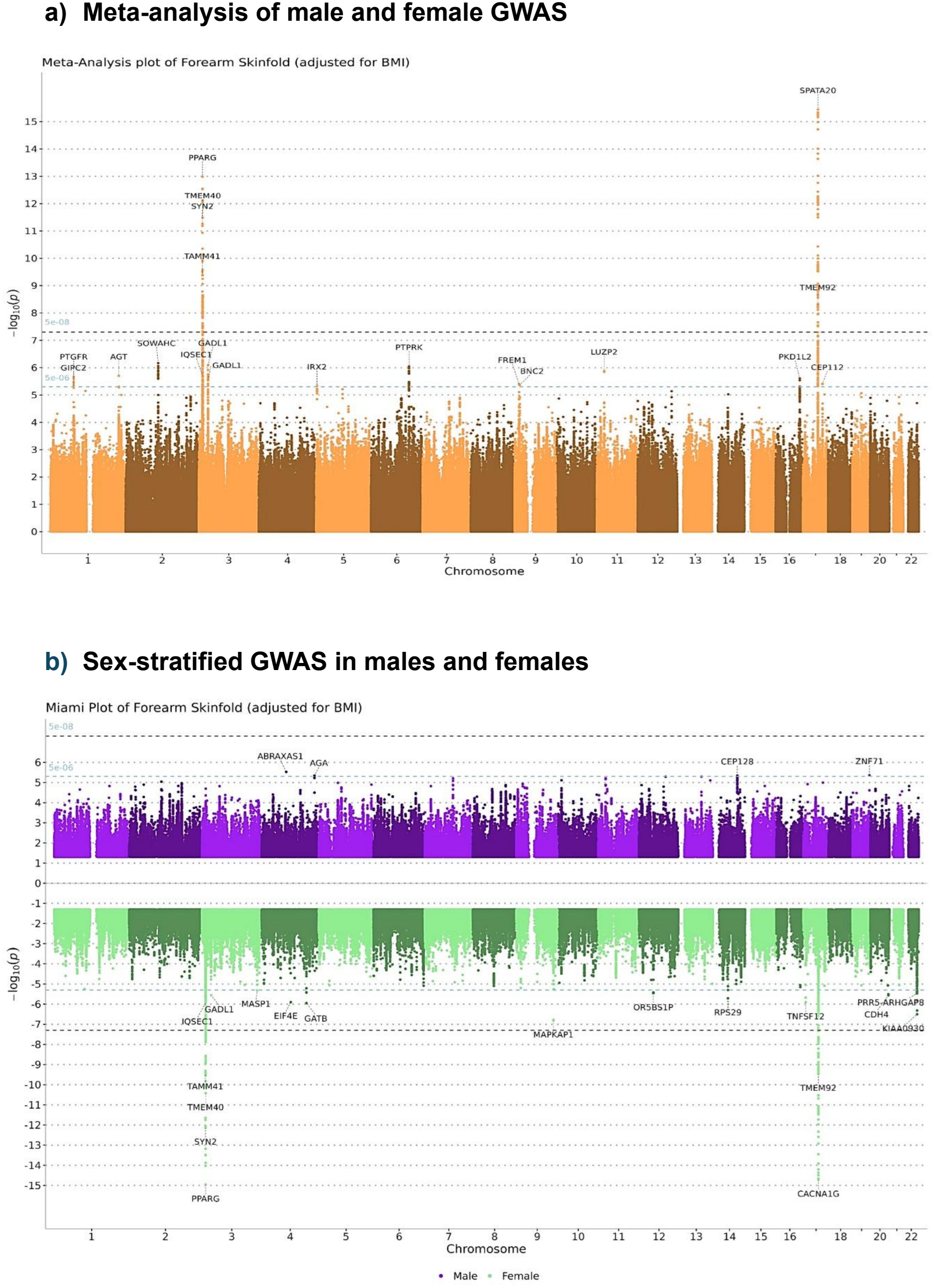
Genome-wide associations of forearm skinfold thickness adjusted for BMI, cohorts, PCs1-4, genetic relatedness and up to second polynomial of age in a) meta-analysis represented as Manhattan plot, and b) sex-stratified GWAS represented as Miami plot (top plot shows genome-wide associations in males whereas bottom plot shows genome-wide associations in females). Red and light blue dashed horizontal lines represent genome-wide (5E-08) and suggestive (5E-06) significance thresholds, respectively. Genes were annotated at suggestive significance thresholds. P values on the y axis are represented as –log_10_(p), however, to keep consistency with axis convention values below 0 (p values for female GWAS) are shown as negative.

**Figure 3:**
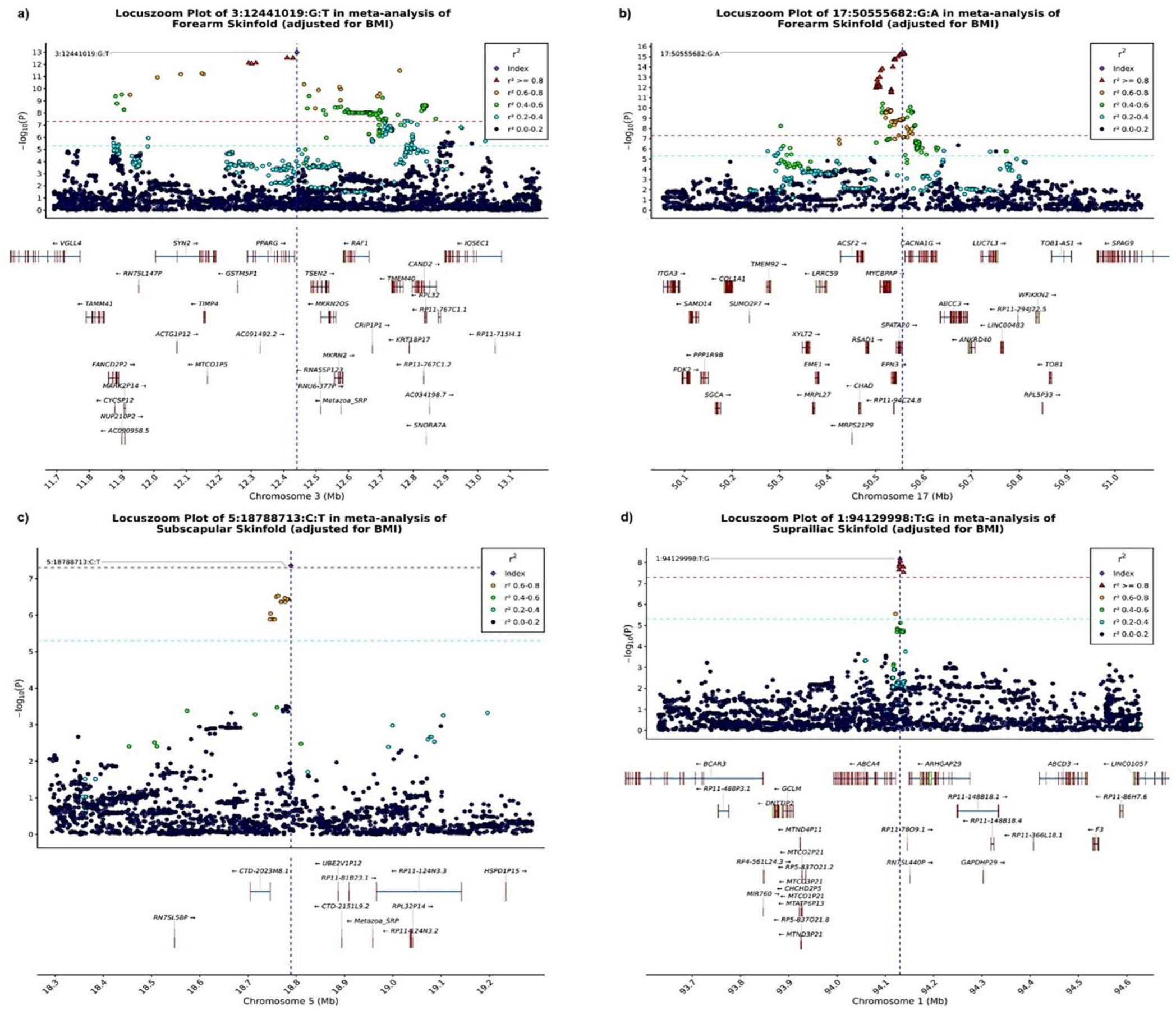
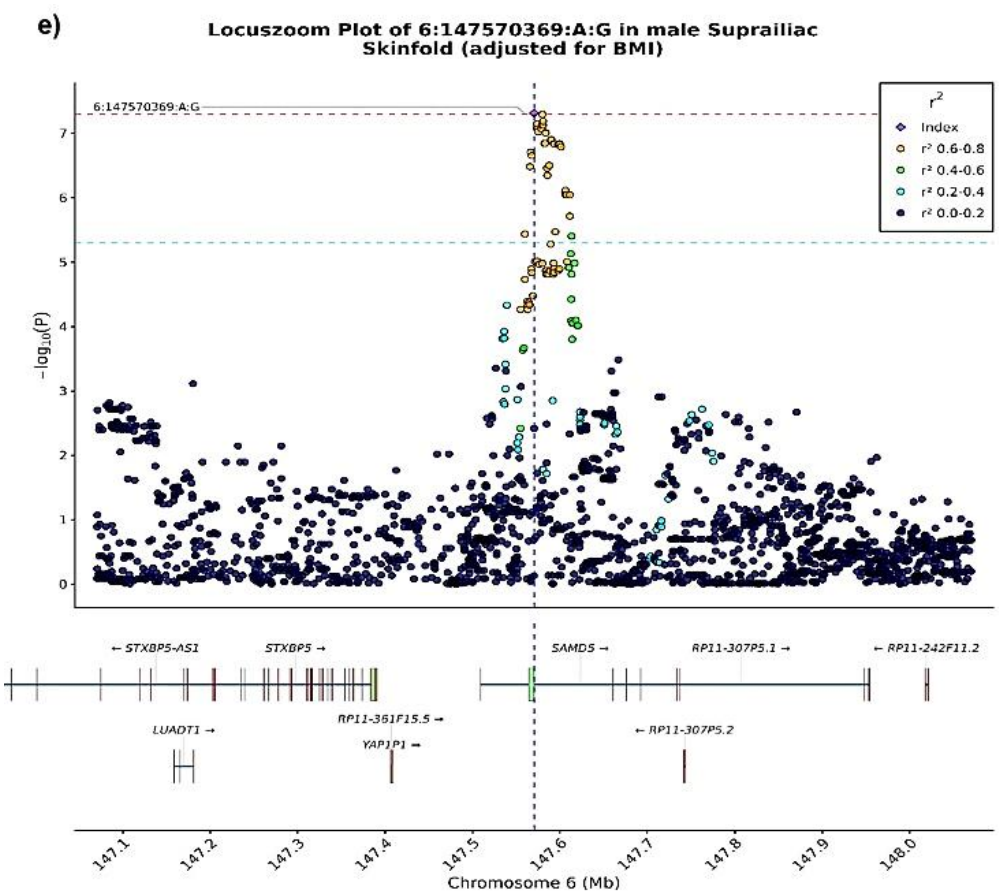
Regional Plots of genome-wide significant loci identified from a) Meta-analysis, and b) Sex-stratified GWAS. Red and cyan dashed horizontal lines represent genome-wide (5E-08) and suggestive (5E-06) significance thresholds, respectively. Blue vertical line shows exact location of index SNP on x-axis. Exons in genes are represented by vertical bars filled with green and bordered as red rectangle.

**Figure 4:**
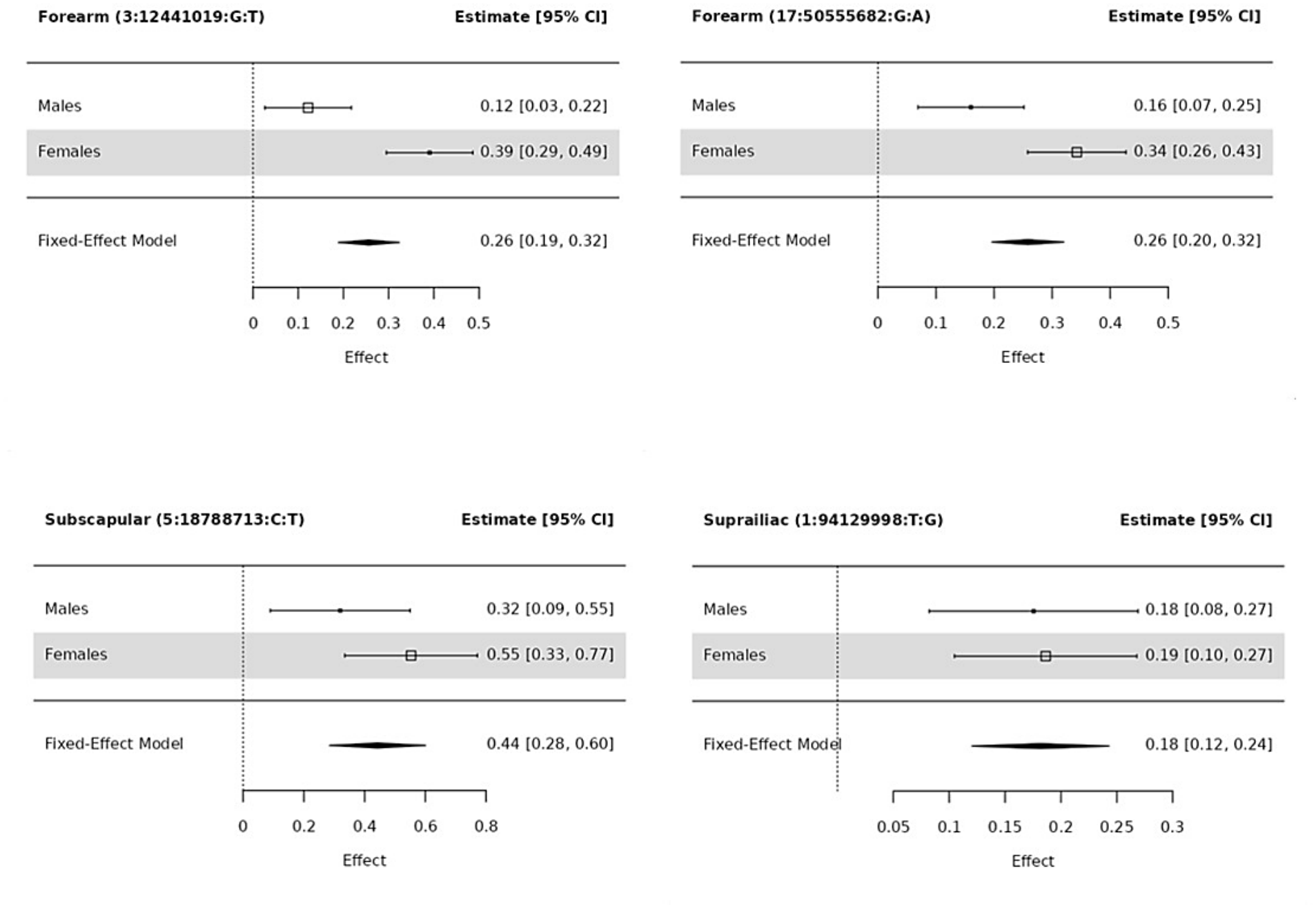
Forest plots of independent SNPs associated with forearm, subscapular, and suprailiac skinfold thickness identified from meta-analysis. Effects from male and female GWAS were combined using fixed effect model.

We further calculated the purity of credible sets as in Sum of Single Effects (SuSiE) [37] - the minimum absolute pairwise LD correlation (|r|) among the variants of each 95% credible set, using the in-sample LD matrix used for fine-mapping. The sets with min(|r|) ≥ 0.5 were considered pure. To characterize impure sets, each credible set was partitioned into LD blocks by complete-linkage clustering at a distance (1 − |r|), cut at |r| = 0.5, so that all pairs of variants within a block had |r| ≥ 0.5. For each set we computed the number of blocks, the size and cumulative posterior inclusion probability (PIP) of the top LD block and the next block. In addition, we computed the number and cumulative PIP of variants with |r| ≥ 0.5 with the top SNP. Sets were categorized as localized to one LD block when the top LD block carried ≥ 80% of the set’s PIP and no other block carried ≥ 0.05; as localized predominantly to one LD block when top block carried ≥ 80% of the set’s PIP and a second block carried PIP ≥ 0.05; and as not localized otherwise. We also calculated the LD (|r|) between each lead SNP and the top SNP of its credible set.

To explore if the independently associated SNPs from our meta-analysis and sex-stratified analyses were associated with the expression of nearby genes in adipose tissue, we queried cis-eQTL summary statistics from subcutaneous adipose tissue in 90 participants from the 2010 cohort. Subcutaneous white adipose tissue biopsies (∼100 mg, upper buttock) were collected in early 2019 from 118 Samoan participants in the Soifua Manuia Study, balanced by sex while excluding individuals with diabetes, relevant disease history, or recent pregnancy [67]. Since SNPs 17:50555682:G:A (rs11559099) and 17:50560158:C:T (rs198537) were physically close and in strong LD with each other (r^2^ > 0.99), we used only one SNP (rs198537) with smaller p value in sex-stratified GWAS for eQTL analysis. For each of the five unique lead SNPs including 4 SNPs from meta-analysis and 1 identified from sex-stratified GWAS of male suprailiac skinfold thickness, we identified all genes for which the lead variant was tested in the cis-eQTL summary statistics. We ran fastENLOC v3.1 in summary mode which uses GWAS and eQTL beta/SE estimates as input. In this mode, fastENLOC computes per-SNP approximate Bayes factors to derive gene-level regional colocalization probability (GRCP) and a gene-level locus colocalization probability (GLCP). Under the current setting where each GWAS lead SNP was queried within ± 100 bp, the GRCP estimates reflect the strength of the eQTL signal at the lead variant i.e. the probability that the lead variant is the causal variant for both GWAS trait and eQTL. However, it does not distinguish between a shared causal variant and an eQTL in linkage disequilibrium with the trait-associated variant.

We also performed heritability and genetic correlation among skinfold measurements to estimate the overall phenotypic variance attributable to genetic components and elucidate the shared genetic architecture of skinfold thickness. We performed bivariate-GREML [68] implemented via GCTA [63] using individual level genome-wide data with MAF > 0.01 to estimate the pairwise genetic correlation as well as heritability of each skinfold. Due to small sample size and relatedness among them, the estimates could be biased.

## Author contributions

AKS – Formal Analysis, Methodology, Investigation, Software, Validation, Visualization, Writing – original draft, Writing – review & editing

CQ – Methodology, Software

LMS – Data curation, Writing – review & editing TJY – Formal Analysis, Writing – review & editing MK – Data curation, Software

SL – Data curation, Software

SLM – Project administration, Resources, Writing – review & editing LWH – Visualization, Project administration, Writing – review & editing HC – Data curation, Resources, Investigation

TN – Project administration

MSR – Data curation, Project administration

SV – Project administration, Writing – review & editing JT – Data curation

RD – Data curation, Resources, Investigation, Funding acquisition

NLH – Data curation, Funding acquisition, Project administration, Writing – review & editing STM – Data curation, Funding acquisition, Project administration, Writing – review & editing

RLM – Conceptualization, Funding acquisition, Methodology, Project administration, Supervision, Writing – review & editing

CWKC – Funding acquisition, Writing – review & editing

JCC – Conceptualization, Funding acquisition, Methodology, Project administration, Supervision, Writing – review & editing

DEW – Conceptualization, Funding acquisition, Methodology, Project administration, Supervision, Writing – review & editing

## Data Availability

All data produced in the present study are available upon reasonable request to the authors

## Acknowledgement

We are extremely grateful to the Samoan participants of the study, local village authorities, and the many Samoan and other field workers over the years. We would like to thank the Samoan Ministry of Health, the Samoa Bureau of Statistics, and the Samoan Ministry of Women, Community and Social Development for their support of this research.
Molecular data for the Trans-Omics in Precision Medicine (TOPMed) program was supported by the National Heart, Lung, and Blood Institute (NHLBI). Genome Sequencing for NHLBI TOPMed: Samoan (phs000972.v5.p1) was performed at New York Genome Center Genomics (HHSN268201500016C) and Northwest Genomics Center (HHSN268201100037C). Core support including centralized genomic read mapping and genotype calling, along with variant quality metrics and filtering was provided by the TOPMed Informatics Research Center (3R01HL117626-02S1; contract HHSN268201800002I). Core support including phenotype harmonization, data management, sample-identity QC, and general program coordination was provided by the TOPMed Data Coordinating Center (R01HL120393; U01HL120393; contract HHSN268201800001I). We gratefully acknowledge the studies and participants who provided biological samples and data for TOPMed.

This work was funded by the National Institute of Health grants R01HL093093 (STM), R01HL133040 (RLM), R01AG09375 (STM), R01HL52611 (MI Kamboh), R01DK59642 (STM), and R01DK55406 (RD). Genotyping was performed in the Core Genotyping Laboratory at the University of Cincinnati, funded by National Institutes of Health grant P30ES006096 (SM Ho).

## Supplementary Figures and Tables

### Supplementary Figures

**S1 Figure:** Cohort-wise distribution of a) abdominal, b) forearm, c) subscapular, d) suprailiac, e) triceps skinfold thickness. Each sub-figure is arranged into two rows where top row represents distribution among males and bottom row represents distribution among females. Each column represents each cohort – from left to right American Samoa (1990), Samoa (1991), American Samoa (2002), Samoa (2003) and Samoa (2010). Horizontal dashed line shows limit of detection i.e. maximum limit of caliper (67 mm).

**S2 Figure:** Phenotypic Correlation among skinfold, anthropometric and biochemical measurements. Spearman rank correlations were examined among skinfold measurements, anthropometric traits like age, and BMI and biochemical measurements commonly used as predictors for cardiometabolic diseases like Glucose, Insulin, Leptin, Cholesterol, LDL, Triglyceride, HDL, systolic blood pressure (SBP) and diastolic blood pressure (DBP). Skinfold measurements are mentioned as ABD_SKF, FOR_SKF, SUB_SKF, SUP_SKF, and TRI_SKF which represent abdominal skinfold, forearm skinfold, subscapular skinfold, suprailiac skinfold, and triceps skinfold thickness, respectively.

**S3 Figure:** GWAS of abdominal skinfold thickness adjusted for BMI, cohorts, PCs1-4, genetic relatedness and up to second polynomial of age in a) meta-analysis represented as Manhattan plot, b) sex-stratified GWAS represented as Miami plot (top plot shows genome-wide associations in males whereas bottom plot shows genome-wide associations in females), c) QQ plot of observed and expected p values in meta-analysis, d) QQ plot of observed and expected p values in male-stratified GWAS, and e) QQ plot of observed and expected p values in female-stratified GWAS. Red and light blue dashed horizontal lines in Manhattan and Miami plots represent genome-wide (5E-08) and suggestive (5E-06) significance thresholds, respectively. Genes were annotated at suggestive significance thresholds. Subtitles in QQ plots depict genomic inflation (λ). Red dashed slope represents reference line in QQ plots.

**S4 Figure:** QQ plots of observed and expected p values in a) meta-analysis, b) male-stratified, and c) female-stratified GWAS of forearm skinfold thickness. Subtitles in QQ plots depict genomic inflation (λ). Red dashed slope represents reference line in QQ plots.

**S5 Figure:** GWAS of subscapular skinfold thickness adjusted for BMI, cohorts, PCs1-4, genetic relatedness and up to second polynomial of age in a) meta-analysis represented as Manhattan plot, b) sex-stratified GWAS represented as Miami plot (top plot shows genome-wide associations in males whereas bottom plot shows genome-wide associations in females), c) QQ plot of observed and expected p values in meta-analysis, d) QQ plot of observed and expected p values in male-stratified GWAS, and e) QQ plot of observed and expected p values in female-stratified GWAS. Red and light blue dashed horizontal lines in Manhattan and Miami plots represent genome-wide (5E-08) and suggestive (5E-06) significance thresholds, respectively. Genes were annotated at suggestive significance thresholds. Subtitles in QQ plots depict genomic inflation (λ). Red dashed slope represents reference line in QQ plots.

**S6 Figure:** GWAS of suprailiac skinfold thickness adjusted for BMI, cohorts, PCs1-4, genetic relatedness and up to second polynomial of age in a) meta-analysis represented as Manhattan plot, b) sex-stratified GWAS represented as Miami plot (top plot shows genome-wide associations in males whereas bottom plot shows genome-wide associations in females), c) QQ plot of observed and expected p values in meta-analysis, d) QQ plot of observed and expected p values in male-stratified GWAS, and e) QQ plot of observed and expected p values in female-stratified GWAS. Red and light blue dashed horizontal lines in Manhattan and Miami plots represent genome-wide (5E-08) and suggestive (5E-06) significance thresholds, respectively. Genes were annotated at suggestive significance thresholds. Subtitles in QQ plots depict genomic inflation (λ). Red dashed slope represents reference line in QQ plots.

**S7 Figure:** GWAS of triceps skinfold thickness adjusted for BMI, cohorts, PCs1-4, genetic relatedness and up to second polynomial of age in a) meta-analysis represented as Manhattan plot, b) sex-stratified GWAS represented as Miami plot (top plot shows genome-wide associations in males whereas bottom plot shows genome-wide associations in females), c) QQ plot of observed and expected p values in meta-analysis, d) QQ plot of observed and expected p values in male-stratified GWAS, and e) QQ plot of observed and expected p values in female-stratified GWAS. Red and light blue dashed horizontal lines in Manhattan and Miami plots represent genome-wide (5E-08) and suggestive (5E-06) significance thresholds, respectively. Genes were annotated at suggestive significance thresholds. Subtitles in QQ plots depict genomic inflation (λ). Red dashed slope represents reference line in QQ plots.

**S8 Figure:** Genetic Correlations among skinfold thickness using Bivariate-GREML implemented through GCTA. All SNP heritability estimates are extracted from the output of genetic correlations. There is a slight difference in SNP-heritability for the same trait when paired with different traits is due to different number of missing samples in each trait and fitting of trait1-trait2 covariance matrix in the linear mixed model.

### Supplementary Tables

**S1 Table:** Sex-stratified phenotype distribution of age, BMI, and skinfold thickness across all cohorts: a) American Samoa (1990); b) Samoa (1991); c) American Samoa (2002); d) Samoa (2003); e) Samoa (2010). While mean of age and BMI was compared, median was compared for skinfold measurements with censored data.

**S2 Table:** Summary of independently associated loci in meta-analysis of abdominal skinfold thickness identified by GCTA-COJO stepwise selection at p < 5×10⁻⁶. Table is split into multiple sub-tables - a) GWAS Summary; b) Conditional and Joint analysis; c) Annotation of lead SNPs with Variant Effect Predictor (VEP); d) Bayesian fine mapping with number of SNPs in 95% credible set and top SNP in each credible set with annotation. Frequency and effect correspond to RefA (effect allele). COJO analysis shows estimated frequency, sample size, effect, standard error, p value and correlation of an independent SNP to the next one. Bayesian fine-mapping shows number of SNPs in 95% credible set (cs), number of SNPs with posterior inclusion probability (PIP) > 0.9, 0.5, and 0.1, top hit with corresponding PIP.

**S3 Table:** Summary of independently associated loci in meta-analysis of forearm skinfold thickness identified by GCTA-COJO stepwise selection at p < 5×10⁻⁶. Table is split into multiple sub-tables-a) GWAS Summary; b) Conditional and Joint analysis; c) Annotation of lead SNPs with Variant Effect Predictor (VEP); d) Bayesian fine mapping with number of SNPs in 95% credible set and top SNP in each credible set with annotation. Frequency and effect correspond to RefA (effect allele). COJO analysis shows estimated frequency, sample size, effect, standard error, p value and correlation of an independent SNP to the next one. Bayesian fine-mapping shows number of SNPs in 95% credible set (cs), number of SNPs with posterior inclusion probability (PIP) > 0.9, 0.5, and 0.1, top hit with corresponding PIP.

**S4 Table:** Summary of independently associated loci in meta-analysis of subscapular skinfold thickness identified by GCTA-COJO stepwise selection at p < 5×10⁻⁶. Table is split into multiple sub-tables-a) GWAS Summary; b) Conditional and Joint analysis; c) Annotation of lead SNPs with Variant Effect Predictor (VEP); d) Bayesian fine mapping with number of SNPs in 95% credible set and top SNP in each credible set with annotation. Frequency and effect correspond to RefA (effect allele). COJO analysis shows estimated frequency, sample size, effect, standard error, p value and correlation of an independent SNP to the next one. Bayesian fine-mapping shows number of SNPs in 95% credible set (cs), number of SNPs with posterior inclusion probability (PIP) > 0.9, 0.5, and 0.1, top hit with corresponding PIP.

**S5 Table:** Summary of independently associated loci in meta-analysis of suprailiac skinfold thickness identified by GCTA-COJO stepwise selection at p < 5×10⁻⁶. Table is split into multiple sub-tables-a) GWAS Summary; b) Conditional and Joint analysis; c) Annotation of lead SNPs with Variant Effect Predictor (VEP); d) Bayesian fine mapping with number of SNPs in 95% credible set and top SNP in each credible set with annotation. Frequency and effect correspond to RefA (effect allele). COJO analysis shows estimated frequency, sample size, effect, standard error, p value and correlation of an independent SNP to the next one. Bayesian fine-mapping shows number of SNPs in 95% credible set (cs), number of SNPs with posterior inclusion probability (PIP) > 0.9, 0.5, and 0.1, top hit with corresponding PIP.

**S6 Table:** Summary of independently associated loci in meta-analysis of triceps skinfold thickness identified by GCTA-COJO stepwise selection at p < 5×10⁻⁶. Table is split into multiple sub-tables - a) GWAS Summary; b) Conditional and Joint analysis; c) Annotation of lead SNPs with Variant Effect Predictor (VEP); d) Bayesian fine mapping with number of SNPs in 95% credible set and top SNP in each credible set with annotation. Frequency and effect correspond to RefA (effect allele). COJO analysis shows estimated frequency, sample size, effect, standard error, p value and correlation of an independent SNP to the next one. Bayesian fine-mapping shows number of SNPs in 95% credible set (cs), number of SNPs with posterior inclusion probability (PIP) > 0.9, 0.5, and 0.1, top hit with corresponding PIP.

**S7 Table:** Summary of independently associated loci in sex-stratified analyses of abdominal skinfold thickness identified by GCTA-COJO stepwise selection at p < 5×10⁻⁶. Table is split into multiple sub-tables-a) GWAS Summary; b) Conditional and Joint analysis; c) Annotation of lead SNPs with Variant Effect Predictor (VEP); d) Bayesian fine mapping with number of SNPs in 95% credible set and top SNP in each credible set with annotation. Frequency and effect correspond to RefA (effect allele). COJO analysis shows estimated frequency, sample size, effect, standard error, p value and correlation of an independent SNP to the next one. Bayesian fine-mapping shows number of SNPs in 95% credible set (cs), number of SNPs with posterior inclusion probability (PIP) > 0.9, 0.5, and 0.1, top hit with corresponding PIP.

**S8 Table:** Summary of independently associated loci in sex-stratified analyses of forearm skinfold thickness identified by GCTA-COJO stepwise selection at p < 5×10⁻⁶. Table is split into multiple sub-tables - a) GWAS Summary; b) Conditional and Joint analysis; c) Annotation of lead SNPs with Variant Effect Predictor (VEP); d) Bayesian fine mapping with number of SNPs in 95% credible set and top SNP in each credible set with annotation. Frequency and effect correspond to RefA (effect allele). COJO analysis shows estimated frequency, sample size, effect, standard error, p value and correlation of an independent SNP to the next one. Bayesian fine-mapping shows number of SNPs in 95% credible set (cs), number of SNPs with posterior inclusion probability (PIP) > 0.9, 0.5, and 0.1, top hit with corresponding PIP.

**S9 Table:** Summary of independently associated loci in sex-stratified analyses of subscapular skinfold thickness identified by GCTA-COJO stepwise selection at p < 5×10⁻⁶. Table is split into multiple sub-tables - a) GWAS Summary; b) Conditional and Joint analysis; c) Annotation of lead SNPs with Variant Effect Predictor (VEP); d) Bayesian fine mapping with number of SNPs in 95% credible set and top SNP in each credible set with annotation. Frequency and effect correspond to RefA (effect allele). COJO analysis shows estimated frequency, sample size, effect, standard error, p value and correlation of an independent SNP to the next one. Bayesian fine-mapping shows number of SNPs in 95% credible set (cs), number of SNPs with posterior inclusion probability (PIP) > 0.9, 0.5, and 0.1, top hit with corresponding PIP.

**S10 Table:** Summary of independently associated loci in sex-stratified analyses of suprailiac skinfold thickness identified by GCTA-COJO stepwise selection at p < 5×10⁻⁶. Table is split into multiple sub-tables - a) GWAS Summary; b) Conditional and Joint analysis; c) Annotation of lead SNPs with Variant Effect Predictor (VEP); d) Bayesian fine mapping with number of SNPs in 95% credible set and top SNP in each credible set with annotation. Frequency and effect correspond to RefA (effect allele). COJO analysis shows estimated frequency, sample size, effect, standard error, p value and correlation of an independent SNP to the next one. Bayesian fine-mapping shows number of SNPs in 95% credible set (cs), number of SNPs with posterior inclusion probability (PIP) > 0.9, 0.5, and 0.1, top hit with corresponding PIP.

**S11 Table:** Summary of independently associated loci in sex-stratified analyses of triceps skinfold thickness identified by GCTA-COJO stepwise selection at p < 5×10⁻⁶. Table is split into multiple sub-tables - a) GWAS Summary; b) Conditional and Joint analysis; c) Annotation of lead SNPs with Variant Effect Predictor (VEP); d) Bayesian fine mapping with number of SNPs in 95% credible set and top SNP in each credible set with annotation. Frequency and effect correspond to RefA (effect allele). COJO analysis shows estimated frequency, sample size, effect, standard error, p value and correlation of an independent SNP to the next one. Bayesian fine-mapping shows number of SNPs in 95% credible set (cs), number of SNPs with posterior inclusion probability (PIP) > 0.9, 0.5, and 0.1, top hit with corresponding PIP.

**S12 Table:** Purity and LD-block structure of the 95% credible sets of conditionally independent signals in the meta-analysis and sex-stratified analyses. For each conditionally independent signal, the 95% credible set from PAINTOR fine-mapping is described by its span, size (number of SNPs in the credible set) and purity (min |r| ≥ 0.5), and by how its posterior probability is distributed across LD blocks and across variants correlated with the top SNP. All LD values are in-sample correlations (|r|) from the LD matrix used for fine-mapping.

**S13 Table:** Query of cis-eQTL within ±100 bp around each GWAS lead variant. Colocalization of eQTLs are ranked by gene-level regional colocalization probability (GRCP).

**S14 Table:** Heritability and pair-wise Genetic correlation of skinfold thicknesses within and between males and females using bivariate-GREML. Abdominal skinfold, forearm skinfold, subscapular skinfold, suprailiac skinfold, and triceps skinfold thickness are presented as ABD, FOR, SUB, SUP, and TRI, respectively.

