## Supplementary Figures and Tables for "Concordant and sex-specific genetic associations with skinfold thickness among adult Samoans"

#### Short Title: Genetic architecture of skinfold thickness among adult Samoans


Amit K. Srivastava[1], Chen’ao Qian[1,2], Lauren M. Spor[1], Toni-Ann J. Yapp[1], Mohanraj Krishnan[1,3], Shuwei Liu[1], Samantha L. Manna[1,4], Lacey W. Heinsberg[1,5], Hong Cheng[6], Take Naseri[7,8], Muagututi‘a Sefuiva Reupena[9], Satupa‘itea Viali[10,11], John Tuitele[12], Ranjan Deka[6,] Nicola L. Hawley[11], Stephen T. McGarvey[8,13], Ryan L. Minster[1], Charleston W. K. Chiang[14,15], Jenna C. Carlson[1,2#]*, Daniel E. Weeks[1,2#]

**Affiliation:**

1. Department of Human Genetics, School of Public Health, University of Pittsburgh, Pittsburgh, PA, USA
2. Department of Biostatistics and Health Data Science, School of Public Health, University of Pittsburgh, Pittsburgh, PA, USA
3. Biobehavioral Health (BBH) Department, Pennsylvania State University, University Park State College, Pennsylvania, USA
4. Department of Oral and Craniofacial Sciences, School of Dental Medicine, University of Pittsburgh, Pittsburgh, PA, USA
5. Department of Health Promotion and Development, School of Nursing, University of Pittsburgh, Pittsburgh, PA, USA
6. Department of Environmental and Public Health Sciences, College of Medicine, University of Cincinnati, Cincinnati, OH, USA
7. Naseri & Associates Public Health Consultancy Firm & Family Health Clinic, Apia, Samoa
8. Department of Epidemiology and Center for Global Public Health, Brown University School of Public Health, Providence, RI, USA
9. Lutia i Puava ‘ae Mapu i Fagalele, Apia, Samoa
10. Oceania University of Medicine, Apia, Samoa
11. Department of Chronic Disease Epidemiology, Yale School of Public Health, New Haven, CT, USA
12. Department of Public Health, LBJ Tropical Medical Center, Faga‘alu, AS, USA
13. Department of Anthropology, Brown University, Providence, RI, USA
14. Center for Genetic Epidemiology, Department of Population and Public Health Sciences, University of Southern California, Los Angeles, California, USA
15. Department of Quantitative and Computational Biology, University of Southern California, Los Angeles, California, USA

### These authors jointly supervised this work

* Corresponding Author (jnc35@pitt.edu)

### S1 Figure: Sex-stratified distribution of skinfold thicknesses in different cohorts

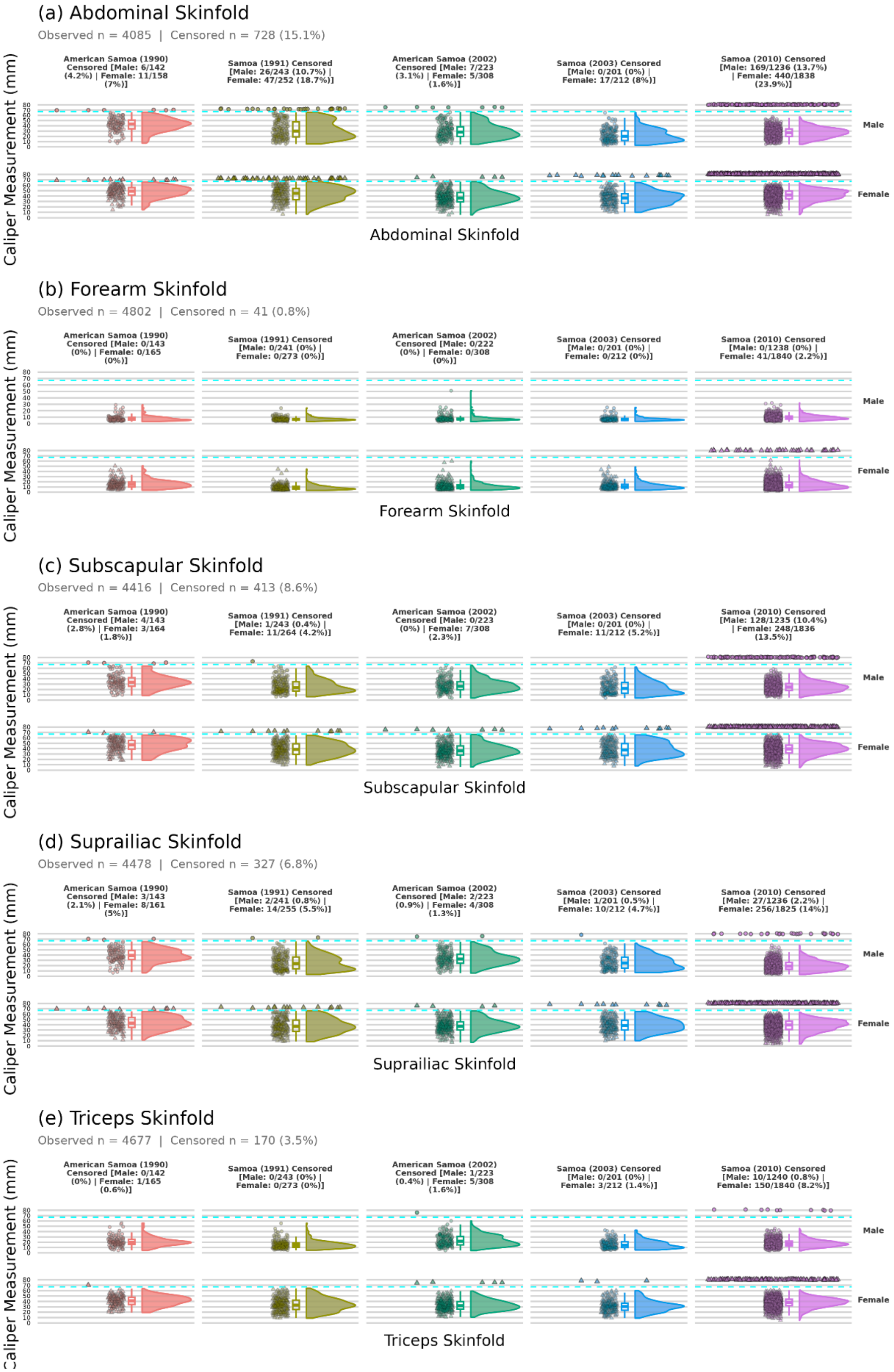

### S2 Figure: Phenotypic correlation among skinfold, anthropometric, and biochemical measurements

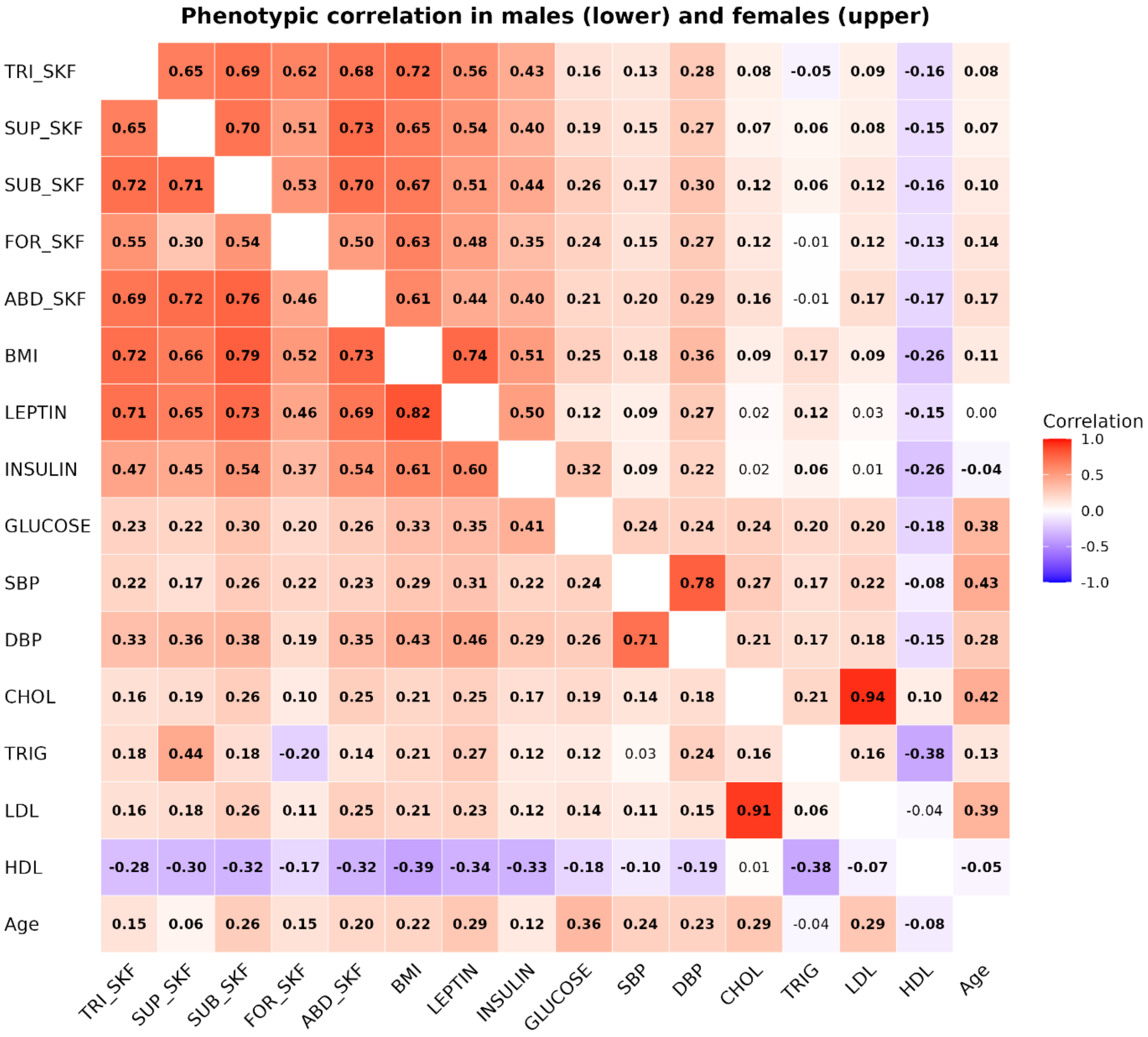

### S3 Figure: GWAS of abdominal skinfold thickness

#### a) Meta-analysis of male and female GWAS

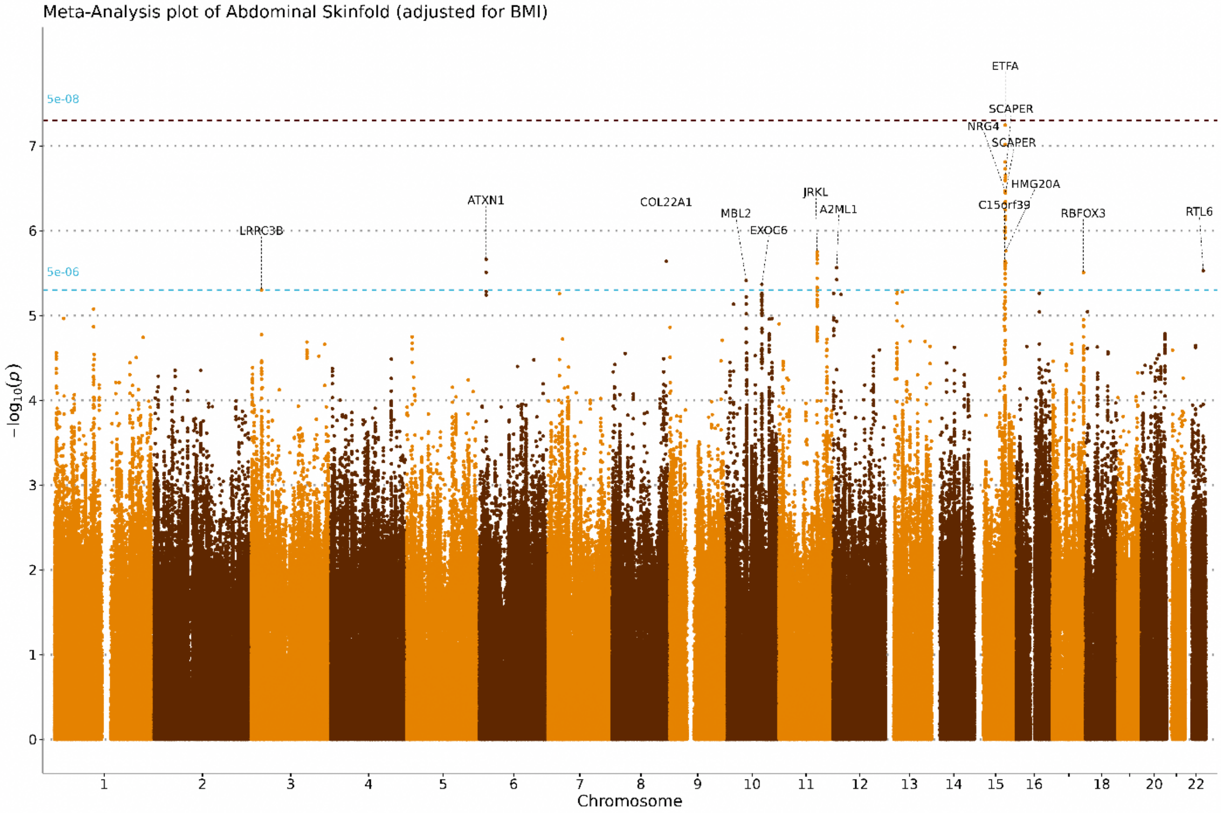



#### b) Sex-stratified GWAS in males and females

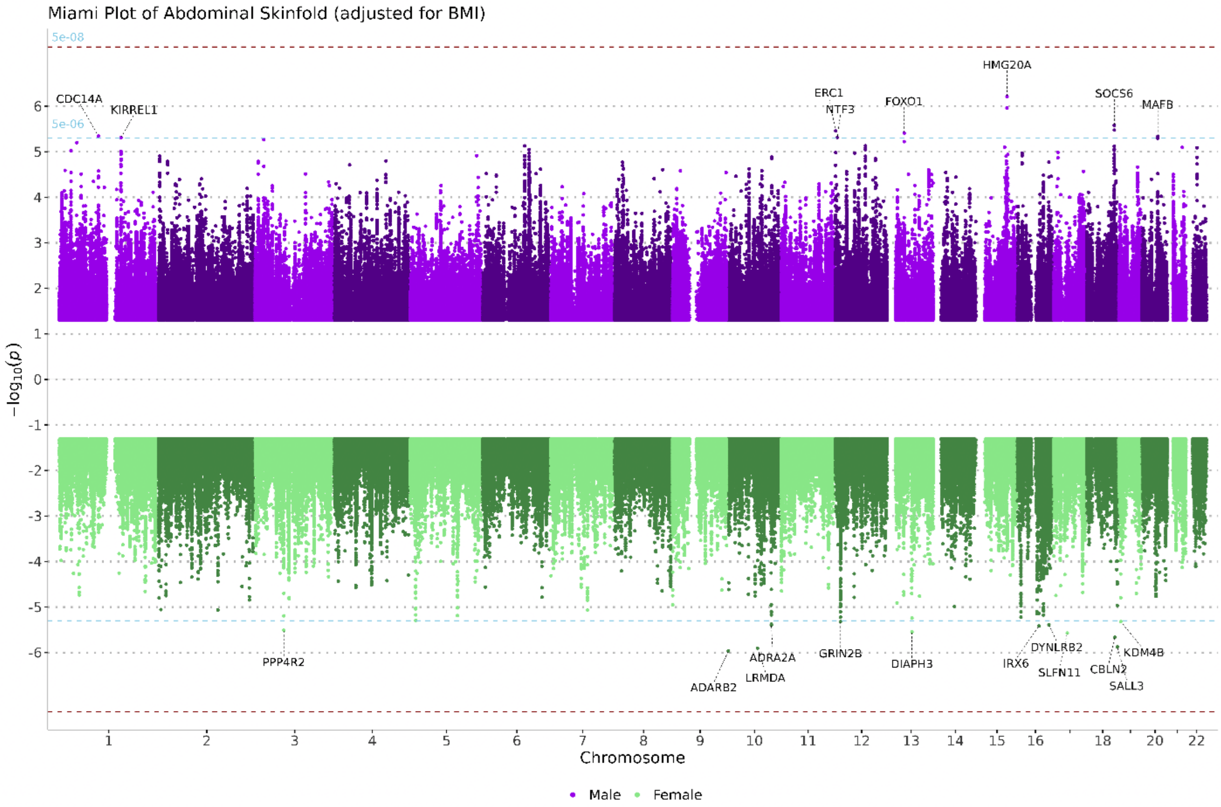

#### c) QQ plot of observed and expected p values in meta-analysis

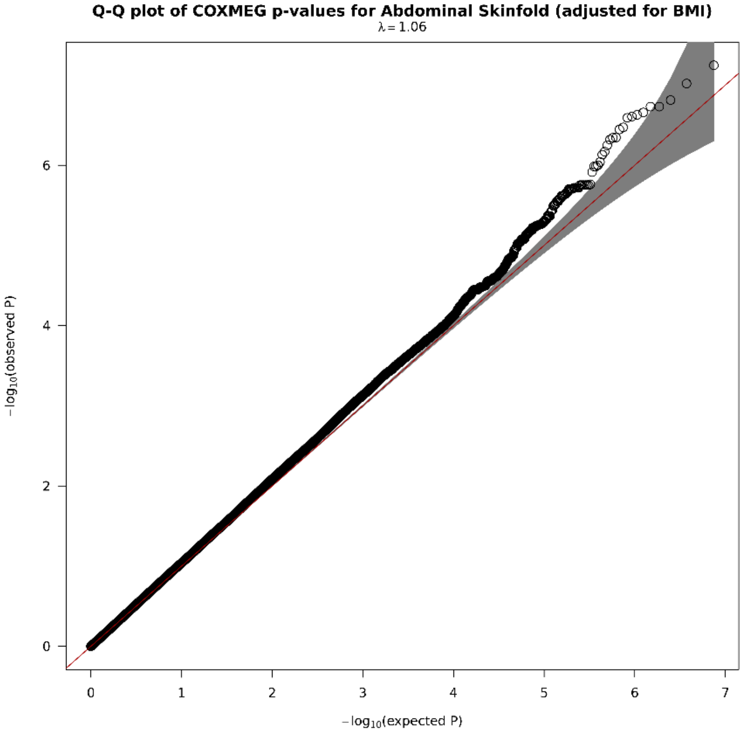



#### d) QQ plot of observed and expected p values in male-stratified GWAS

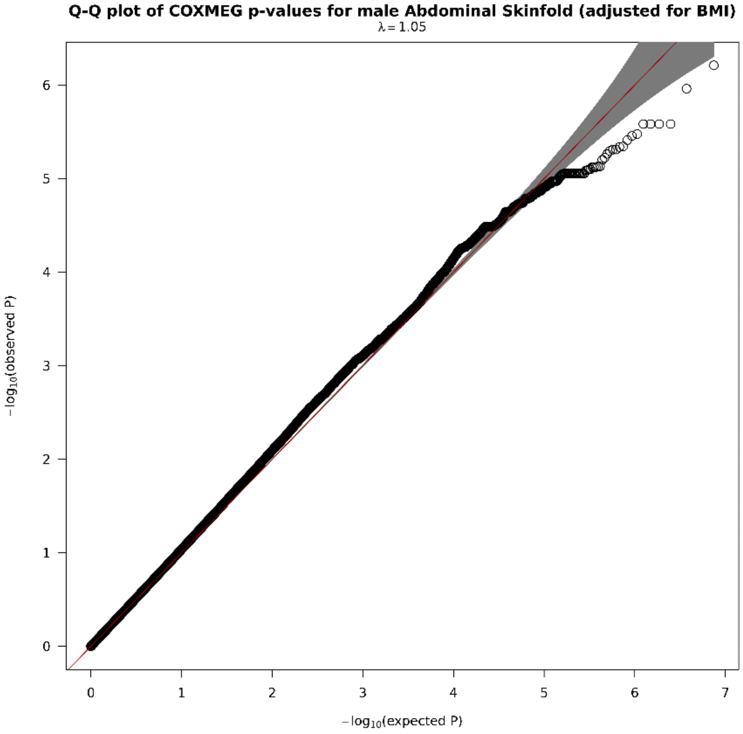

#### e) QQ plot of observed and expected p values in female-stratified GWAS

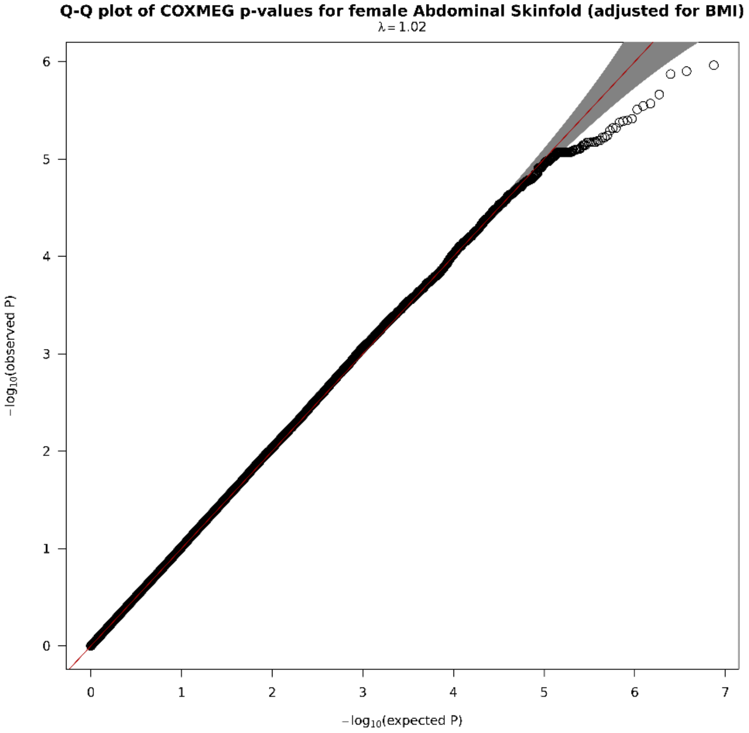

### S4 Figure: QQ Plots of meta-analysis and sex-stratified GWAS of forearm skinfold thickness

#### a) QQ plot of observed and expected p values in meta-analysis

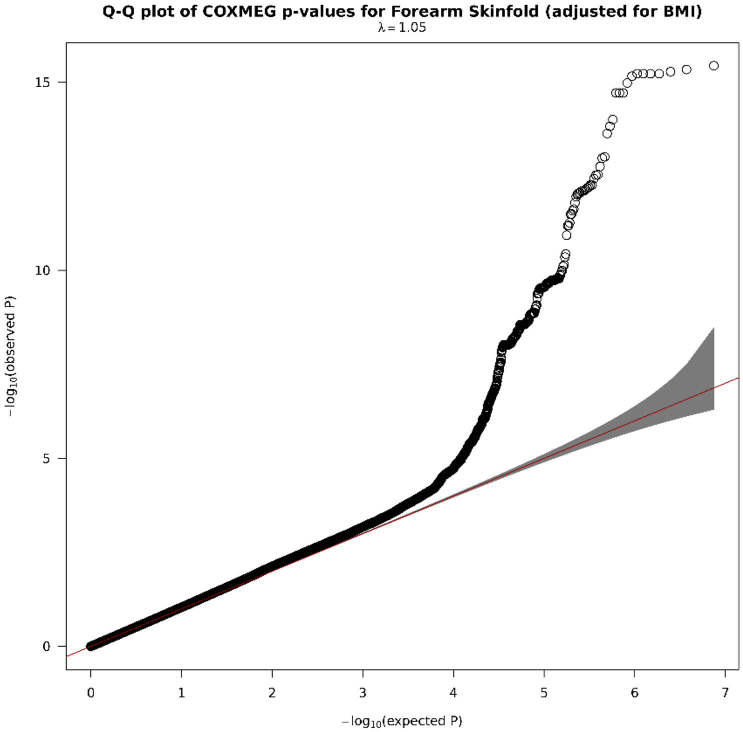


#### b) QQ plot of observed and expected p values in male-stratified GWAS

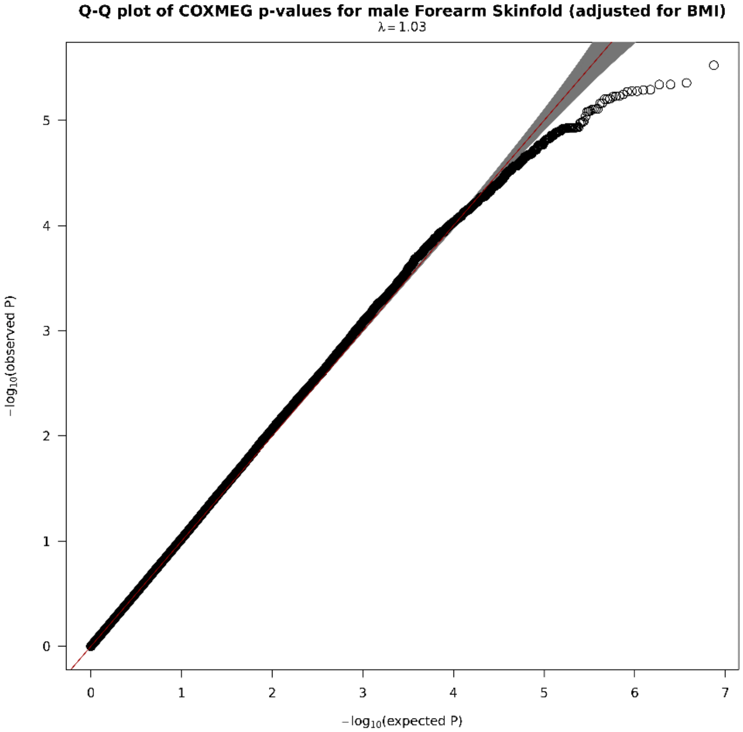

#### c) QQ plot of observed and expected p values in female-stratified GWAS

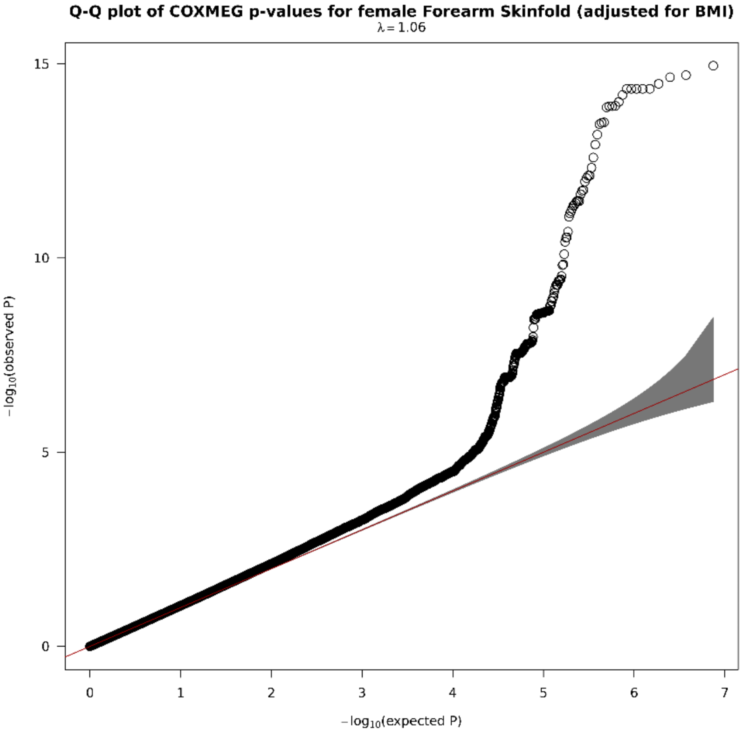

### S5 Figure: GWAS of subscapular skinfold thickness

#### a) Meta-analysis of male and female GWAS

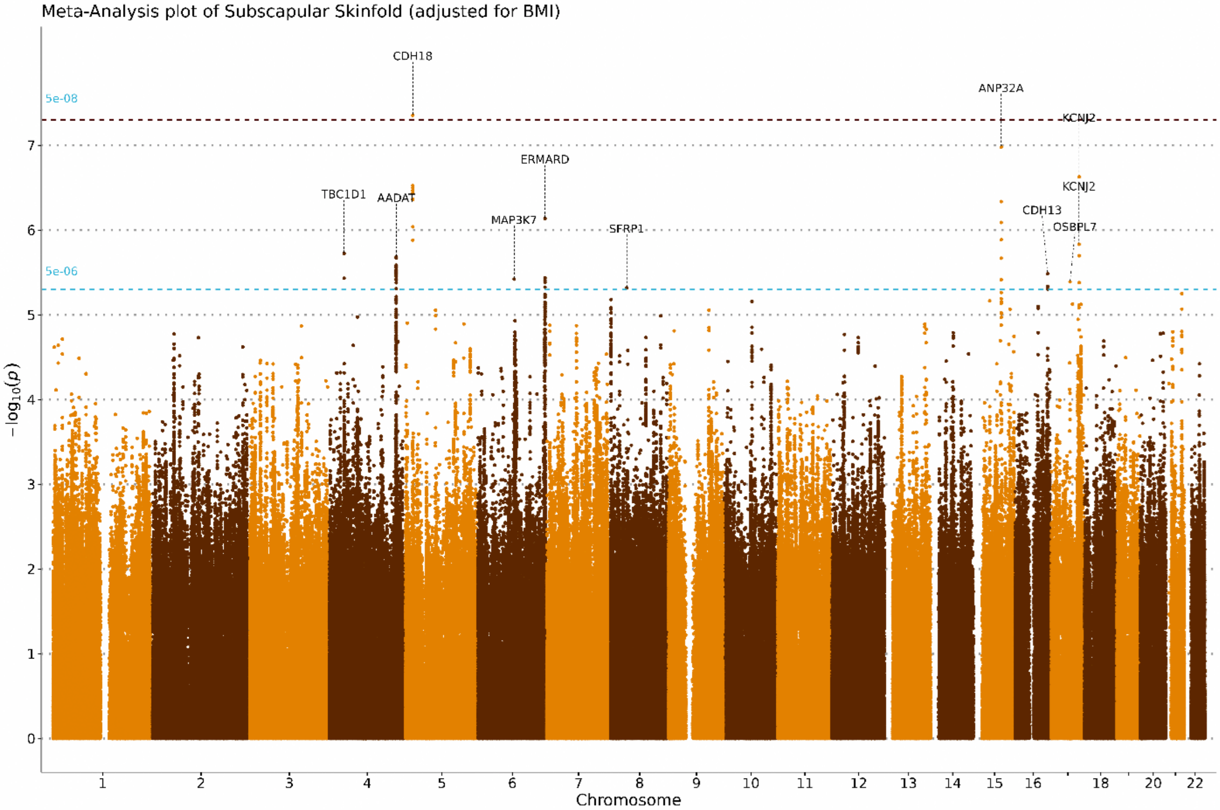


#### b) Sex-stratified GWAS in males and females

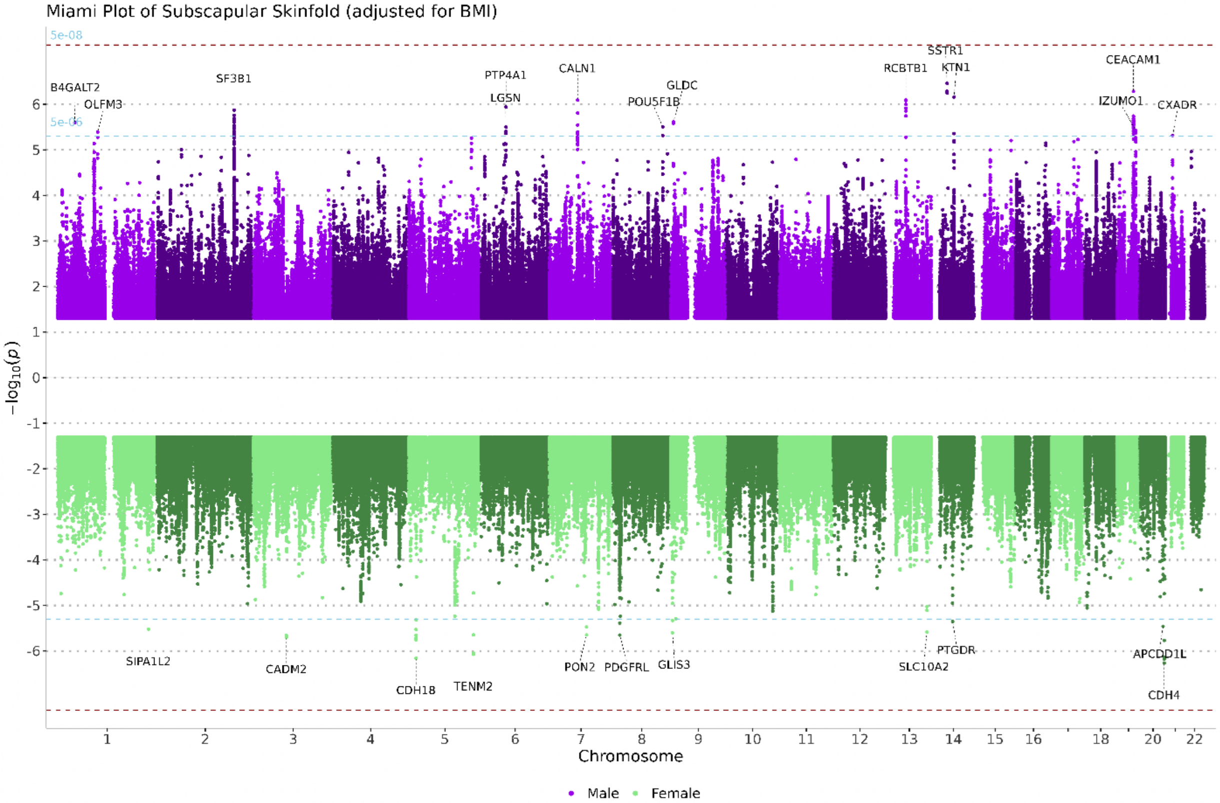

#### c) QQ plot of observed and expected p values in meta-analysis

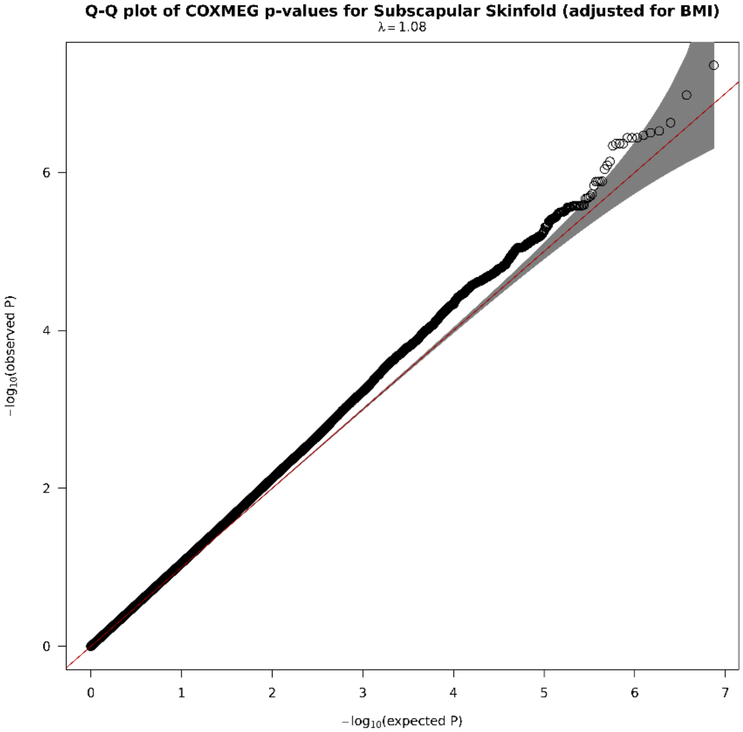


#### d) QQ plot of observed and expected p values in male-stratified GWAS

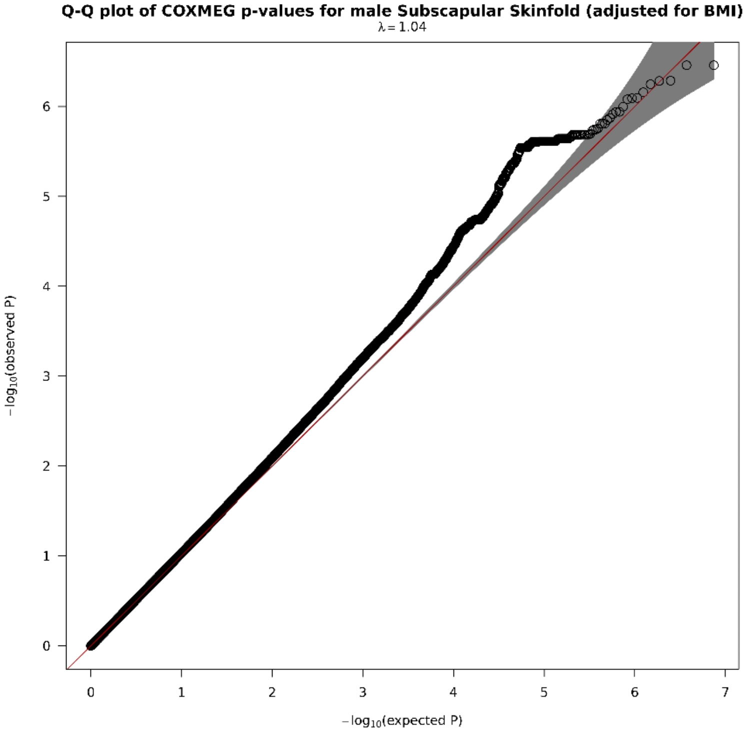

#### e) QQ plot of observed and expected p values in female-stratified GWAS

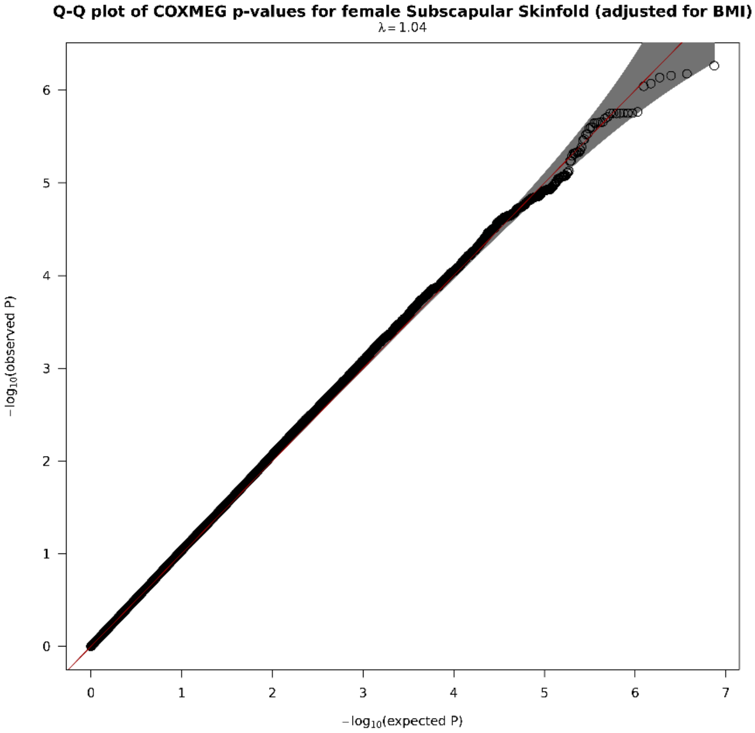

### S6 Figure: GWAS of suprailiac skinfold thickness

#### a) Meta-analysis of male and female GWAS

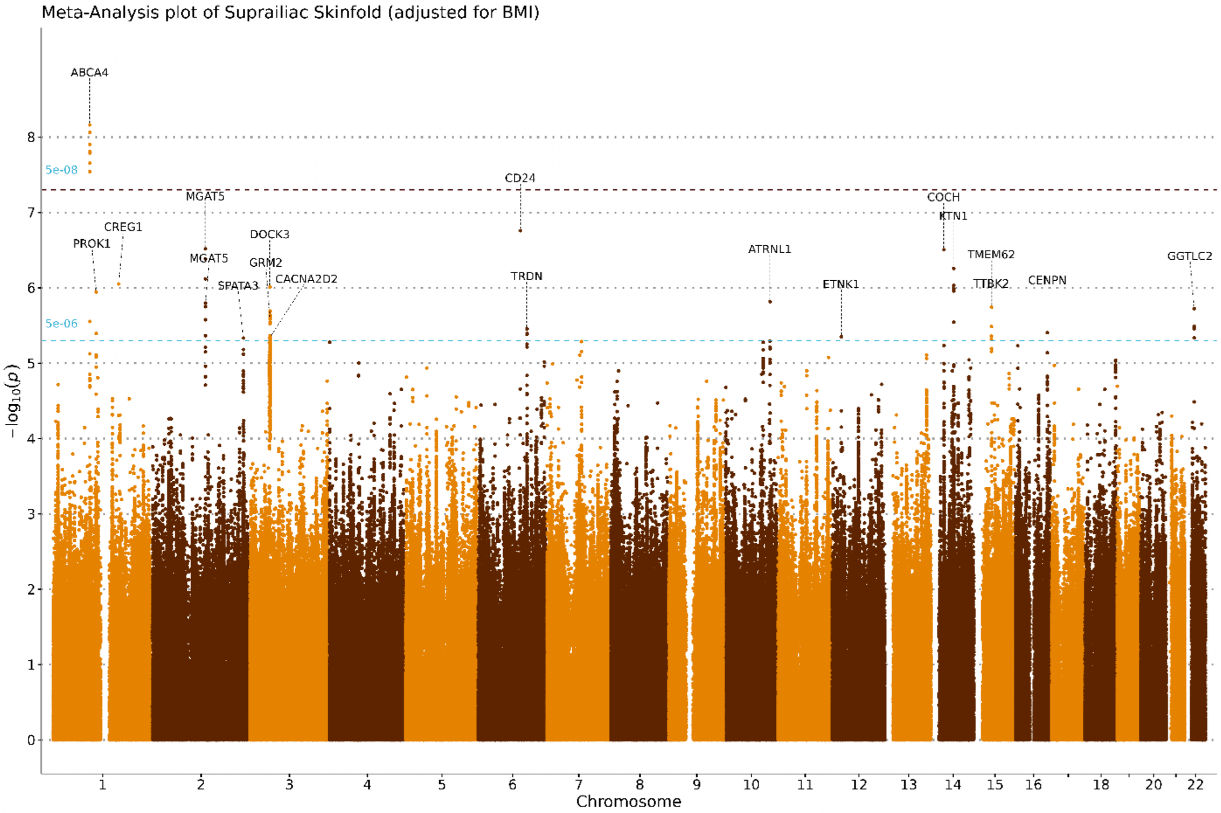


#### b) Sex-stratified GWAS in males and females

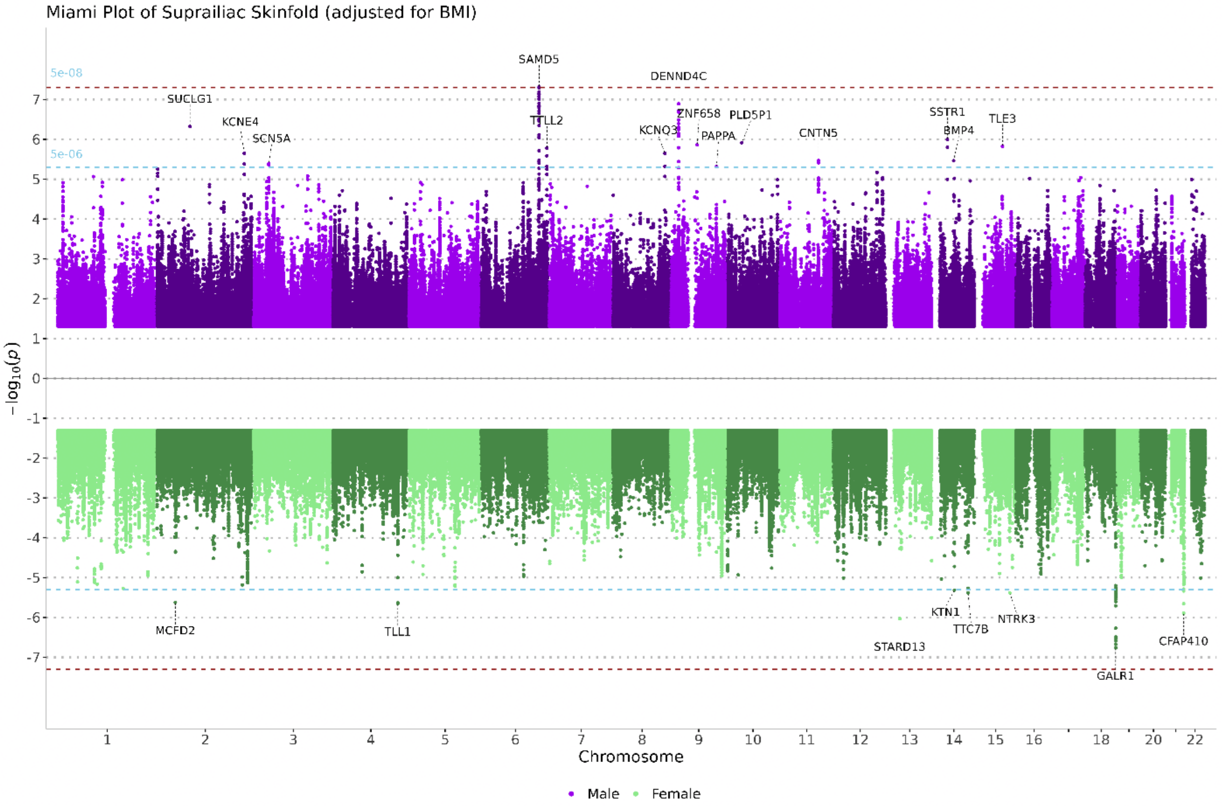

#### c) QQ plot of observed and expected p values in meta-analysis

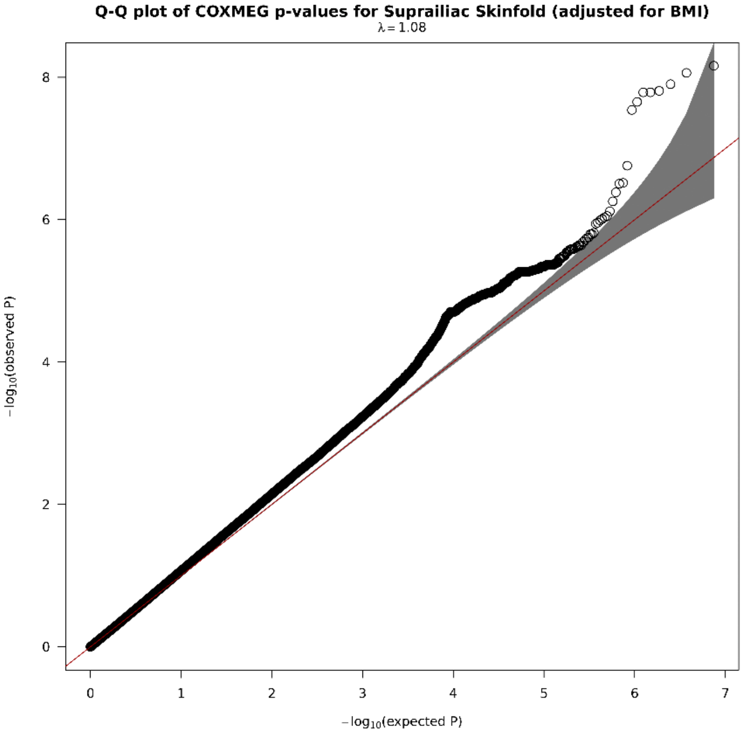


#### d) QQ plot of observed and expected p values in male-stratified GWAS

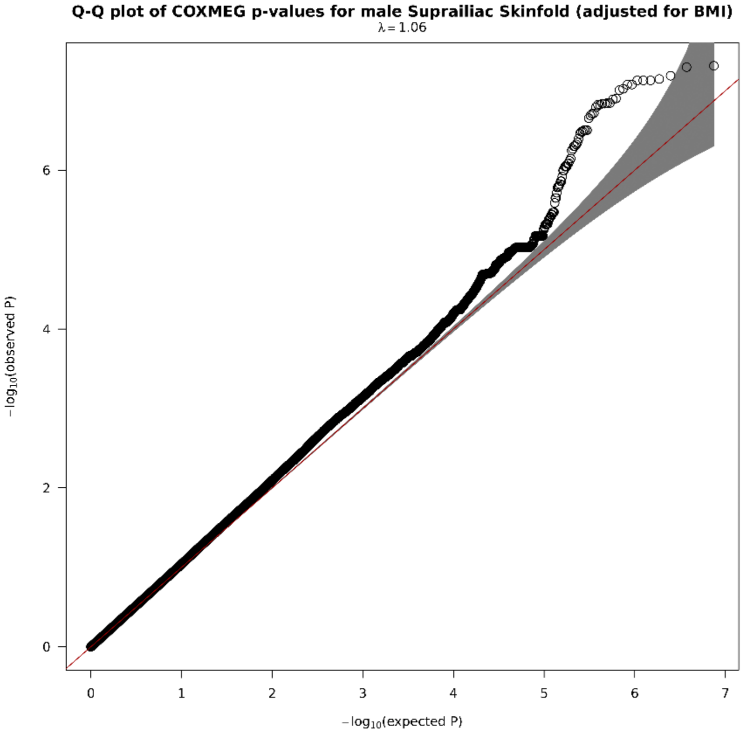

#### e) QQ plot of observed and expected p values in female-stratified GWAS

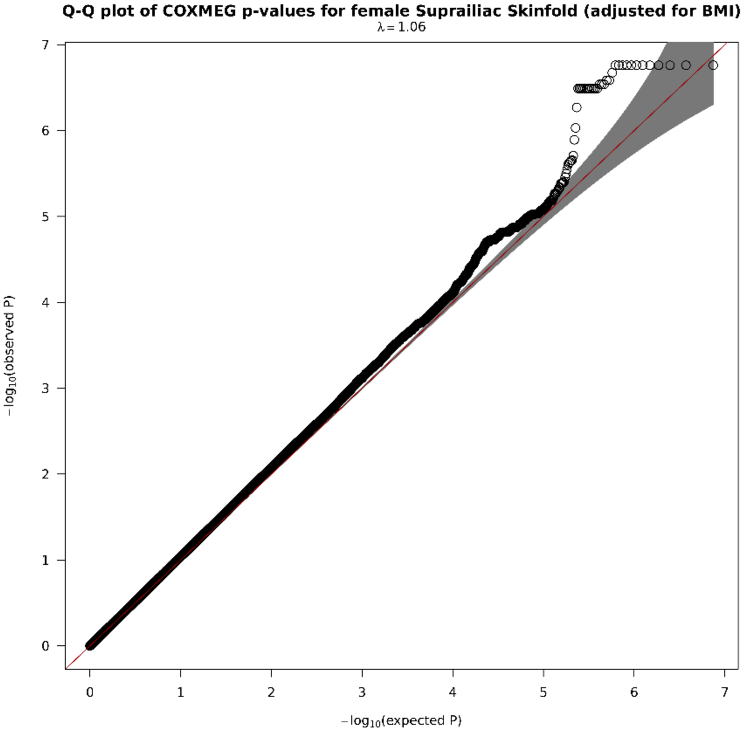

### S7 Figure: GWAS of triceps skinfold thickness

#### a) Meta-analysis of male and female GWAS

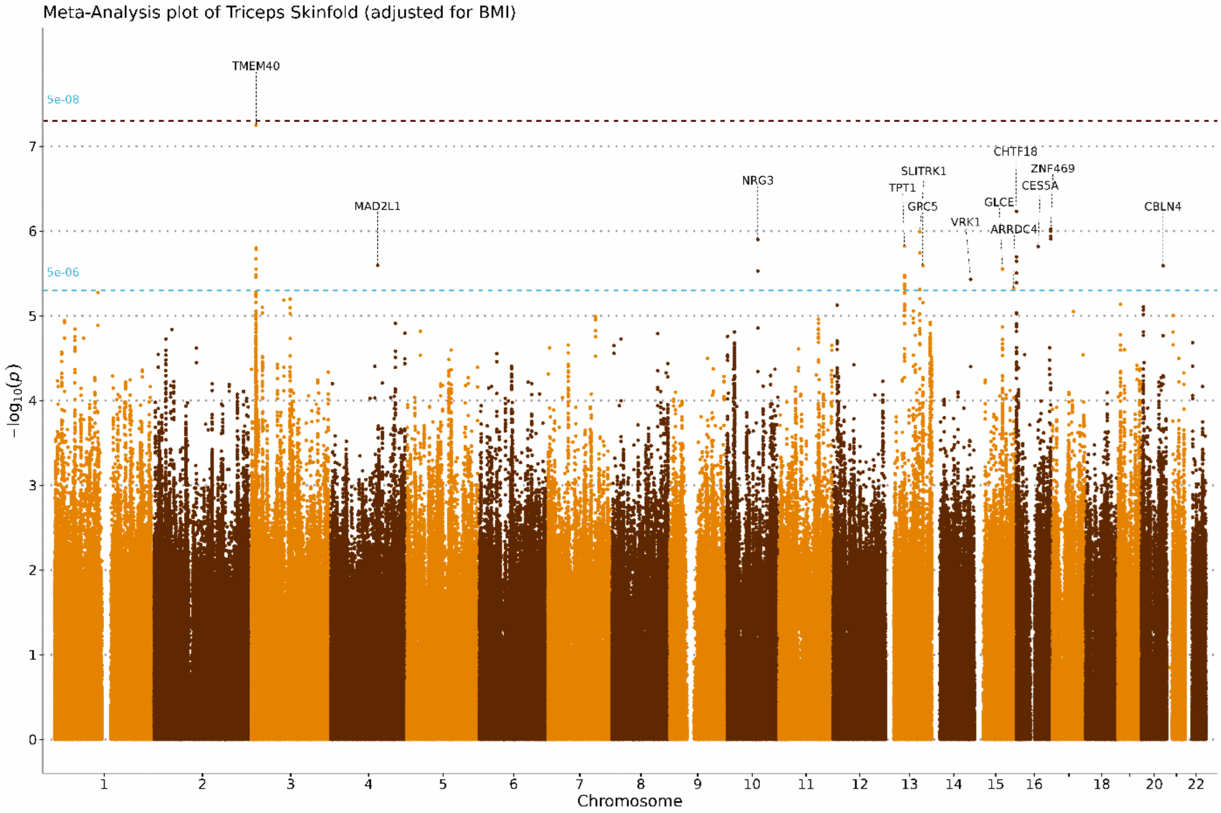


#### b) Sex-stratified GWAS in males and females

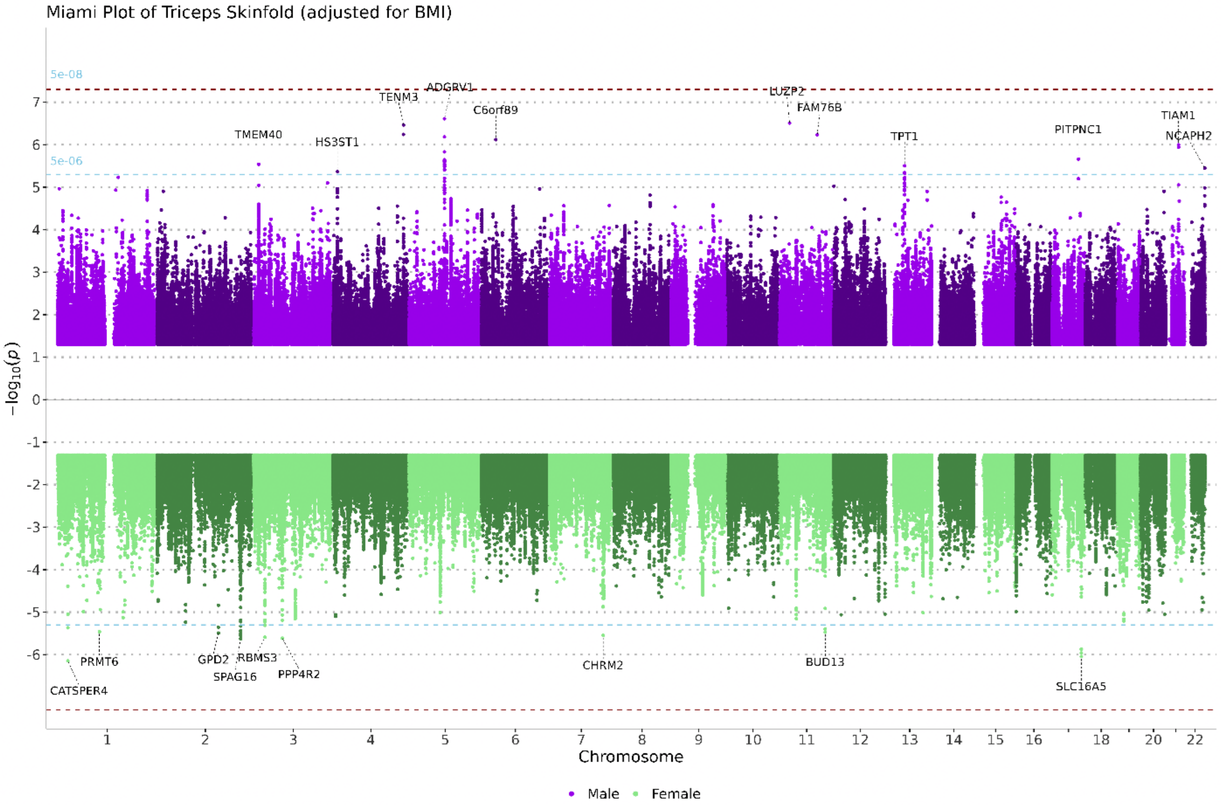

#### c) QQ plot of observed and expected p values in meta-analysis

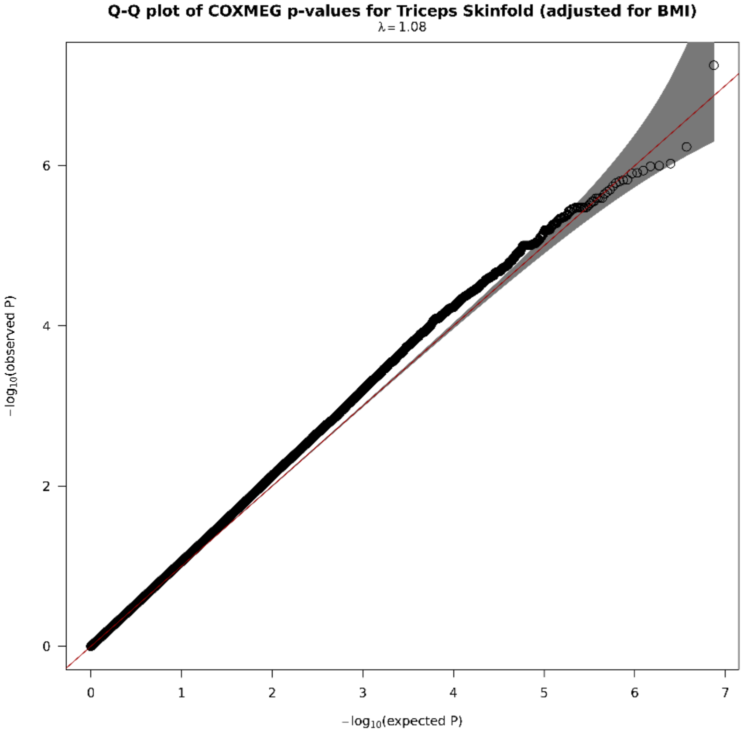


#### d) QQ plot of observed and expected p values in male-stratified GWAS

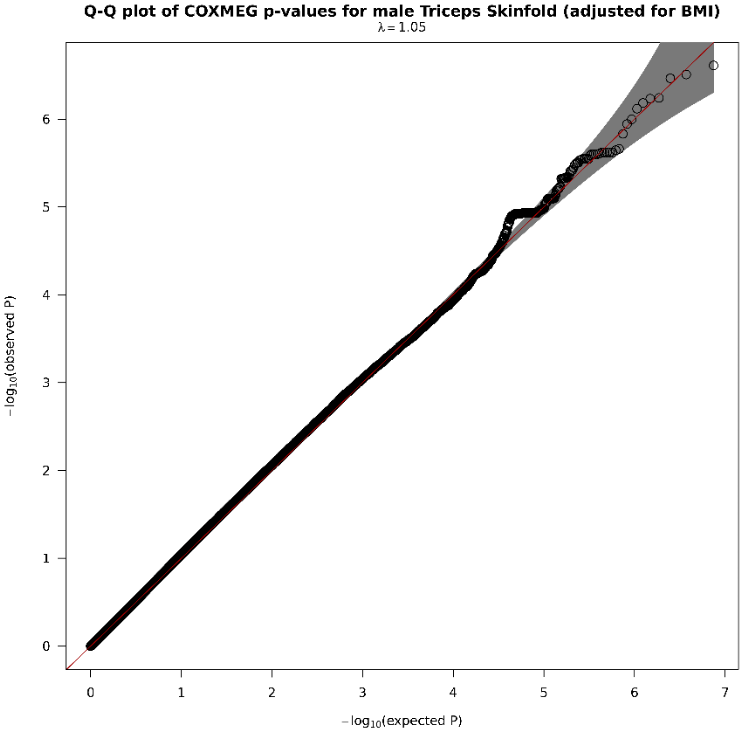

#### e) QQ plot of observed and expected p values in female-stratified GWAS

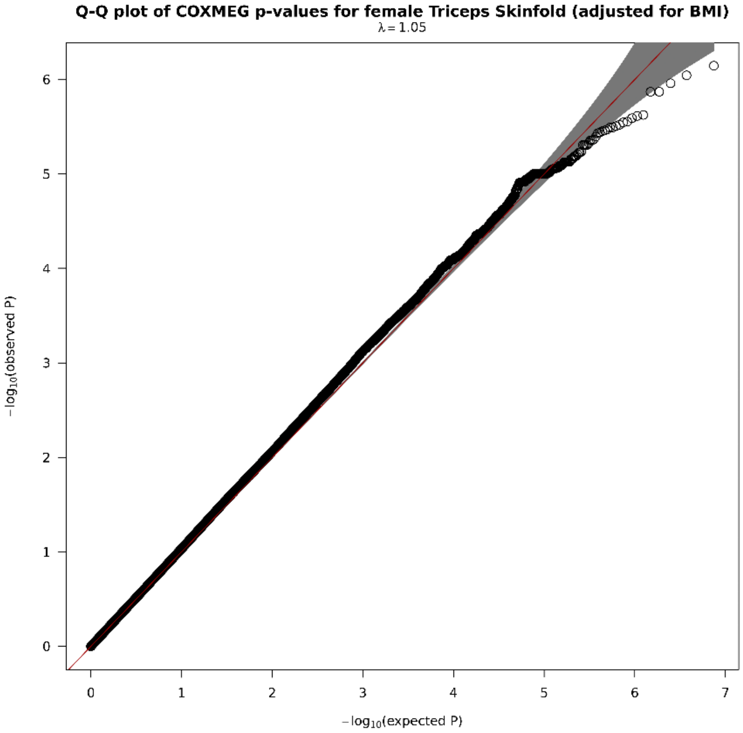

### S8 Figure: Genetic correlations among skinfold thickness

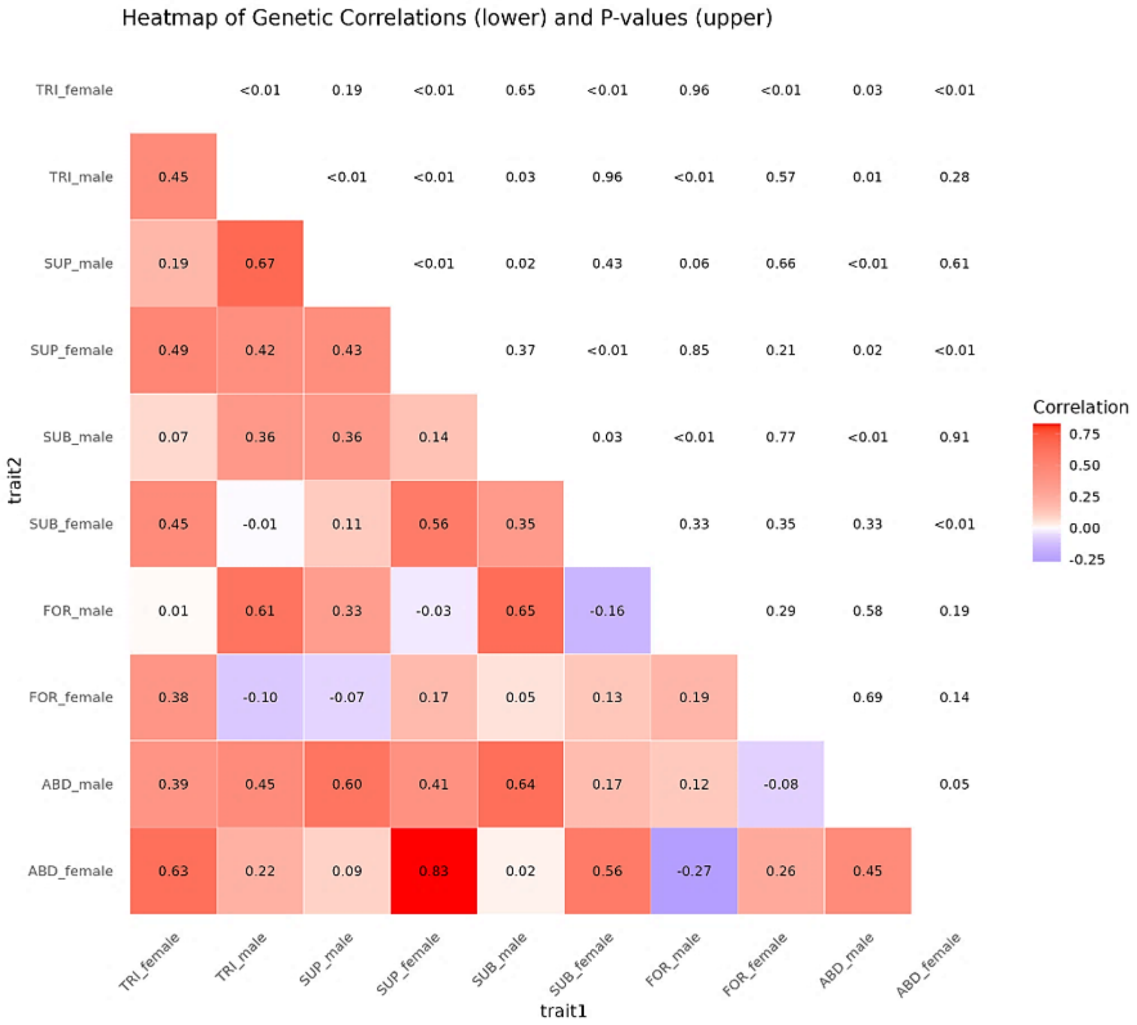

### S1 Table: Descriptive statistics of age, BMI and skinfold thicknesses within cohort

#### a) American Samoa (1990)

| | | **AMERICAN SAMOA (1990)** | | | |
|---|---|---|---|---|---|
| **Trait** | **Descriptive Statistics** | **Overall** N = 308 | **Male** N = 143 | **Female** N = 165 | **p-value**[1] |
| **Age (years)** | N (non-missing) | 308 | 143 | 165 | |
| | Missing | 0 | 0 | 0 | |
| | Min | 25.0 | 25.0 | 25.0 | |
| | Mean (SD) | 39 (10) | 40 (10) | 38 (10) | 0.079 |
| | Max | 84.0 | 84.0 | 76.0 | |
| **BMI (kg/$m^2$)** | N (non-missing) | 308 | 143 | 165 | |
| | Missing | 0 | 0 | 0 | |
| | Min | 21.8 | 21.8 | 23.6 | |
| | Mean (SD) | 35 (6) | 34 (6) | 36 (7) | 5.54e-03 |
| | Max | 69.0 | 52.3 | 69.0 | |
| **Abdominal Skinfold (mm)** | N (observed) | 283 | 136 | 147 | |
| | Censored (%) | 17 (5.5%) | 6 (4.2%) | 11 (6.7%) | |
| | Missing[2] | 8 | 1 | 7 | |
| | Min | 7 | 7 | 15 | |
| | Median (Q1, Q3) | 46.5 (38, 55.5) | 43.5 (34.6, 52) | 50.5 (42.3, 56.9) | 4.06e-05 |
| **Forearm Skinfold (mm)** | N (observed) | 308 | 143 | 165 | |
| | Censored (%) | 0 (0%) | 0 (0%) | 0 (0%) | |
| | Missing[2] | 0 | 0 | 0 | |
| | Min | 3 | 3 | 4 | |
| | Median (Q1, Q3) | 10 (6.4, 16) | 6.5 (5.4, 9.5) | 15 (10, 19.5) | 5.39e-26 |
| **Subscapular Skinfold (mm)** | N (observed) | 300 | 139 | 161 | |
| | Censored (%) | 7 (2.3%) | 4 (2.8%) | 3 (1.8%) | |
| | Missing[2] | 1 | 0 | 1 | |
| | Min | 8.8 | 8.8 | 18.5 | |
| | Median (Q1, Q3) | 41.5 (31.8, 53.5) | 33.5 (26.8, 42.2) | 47.9 (39, 56.5) | 7.08e-13 |
| **Suprailiac Skinfold (mm)** | N (observed) | 293 | 140 | 153 | |
| | Censored (%) | 11 (3.6%) | 3 (2.1%) | 8 (4.8%) | |
| | Missing[2] | 4 | 0 | 4 | |
| | Min | 6.5 | 6.5 | 11.5 | |
| | Median (Q1, Q3) | 41.8 (33, 52) | 39.5 (32.2, 49) | 44 (35.5, 55.5) | 2.54e-03 |
| **Triceps Skinfold (mm)** | N (observed) | 306 | 142 | 164 | |
| | Censored (%) | 1 (0.3%) | 0 (0%) | 1 (0.6%) | |
| | Missing[2] | 1 | 1 | 0 | |
| | Min | 4.8 | 4.8 | 19.5 | |
| | Median (Q1, Q3) | 31 (20.5, 43.1) | 20 (15.8, 25.4) | 41 (34.5, 47.8) | 1.55e-38 |

[1]t-test for Age and BMI and Wilcoxon rank sum test for skinfold thickness. [2]Missing percentage is shown out of overall male or female samples.

#### b) Samoa (1991)

| | | **Samoa (1991)** | | | |
|---|---|---|---|---|---|
| **Trait** | **Descriptive Statistics** | **Overall**<br>N = 516 | **Male**<br>N = 243 | **Female**<br>N = 273 | **p-value**[1] |
| **Age (years)** | N (non-missing) | 516 | 243 | 273 | |
| | Missing | 0 | 0 | 0 | |
| | Min | 25.0 | 25.0 | 25.0 | |
| | Mean (SD) | 39 (9) | 38 (9) | 39 (9) | 0.572 |
| | Max | 65.0 | 58.0 | 65.0 | |
| **BMI ($kg/m^2$)** | N (non-missing) | 516 | 243 | 273 | |
| | Missing | 0 | 0 | 0 | |
| | Min | 17.9 | 19.9 | 17.9 | |
| | Mean (SD) | 30.0 (5.1) | 28.8 (4.7) | 31.0 (5.3) | 9.26e-08 |
| | Max | 46.8 | 46.8 | 46.6 | |
| **Abdominal Skinfold (mm)** | N (observed) | 422 | 217 | 205 | |
| | Censored (%) | 73 (14.1%) | 26 (10.7%) | 47 (17.2%) | |
| | Missing[2] | 21 | 0 | 21 | |
| | Min | 5.4 | 5.4 | 6.7 | |
| | Median (Q1, Q3) | 43 (27, 58) | 33 (19.9, 53.6) | 48.8 (35.8, 61.6) | 5.72e-12 |
| **Forearm Skinfold (mm)** | N (observed) | 514 | 241 | 273 | |
| | Censored (%) | 0 (0%) | 0 (0%) | 0 (0%) | |
| | Missing[2] | 2 | 2 | 0 | |
| | Min | 3 | 3 | 3.5 | |
| | Median (Q1, Q3) | 7 (5.5, 9.5) | 6.5 (5.2, 7.8) | 7.8 (5.8, 11.2) | 7.56e-08 |
| **Subscapular Skinfold (mm)** | N (observed) | 495 | 242 | 253 | |
| | Censored (%) | 12 (2.3%) | 1 (0.4%) | 11 (4%) | |
| | Missing[2] | 9 | 0 | 9 | |
| | Min | 6.5 | 6.5 | 9.8 | |
| | Median (Q1, Q3) | 32.5 (21.2, 43.5) | 23.8 (17, 34.5) | 39.5 (30, 50) | 2.14e-24 |
| **Suprailiac Skinfold (mm)** | N (observed) | 480 | 239 | 241 | |
| | Censored (%) | 16 (3.1%) | 2 (0.8%) | 14 (5.1%) | |
| | Missing[2] | 20 | 2 | 18 | |
| | Min | 3.5 | 3.5 | 8.5 | |
| | Median (Q1, Q3) | 31.8 (20, 43.5) | 24.5 (14, 37) | 38.5 (28.5, 50.4) | 1.34e-18 |
| **Triceps Skinfold (mm)** | N (observed) | 516 | 243 | 273 | |
| | Censored (%) | 0 (0%) | 0 (0%) | 0 (0%) | |
| | Missing[22] | 0 | 0 | 0 | |
| | Min | 5 | 5 | 9 | |
| | Median (Q1, Q3) | 21.4 (14, 35) | 14.2 (10.5, 18.8) | 33 (25, 42.2) | 4.87e-56 |

[1]t-test for Age and BMI and Wilcoxon rank sum test for skinfold thickness. [2]Missing percentage is shown out of overall male or female samples.

#### c) American Samoa (2002)

| | | American Samoa (2002) | | | |
|---|---|---|---|---|---|
| **Trait** | **Descriptive Statistics** | **Overall**<br>N = 531 | **Male**<br>N = 223 | **Female**<br>N = 308 | **p-value**[1] |
| **Age (years)** | N (non-missing) | 531 | 223 | 308 | |
| | Missing | 0 | 0 | 0 | |
| | Min | 18.0 | 18.1 | 18.0 | |
| | Mean (SD) | 43 (16) | 43 (16) | 43 (16) | 0.936 |
| | Max | 88.0 | 88.0 | 83.4 | |
| **BMI ($kg/m^2$)** | N (non-missing) | 531 | 223 | 308 | |
| | Missing | 0 | 0 | 0 | |
| | Min | 18.2 | 19.3 | 18.2 | |
| | Mean (SD) | 35 (8) | 33 (7) | 36 (8) | 6.27e-06 |
| | Max | 76.4 | 76.4 | 69.0 | |
| **Abdominal Skinfold (mm)** | N (observed) | 519 | 216 | 303 | |
| | Censored (%) | 12 (2.3%) | 7 (3.1%) | 5 (1.6%) | |
| | Missing[2] | 0 | 0 | 0 | |
| | Min | 5 | 5 | 5.5 | |
| | Median (Q1, Q3) | 34.5 (24.8, 45) | 29 (19.5, 40.5) | 36.8 (29.5, 47) | 4.57e-10 |
| **Forearm Skinfold (mm)** | N (observed) | 530 | 222 | 308 | |
| | Censored (%) | 0 (0%) | 0 (0%) | 0 (0%) | |
| | Missing[2] | 1 | 1 | 0 | |
| | Min | 3 | 3 | 4 | |
| | Median (Q1, Q3) | 8 (6, 11.5) | 7 (6, 8.5) | 10 (7, 14) | 5.96e-17 |
| **Subscapular Skinfold (mm)** | N (observed) | 524 | 223 | 301 | |
| | Censored (%) | 7 (1.3%) | 0 (0%) | 7 (2.3%) | |
| | Missing[2] | 0 | 0 | 0 | |
| | Min | 4 | 4 | 6 | |
| | Median (Q1, Q3) | 32 (23.5, 41.5) | 26 (19.5, 34.5) | 36 (28, 45.5) | 1.04e-15 |
| **Suprailiac Skinfold (mm)** | N (observed) | 525 | 221 | 304 | |
| | Censored (%) | 6 (1.1%) | 2 (0.9%) | 4 (1.3%) | |
| | Missing[2] | 0 | 0 | 0 | |
| | Min | 6 | 6 | 7 | |
| | Median (Q1, Q3) | 36 (28, 45) | 33 (24.8, 42) | 37.2 (30.4, 45.5) | 5.34e-05 |
| **Triceps Skinfold (mm)** | N (observed) | 525 | 222 | 303 | |
| | Censored (%) | 6 (1.1%) | 1 (0.4%) | 5 (1.6%) | |
| | Missing[2] | 0 | 0 | 0 | |
| | Min | 4.5 | 4.5 | 11 | |
| | Median (Q1, Q3) | 29 (21, 36) | 22 (15, 31) | 32.2 (25.5, 40) | 1.02e-23 |

[1]t-test for Age and BMI and Wilcoxon rank sum test for skinfold thickness. [2]Missing percentage is shown out of overall male or female samples.

#### d) Samoa (2003)

| | | **Samoa (2003)** | | | |
|---|---|---|---|---|---|
| **Trait** | **Descriptive Statistics** | **Overall** N = 413 | **Male** N = 201 | **Female** N = 212 | **p-value**[1] |
| **Age (years)** | N (non-missing) | 413 | 201 | 212 | |
| | Missing | 0 | 0 | 0 | |
| | Min | 18.0 | 18.0 | 18.1 | |
| | Mean (SD) | 42 (17) | 40 (16) | 43 (17) | 0.069 |
| | Max | 82.8 | 81.3 | 82.8 | |
| **BMI ($kg/m^2$)** | N (non-missing) | 413 | 201 | 212 | |
| | Missing | 0 | 0 | 0 | |
| | Min | 19.7 | 19.8 | 19.7 | |
| | Mean (SD) | 31 (7) | 29 (5) | 33 (7) | 5.86e-11 |
| | Max | 62.3 | 45.2 | 62.3 | |
| **Abdominal Skinfold (mm)** | N (observed) | 396 | 201 | 195 | |
| | Censored (%) | 17 (4.1%) | 0 (0%) | 17 (8%) | |
| | Missing[2] | 0 | 0 | 0 | |
| | Min | 3 | 3 | 10 | |
| | Median (Q1, Q3) | 30 (18.5, 41) | 20 (12, 30.5) | 38.2 (28, 47.1) | 5.40e-29 |
| **Forearm Skinfold (mm)** | N (observed) | 413 | 201 | 212 | |
| | Censored (%) | 0 (0%) | 0 (0%) | 0 (0%) | |
| | Missing[2] | 0 | 0 | 0 | |
| | Min | 3.5 | 3.5 | 4 | |
| | Median (Q1, Q3) | 8 (6, 11.5) | 6 (5, 8) | 10.5 (8, 15) | 1.46e-28 |
| **Subscapular Skinfold (mm)** | N (observed) | 402 | 201 | 201 | |
| | Censored (%) | 11 (2.7%) | 0 (0%) | 11 (5.2%) | |
| | Missing[2] | 0 | 0 | 0 | |
| | Min | 4 | 4 | 8 | |
| | Median (Q1, Q3) | 30.5 (20.5, 43.5) | 22 (13, 33) | 39 (27.9, 52) | 2.24e-26 |
| **Suprailiac Skinfold (mm)** | N (observed) | 402 | 200 | 202 | |
| | Censored (%) | 11 (2.7%) | 1 (0.5%) | 10 (4.7%) | |
| | Missing[2] | 0 | 0 | 0 | |
| | Min | 7 | 7 | 10 | |
| | Median (Q1, Q3) | 33 (21.5, 45) | 25 (15.5, 36) | 39.2 (30.4, 50) | 1.78e-20 |
| **Triceps Skinfold (mm)** | N (observed) | 410 | 201 | 209 | |
| | Censored (%) | 3 (0.7%) | 0 (0%) | 3 (1.4%) | |
| | Missing[2] | 0 | 0 | 0 | |
| | Min | 5.5 | 5.5 | 9 | |
| | Median (Q1, Q3) | 21.5 (13.5, 32) | 14.5 (10, 21) | 30.8 (23.5, 37) | 1.27e-40 |

[1]t-test for Age and BMI and Wilcoxon rank sum test for skinfold thickness. [2]Missing percentage is shown out of overall male or female samples.

#### e) Samoa (2010)

| | | **Samoa (2010)** | | | |
| --- | --- | --- | --- | --- | --- |
| **Trait** | **Descriptive Statistics** | **Overall**<br>N = 3102 | **Male**<br>N = 1252 | **Female**<br>N = 1850 | **p-value**[1] |
| **Age (years)** | N (non-missing) | 3,101 | 1,251 | 1,850 | |
| | Missing | 1 | 1 | 0 | |
| | Min | 23.0 | 23.8 | 23.0 | |
| | Mean (SD) | 45 (11) | 45 (11) | 45 (11) | 0.059 |
| | Max | 70.1 | 70.1 | 65.0 | |
| **BMI ($kg/m^2$)** | N (non-missing) | 3,083 | 1,240 | 1,843 | |
| | Missing | 19 | 12 | 7 | |
| | Min | 16.7 | 18.6 | 16.7 | |
| | Mean (SD) | 33 (7) | 31 (6) | 35 (7) | 3.63e-53 |
| | Max | 67.0 | 62.2 | 67.0 | |
| **Abdominal Skinfold (mm)** | N (observed) | 2465 | 1067 | 1398 | |
| | Censored (%) | 609 (19.6%) | 169 (13.5%) | 440 (23.8%) | |
| | Missing[2] | 28 | 16 | 12 | |
| | Min | 5 | 5 | 6 | |
| | Median (Q1, Q3) | 40 (29, 52.5) | 29 (21, 38) | 46.5 (37.5, 58) | 2.03e-151 |
| **Forearm Skinfold (mm)** | N (observed) | 3037 | 1238 | 1799 | |
| | Censored (%) | 41 (1.3%) | 0 (0%) | 41 (2.2%) | |
| | Missing[2] | 24 | 14 | 10 | |
| | Min | 2 | 3 | 2 | |
| | Median (Q1, Q3) | 11 (8, 16) | 9 (7, 11.5) | 13.5 (9, 20) | 1.67e-93 |
| **Subscapular Skinfold (mm)** | N (observed) | 2695 | 1107 | 1588 | |
| | Censored (%) | 376 (12.1%) | 128 (10.2%) | 248 (13.4%) | |
| | Missing[2] | 31 | 17 | 14 | |
| | Min | 5 | 5 | 5 | |
| | Median (Q1, Q3) | 35.5 (25, 47.5) | 25.5 (18.5, 34) | 41.5 (33.5, 50.5) | 7.84e-151 |
| **Suprailiac Skinfold (mm)** | N (observed) | 2778 | 1209 | 1569 | |
| | Censored (%) | 283 (9.1%) | 27 (2.2%) | 256 (13.8%) | |
| | Missing[2] | 41 | 16 | 25 | |
| | Min | 3.5 | 3.5 | 4 | |
| | Median (Q1, Q3) | 32.5 (20.5, 45) | 19.5 (13.5, 26.5) | 41.5 (32.5, 50) | 2.78e-281 |
| **Triceps Skinfold (mm)** | N (observed) | 2920 | 1230 | 1690 | |
| | Censored (%) | 160 (5.2%) | 10 (0.8%) | 150 (8.1%) | |
| | Missing[2] | 22 | 12 | 10 | |
| | Min | 4 | 4 | 5 | |
| | Median (Q1, Q3) | 31 (18.5, 41) | 17 (13, 22) | 39.5 (33, 46) | < 5e-324 |

[1]t-test for Age and BMI and Wilcoxon rank sum test for skinfold thickness. [2]Missing percentage is shown out of overall male or female samples.

### S2 Table: Independently associated loci in meta-analysis of Abdominal skinfold thickness identified by GCTA-COJO stepwise selection at $p < 5×10^{-6}$

#### a) GWAS Summary

| | *Meta-analysis of Abdominal Skinfold thickness (*Total: 4,808, Males: 2,042, Females: 2,766*)* | | | | | | | | | | | |
|---|---|---|---|---|---|---|---|---|---|---|---|---|
| | | | ***Test Statistics in Meta-analysis*** | | | ***Test Statistics in Males*** | | | ***Test Statistics in Females*** | | | |
| **Trait** | **SNP** (Chr:Pos:Ref:Alt) | **RefA** | **Meta-Freq** | **Meta-Effect (SE)** | **Meta-P** | **Male-Freq** | **Male-Effect (SE)** | **Male-P** | **Fem-Freq** | **Fem-Effect (SE)** | **Fem-P** | **HET_P** |
| Abdominal | 6:16899547:G:T | T | 0.3324 | -0.1453 (0.0307) | 2.16E-06 | 0.3306 | -0.1349 (0.0470) | 4.11E-03 | 0.3337 | -0.1530 (0.040) | 1.56E-04 | 7.71E-01 |
| Abdominal | 8:138645181:T:A | A | 0.0620 | 0.2817 (0.0596) | 2.28E-06 | 0.0590 | 0.2399 (0.0927) | 9.63E-03 | 0.0642 | 0.3113 (0.077) | 6.37E-05 | 5.56E-01 |
| Abdominal | 10:52826734:TCTC:T | T | 0.0381 | 0.3460 (0.0749) | 3.86E-06 | 0.0340 | 0.2468 (0.1212) | 4.17E-02 | 0.0407 | 0.4073 (0.095) | 1.92E-05 | 2.98E-01 |
| Abdominal | 10:92845304:G:A | A | 0.2222 | 0.1608 (0.0350) | 4.28E-06 | 0.2307 | 0.1493 (0.0523) | 4.30E-03 | 0.2153 | 0.1701 (0.047) | 3.00E-04 | 7.68E-01 |
| Abdominal | 11:96937284:A:C | C | 0.3270 | 0.1461 (0.0306) | 1.77E-06 | 0.3372 | 0.1848 (0.0456) | 5.11E-05 | 0.3187 | 0.1146 (0.041) | 5.43E-03 | 2.54E-01 |
| Abdominal | 12:8883177:G:A | A | 0.0118 | -0.6341 (0.1352) | 2.72E-06 | 0.0108 | -0.7288 (0.2135) | 6.39E-04 | 0.0125 | -0.5707 (0.174) | 1.09E-03 | 5.66E-01 |
| Abdominal | 15:76318238:A:T | T | 0.1525 | 0.2163 (0.0398) | 5.67E-08 | 0.1494 | 0.2520 (0.0609) | 3.47E-05 | 0.1549 | 0.1895 (0.0398) | 3.22E-04 | 4.37E-01 |
| Abdominal | 15:77545511:C:T | T | 0.0185 | 0.4992 (0.1044) | 1.73E-06 | 0.0181 | 0.8017 (0.1608) | 6.14E-07 | 0.0188 | 0.2788 (0.1372) | 4.22E-02 | 1.34E-02 |
| Abdominal | 17:79335608:C:T | T | 0.3118 | -0.1474 (0.0316) | 3.10E-06 | 0.3071 | -0.1598 (0.0485) | 9.72E-04 | 0.3153 | -0.1381 (0.0417) | 9.16E-04 | 7.34E-01 |
| Abdominal | 22:44489710:A:G | G | 0.1601 | 0.1818 (0.0389) | 2.96E-06 | 0.1663 | 0.2181 (0.0577) | 1.56E-04 | 0.1549 | 0.1516 (0.0527) | 4.02E-03 | 3.95E-01 |

#### b) Conditional and Joint Analysis

| | | | | | *COJO Analysis* | | | |
|---|---|---|---|---|---|---|---|---|
| **Trait** | **SNP (Chr:Pos:Ref:Alt)** | **A1** | **Est. Freq** | **Joint beta** | **SE** | **Joint P** | **Est. N** | **LD (r)** |
| Abdominal | 6:16899547:G:T | T | 0.3325 | -0.1453 | 0.0308 | 2.33E-06 | 4769 | 0 |
| Abdominal | 8:138645181:T:A | A | 0.0619 | 0.2817 | 0.0597 | 2.40E-06 | 4828 | 0 |
| Abdominal | 10:52826734:TCTC:T | T | 0.0380 | 0.3460 | 0.0751 | 4.03E-06 | 4852 | 0 |
| Abdominal | 10:92845304:G:A | A | 0.2215 | 0.1608 | 0.0351 | 4.55E-06 | 4712 | 0 |
| Abdominal | 11:96937284:A:C | C | 0.3259 | 0.1461 | 0.0307 | 1.90E-06 | 4840 | 0 |
| Abdominal | 12:8883177:G:A | A | 0.0116 | -0.6341 | 0.1355 | 2.87E-06 | 4679 | 0 |
| Abdominal | 15:76318238:A:T | T | 0.1523 | 0.2262 | 0.0400 | 1.52E-08 | 4865 | -0.0499 |
| Abdominal | 15:77545511:C:T | T | 0.0184 | 0.5282 | 0.1048 | 4.59E-07 | 5040 | 0 |
| Abdominal | 17:79335608:C:T | T | 0.3118 | -0.1474 | 0.0317 | 3.25E-06 | 4655 | 0 |
| Abdominal | 22:44489710:A:G | G | 0.1605 | 0.1818 | 0.0390 | 3.11E-06 | 4903 | 0 |

*LD (r): signed correlation between a conditionally independent signal and the next selected signal on the same chromosome (ordered by position), as reported by GCTA-COJO in the LD reference sample. It is 0 for the last signal on a chromosome and for signals more than 10 Mb apart (beyond the COJO window).*

#### c) Index SNPs annotation

| Trait | Index SNP<br>(Chr:Pos:Ref:Alt) | Nearby Gene | Consequence | Impact | biotype |
| --- | --- | --- | --- | --- | --- |
| Abdominal | 6:16899547:G:T | ENSG00000287347 | downstream gene variant;<br>intron variant, non-coding transcript variant;<br>upstream gene variant | MODIFIER | lncRNA |
| Abdominal | 8:138645181:T:A | COL22A1 | intron variant;<br>intron variant, non-coding transcript variant | MODIFIER | Protein coding |
| Abdominal | 10:52826734:TCTC:T | ENSG00000306279 | intron variant, non-coding transcript variant | MODIFIER | lncRNA |
| Abdominal | 10:92845304:G:A | EXOC6 | upstream gene variant; intron variant;<br>intron variant, non-coding transcript variant | MODIFIER | Protein coding |
| Abdominal | 11:96937284:A:C | LINC02737 | intron variant, non-coding transcript variant | MODIFIER | lncRNA |
| Abdominal | 12:8883177:G:A | A2ML1 | intron variant, NMD transcript variant;<br>intron variant, non-coding transcript variant | MODIFIER | lncRNA |
| Abdominal | 15:76318238:A:T | ENSG00000298977 | downstream gene variant;<br>intron variant, non-coding transcript variant | MODIFIER | lncRNA |
| Abdominal | 15:77545511:C:T | ENSG00000259420 | intron variant, non-coding transcript variant | MODIFIER | lncRNA |
| Abdominal | 17:79335608:C:T | RBFOX3 | intron variant, non-coding transcript variant;<br>intron variant | MODIFIER | Protein coding |
| Abdominal | 22:44489710:A:G | RTL6 | downstream gene variant;<br>upstream gene variant | MODIFIER | Protein coding |

#### d) Bayesian fine mapping with number of SNPs in 95% credible set and top SNP in each credible set with annotation

| Trait | Index SNP (Chr:Pos:Ref:Alt) | *Range_cs (kb)* | *SNPs_cs* | *SNPs (pip>0.9)* | *SNPs (pip>0.5)* | *SNPs (pip>0.1)* | *Top_SNP* | *Top_PIP* | *Nearby Genes from Top SNP* | Consequence | Impact | biotype |
|---|---|---|---|---|---|---|---|---|---|---|---|---|
| Abdominal | 6:16899547:G:T | 984.9 | 79 | 0 | 0 | 4 | 6:16899547:G:T | 0.3480 | ENSG00000287347 | Downstream gene variant; intron variant, non-coding transcript variant; upstream gene variant | MODIFIER | lncRNA |
| Abdominal | 8:138645181:T:A | 999.2 | 1591 | 0 | 1 | 1 | 8:138645181:T:A | 0.6804 | COL22A1 | Intron variant; intron variant, non-coding transcript variant | MODIFIER | Protein coding |
| Abdominal | 10:52826734:TCTC:T | 958 | 242 | 0 | 0 | 3 | 10:52826734:TCTC:T | 0.1879 | ENSG00000306279 | Intron variant, non-coding transcript variant | MODIFIER | lncRNA |
| Abdominal | 10:92845304:G:A | 258.3 | 124 | 0 | 0 | 0 | 10:92902190:C:G | 0.0320 | EXOC6 | Intron variant; downstream gene variant; regulatory region variant | MODIFIER | Protein coding |
| Abdominal | 11:96937284:A:C | 98.6 | 38 | 0 | 0 | 0 | 11:96937284:A:C | 0.0400 | LINC02737 | Intron variant, non-coding transcript variant | MODIFIER | lncRNA |
| Abdominal | 12:8883177:G:A | 981.1 | 334 | 0 | 0 | 3 | 12:8883177:G:A | 0.4105 | A2ML1 | Intron variant, NMD transcript variant; intron variant, non-coding transcript variant | MODIFIER | lncRNA |
| Abdominal | 15:76318238:A:T | 801.7 | 34 | 0 | 0 | 3 | 15:76318238:A:T | 0.1883 | ENSG00000298977 | Downstream gene variant; intron variant, non-coding transcript variant | MODIFIER | lncRNA |
| Abdominal | 15:77545511:C:T | 530.3 | 16 | 0 | 1 | 2 | 15:77545511:C:T | 0.5239 | ENSG00000259420 | Intron variant, non-coding transcript variant | MODIFIER | lncRNA |
| Abdominal | 17:79335608:C:T | 451.8 | 88 | 0 | 0 | 1 | 17:79335608:C:T | 0.1436 | RBFOX3 | Intron variant, non-coding transcript variant; intron variant | MODIFIER | Protein coding |
| *Abdominal* | 22:44489710:A:G[#] | - | - | - | - | - | - | - | - | - | - | - |

*a) Signals were selected on conditional p-values (--cojo-slct, --cojo-p 5e-6, --cojo-collinear 0.9). The marginal P (S2a Table) and the joint P (S2b Table) from the final COJO model are both shown. The marginal p values exceed $5×10^{-6}$ for a signal selected after conditioning (†). The joint p values can slightly exceed it because COJO re-estimates standard errors in the joint model (*).*

*b) Loci at which PAINTOR’s estimate of the prior effect variance was not positive could not be fine-mapped and are listed without credible sets (#).*

### S3 Table: Independently associated loci in meta-analysis of forearm skinfold thickness identified by GCTA-COJO stepwise selection at $p < 5×10^{-6}$

#### a) GWAS Summary

| | ***Meta-analysis of Forearm Skinfold thickness (*Total: 4,837, Males: 2,041, Females: 2,796*)*** | | | | | | | | | | | |
|---|---|---|---|---|---|---|---|---|---|---|---|---|
| | | | ***Test Statistics in Meta-analysis*** | | | ***Test Statistics in Males*** | | | ***Test Statistics in Females*** | | | |
| **Trait** | **SNP (Chr:Pos:Ref:Alt)** | **RefA** | **Meta-Freq** | **Meta-Effect (SE)** | **Meta-P** | **Male-Freq** | **Male-Effect (SE)** | **Male-P** | **Fem-Freq** | **Fem-Effect (SE)** | **Fem-P** | **HET_P** |
| Forearm | 1:78556513:T:C | C | 0.0321 | 0.3302 (0.0697) | 2.18E-06 | 0.0331 | 0.2554 (0.0986) | 9.59E-03 | 0.0311 | 0.4051 (0.0986) | 4.01E-05 | 2.83E-01 |
| Forearm | 1:230745317:C:T | T | 0.3993 | 0.1202 (0.0253) | 1.98E-06 | 0.4057 | 0.1332 (0.0362) | 2.37E-04 | 0.3932 | 0.1079 (0.0353) | 2.23E-03 | 6.17E-01 |
| Forearm | 2:109630958:C:T | C | 0.4936 | 0.1207 (0.0243) | 6.87E-07 | 0.4833 | 0.1110 (0.0352) | 1.62E-03 | 0.5029 | 0.1294 (0.0336) | 1.16E-04 | 7.05E-01 |
| Forearm | 3:12441019:G:T | T | 0.1497 | 0.2564 (0.0345) | 1.04E-13 | 0.1561 | 0.1220 (0.0488) | 1.25E-02 | 0.1434 | 0.3906 (0.0487) | 1.12E-15 | 9.83E-05 |
| Forearm | 3:30872153:C:A | A | 0.3732 | 0.1259 (0.0255) | 8.17E-07 | 0.3653 | 0.1140 (0.0374) | 2.29E-03 | 0.3802 | 0.1362 (0.0349) | 9.65E-05 | 6.64E-01 |
| Forearm | 5:2384602:C:G | C | 0.0478 | -0.2652 (0.0579) | 4.70E-06 | 0.0519 | -0.2156 (0.0813) | 8.03E-03 | 0.0436 | -0.3163 (0.0826) | 1.27E-04 | 3.85E-01 |
| Forearm | 6:128078512:C:T | T | 0.3914 | -0.1228 (0.025) | 9.07E-07 | 0.3988 | -0.1318 (0.0360) | 2.49E-04 | 0.3845 | -0.1145 (0.0348) | 1.01E-03 | 7.29E-01 |
| Forearm | 9:14846995:C:T | T | 0.4861 | -0.1152 (0.025) | 4.01E-06 | 0.4762 | -0.1098 (0.0368) | 2.83E-03 | 0.4945 | -0.1197 (0.0340) | 4.32E-04 | 8.43E-01 |
| Forearm | 11:24720295:T:A | T | 0.4297 | -0.1215 (0.0251) | 1.34E-06 | 0.4314 | -0.1588 (0.0364) | 1.30E-05 | 0.4281 | -0.0876 (0.0347) | 1.16E-02 | 1.57E-01 |
| Forearm | 16:81140996:A:C | A | 0.1109 | -0.1834 (0.0389) | 2.47E-06 | 0.1146 | -0.1686 (0.0554) | 2.36E-03 | 0.1073 | -0.1979 (0.0547) | 2.97E-04 | 7.06E-01 |
| Forearm | 17:50555682:G:A | A | 0.1848 | 0.2582 (0.0317) | 3.62E-16 | 0.1786 | 0.1601 (0.0466) | 5.89E-04 | 0.1901 | 0.3425 (0.0432) | 2.21E-15 | 4.08E-03 |
| Forearm | 17:65969239:G:A | A | 0.0125 | 0.5032 (0.1089) | 3.84E-06 | 0.0140 | 0.4551 (0.1458) | 1.80E-03 | 0.0107 | 0.5640 (0.1638) | 5.76E-04 | 6.20E-01 |

#### b) Conditional and Joint Analysis

| | | | | | | | ***COJO Analysis*** | | | |
|---|---|---|---|---|---|---|---|---|---|---|
| **Trait** | **SNP (Chr:Pos:Ref:Alt)** | **POS** | **A1** | **A2** | **Est. Freq** | **Joint beta** | **SE** | **Joint P** | **Est. N** | **LD (r)** |
| Forearm | 1:78556513:T:C | 78556513 | C | T | 0.0320 | 0.3302 | 0.0699 | 2.28E-06 | 4843 | 0 |
| Forearm | 1:230745317:C:T | 230745317 | T | C | 0.3990 | 0.1202 | 0.0254 | 2.13E-06 | 4760 | 0 |
| Forearm | 2:109630958:C:T | 109630958 | C | T | 0.4946 | 0.1207 | 0.0244 | 7.22E-07 | 4951 | 0 |
| Forearm | 3:12441019:G:T | 12441019 | T | G | 0.1484 | 0.2564 | 0.0347 | 1.47E-13 | 4792 | 0 |
| Forearm | 3:30872153:C:A | 30872153 | A | C | 0.3740 | 0.1259 | 0.0256 | 8.42E-07 | 4803 | 0 |
| Forearm | 5:2384602:C:G | 2384602 | C | G | 0.0472 | -0.2652 | 0.0580 | 4.86E-06 | 4792 | 0 |
| Forearm | 6:128078512:C:T | 128078512 | T | C | 0.3905 | -0.1228 | 0.0251 | 9.56E-07 | 4908 | 0 |
| Forearm | 9:14846995:C:T | 14846995 | T | C | 0.4871 | -0.1152 | 0.0251 | 4.26E-06 | 4682 | 0 |
| Forearm | 11:24720295:T:A | 24720295 | T | A | 0.4300 | -0.1215 | 0.0252 | 1.37E-06 | 4733 | 0 |
| Forearm | 16:81140996:A:C | 81140996 | A | C | 0.1102 | -0.1834 | 0.0390 | 2.55E-06 | 4899 | 0 |
| Forearm | 17:50555682:G:A | 50555682 | A | G | 0.1851 | 0.2582 | 0.0319 | 5.96E-16 | 4784 | 0 |
| Forearm | 17:65969239:G:A | 65969239 | A | G | 0.0121 | 0.5032 | 0.1091 | 4.00E-06 | 4995 | 0 |

*LD (r): signed correlation between a conditionally independent signal and the next selected signal on the same chromosome (ordered by position), as reported by GCTA-COJO in the LD reference sample. It is 0 for the last signal on a chromosome and for signals more than 10 Mb apart (beyond the COJO window).*

#### c) Index SNPs annotation

| Trait | Index SNP (Chr:Pos:Ref:Alt) | Nearby Gene | Consequence | Impact | biotype |
| --- | --- | --- | --- | --- | --- |
| Forearm | 1:78556513:T:C | - | intergenic variant | MODIFIER | - |
| Forearm | 1:230745317:C:T | CAPN9;<br>AGT | upstream gene variant;<br>intron variant, non-coding transcript variant;<br>intron variant | MODIFIER | protein coding |
| Forearm | 2:109630958:C:T | RANBP2 | intron variant | MODIFIER | protein coding |
| Forearm | 3:12441019:G:T | ENSG00000296333 | upstream gene variant | MODIFIER | lncRNA |
| Forearm | 3:30872153:C:A | GADL1 | intron variant | MODIFIER | protein coding |
| Forearm | 5:2384602:C:G | | intergenic variant | MODIFIER | - |
| Forearm | 6:128078512:C:T | PTPRK;<br>PTPRK-AS1 | intron variant;<br>intron variant, non-coding transcript variant;<br>intron variant, NMD transcript variant | MODIFIER | protein coding |
| Forearm | 9:14846995:C:T | RNU6-1260P;<br>FREM1 | upstream gene variant;<br>intron variant, NMD transcript variant;<br>intron variant;<br>downstream gene variant;<br>intron variant, non-coding transcript variant | MODIFIER | snRNA |
| Forearm | 11:24720295:T:A | LUZP2 | intron variant;<br>intron variant, non-coding transcript variant | MODIFIER | protein coding |
| Forearm | 16:81140996:A:C | PKD1L2 | intron variant, non-coding transcript variant;<br>intron variant;<br>upstream gene variant | MODIFIER | protein coding LoF |
| Forearm | 17:50555682:G:A | SPATA20;<br>CACNA1G-AS1 | 3 ‘ UTR variant;<br>non-coding transcript exon variant;<br>3 ‘ UTR variant, NMD transcript variant;<br>downstream gene variant | MODIFIER | protein coding |
| Forearm | 17:65969239:G:A | CEP112 | intron variant;<br>intron variant, NMD transcript variant;<br>intron variant, non-coding transcript variant | MODIFIER | protein coding |

#### d) Bayesian fine mapping with number of SNPs in 95% credible set and top SNP in each credible set with annotation

| Trait | Index SNP (Chr:Pos:Ref:Alt) | *Range_cs (kb)* | *SNPs_cs* | *SNPs (pip>0.9)* | *SNPs (pip>0.5)* | *SNPs (pip>0.1)* | *Top_SNP* | *Top_PIP* | *Nearby Genes from Top SNP* | Consequence | Impact | biotype |
| --- | --- | --- | --- | --- | --- | --- | --- | --- | --- | --- | --- | --- |
| Forearm | 1:78556513:T:C | 590.2 | 46 | 0 | 0 | 2 | 1:78539851:T:C | 0.1464 | PTGFR | Downstream gene variant; 3 prime UTR variant; | MODIFIER | protein coding |

| | | | | | | | | | | | |
|---|---|---|---|---|---|---|---|---|---|---|---|
| Forearm | 1:230745317:C:T | 949.2 | 404 | 0 | 0 | 1 | 1:230745317:C:T | 0.1284 | CAPN9; AGT | Upstream gene variant; intron variant, non-coding transcript variant; intron variant | MODIFIER | Protein coding |
| Forearm | 2:109630958:C:T | 121.6 | 22 | 0 | 0 | 0 | 2:109630958:C:T | 0.0811 | RANBP2 | Intron variant | MODIFIER | Protein coding |
| Forearm | 3:12441019:G:T | 149 | 6 | 0 | 1 | 2 | 3:12441019:G:T | 0.6278 | ENSG00000296333 | Upstream gene variant; regulatory region variant | MODIFIER | lncRNA |
| Forearm | 3:30872153:C:A | 459.7 | 78 | 0 | 0 | 0 | 3:30872153:C:A | 0.0859 | GADL1 | Intron variant | MODIFIER | Protein coding |
| Forearm | 5:2384602:C:G | 729.4 | 54 | 0 | 0 | 0 | 5:2384602:C:G | 0.0833 | | Intergenic variant | MODIFIER | - |
| Forearm | 6:128078512:C:T | 165.7 | 51 | 0 | 0 | 0 | 6:128240161:AG:A | 0.0959 | PTPRK | Splice polypyrimidine tract variant, intron variant, non-coding transcript variant; splice polypyrimidine tract variant, intron variant; intron variant; splice polypyrimidine tract variant, intron variant, NMD transcript variant; regulatory region variant | LOW | Protein coding |
| Forearm | 9:14846995:C:T | 990 | 88 | 0 | 1 | 2 | 9:14847177:T:C | 0.5832 | RNU6-1260P; FREM1 | Upstream gene variant; intron variant, NMD transcript variant; intron variant; downstream gene variant; intron variant, non-coding transcript variant; splice donor region variant, intron variant, non-coding transcript variant; regulatory region variant | MODIFIER | snRNA |
| Forearm | 11:24720295:T:A | 579.1 | 73 | 0 | 0 | 5 | 11:24723046:T:C | 0.1671 | LUZP2 | Intron variant; intron variant, non-coding transcript variant | MODIFIER | Protein coding |
| Forearm | 16:81140996:A:C | 234.8 | 57 | 0 | 0 | 1 | 16:81147292:G:A | 0.1057 | PKD1L2 | Splice donor region variant, intron variant, non-coding transcript variant; splice donor region variant, intron variant; intron variant, non-coding transcript variant | LOW | Protein coding LoF |
| Forearm | 17:50555682:G:A | 21.8 | 11 | 0 | 0 | 2 | 17:50559636:T:C | 0.2058 | SPATA20; CACNA1G; CACNA1G-AS1 | Downstream gene variant; upstream gene variant; intron variant, non-coding transcript variant; regulatory region variant | MODIFIER | Protein coding |
| Forearm | 17:65969239:G:A | 898.1 | 742 | 0 | 0 | 2 | 17:65969239:G:A | 0.1401 | CEP112 | Intron variant; intron variant, NMD transcript variant; intron variant, non-coding transcript variant | MODIFIER | Protein coding |

*a) Signals were selected on conditional p-values (--cojo-slct, --cojo-p 5e-6, --cojo-collinear 0.9). The marginal P (S3a Table) and the joint P (S3b Table) from the final COJO model are both shown. The marginal p values exceed $5×10^{-6}$ for a signal selected after conditioning (†). The joint p values can slightly exceed it because COJO re-estimates standard errors in the joint model (*).*

*b) Loci at which PAINTOR’s estimate of the prior effect variance was not positive could not be fine-mapped and are listed without credible sets (#).*

### S4 Table: Independently associated loci in meta-analysis of subscapular skinfold thickness identified by GCTA-COJO stepwise selection at $p < 5 \times 10^{-6}$

#### a) GWAS Summary

| | *Meta-analysis of Subscapular Skinfold thickness (*Total: 4,824, Males: 2,042, Females: 2,782*)* | | | | | | | | | | | |
|---|---|---|---|---|---|---|---|---|---|---|---|---|
| | | | ***Test Statistics in Meta-analysis*** | | | ***Test Statistics in Males*** | | | ***Test Statistics in Females*** | | | |
| **Trait** | **SNP (Chr:Pos:Ref:Alt)** | **RefA** | **Meta-Freq** | **Meta-Effect (SE)** | **Meta-P** | **Male-Freq** | **Male-Effect (SE)** | **Male-P** | **Fem-Freq** | **Fem-Effect (SE)** | **Fem-P** | **HET_P** |
| Subscapular | 4:37913653:G:A | A | 0.3566 | 0.1416 (0.0297) | 1.88E-06 | 0.3533 | 0.1484 (0.0441) | 7.74E-04 | 0.3593 | 0.1360 (0.0402) | 7.13E-04 | 8.36E-01 |
| Subscapular | 4:170712621:G:A | A | 0.421 | -0.1363 (0.0287) | 2.07E-06 | 0.4270 | -0.1190 (0.0423) | 4.93E-03 | 0.4159 | -0.1511 (0.0391) | 1.11E-04 | 5.78E-01 |
| Subscapular | 5:18788713:C:T | T | 0.0314 | 0.4426 (0.0809) | 4.40E-08 | 0.0331 | 0.3198 (0.1175) | 6.48E-03 | 0.0298 | 0.5531 (0.1114) | 6.96E-07 | 1.50E-01 |
| Subscapular | 6:91502173:T:G | G | 0.14 | 0.1873 (0.0405) | 3.78E-06 | 0.1469 | 0.2456 (0.0590) | 3.13E-05 | 0.1339 | 0.1353 (0.0558) | 1.53E-02 | 1.74E-01 |
| Subscapular | 6:169835797:G:T | T | 0.2832 | -0.1512 (0.0305) | 7.27E-07 | 0.2823 | -0.1724 (0.0455) | 1.51E-04 | 0.2840 | -0.1338 (0.0412) | 1.15E-03 | 5.29E-01 |
| Subscapular | 8:41342622:C:T | T | 0.027 | 0.3961 (0.0866) | 4.80E-06 | 0.0284 | 0.2554 (0.1282) | 4.64E-02 | 0.0259 | 0.5141 (0.1174) | 1.20E-05 | 1.37E-01 |
| Subscapular | 15:68770607:C:T | T | 0.0105 | 0.7289 (0.1371) | 1.05E-07 | 0.0110 | 0.7189 (0.1999) | 3.22E-04 | 0.0101 | 0.7378 (0.1883) | 8.94E-05 | 9.45E-01 |
| Subscapular | 16:82793423:C:G | G | 0.1061 | -0.2158 (0.0464) | 3.27E-06 | 0.1070 | -0.1498 (0.0695) | 3.10E-02 | 0.1053 | -0.2689 (0.0623) | 1.59E-05 | 2.02E-01 |
| Subscapular | 17:47813532:A:G | G | 0.0767 | -0.2483 (0.0539) | 4.06E-06 | 0.0754 | -0.2626 (0.0796) | 9.77E-04 | 0.0778 | -0.2363 (0.0732) | 1.24E-03 | 8.08E-01 |
| Subscapular | 17:68140179:G:C | G | 0.1425 | 0.1784 (0.0406) | 1.13E-05[†] | 0.1393 | 0.2236 (0.0598) | 1.83E-04 | 0.1452 | 0.1395 (0.0554) | 1.18E-02 | 3.02E-01 |
| Subscapular | 17:70984038:A:G | G | 0.1512 | 0.2018 (0.039) | 2.35E-07 | 0.1533 | 0.1658 (0.0578) | 4.11E-03 | 0.1495 | 0.2320 (0.0530) | 1.18E-05 | 3.98E-01 |
| Subscapular | 17:75303550:A:G | G | 0.3338 | -0.1329 (0.0297) | 7.52E-06[†] | 0.3303 | -0.1367 (0.0443) | 2.01E-03 | 0.3366 | -0.1298 (0.0400) | 1.17E-03 | 9.08E-01 |

#### b) Conditional and Joint Analysis

| | COJO Analysis | | | | | | | |
|---|---|---|---|---|---|---|---|---|
| **Trait** | **SNP (Chr:Pos:Ref:Alt)** | **A1** | **Est. Freq** | **Joint beta** | **SE** | **Joint P** | **Est. N** | **LD (r)** |
| Subscapular | 4:37913653:G:A | A | 0.3568 | 0.1416 | 0.0298 | 1.97E-06 | 4805 | 0 |
| Subscapular | 4:170712621:G:A | A | 0.4212 | -0.1363 | 0.0288 | 2.15E-06 | 4844 | 0 |
| Subscapular | 5:18788713:C:T | T | 0.0313 | 0.4426 | 0.0811 | 4.90E-08 | 4879 | 0 |
| Subscapular | 6:91502173:T:G | G | 0.1393 | 0.1873 | 0.0406 | 3.93E-06 | 4926 | 0 |
| Subscapular | 6:169835797:G:T | T | 0.2836 | -0.1512 | 0.0306 | 7.57E-07 | 5150 | 0 |
| Subscapular | 8:41342622:C:T | T | 0.0271 | 0.3961 | 0.0868 | 5.00E-06 | 4938 | 0 |
| Subscapular | 15:68770607:C:T | T | 0.0104 | 0.7289 | 0.1375 | 1.15E-07 | 4975 | 0 |
| Subscapular | 16:82793423:C:G | G | 0.1057 | -0.2158 | 0.0465 | 3.47E-06 | 4764 | 0 |
| Subscapular | 17:47813532:A:G | G | 0.0770 | -0.2483 | 0.0540 | 4.29E-06 | 4728 | 0 |
| Subscapular | 17:68140179:G:C | G | 0.1427 | 0.1920 | 0.0408 | 2.47E-06 | 4832 | -0.0616 |
| Subscapular | 17:70984038:A:G | G | 0.1516 | 0.2177 | 0.0392 | 2.75E-08 | 4979 | 0.0263 |
| Subscapular | 17:75303550:A:G | G | 0.3330 | -0.1371 | 0.0298 | 4.10E-06 | 4961 | 0 |

*LD (r): signed correlation between a conditionally independent signal and the next selected signal on the same chromosome (ordered by position), as reported by GCTA-COJO in the LD reference sample. It is 0 for the last signal on a chromosome and for signals more than 10 Mb apart (beyond the COJO window).*

#### c) Index SNPs annotation

| Trait | Index SNP<br>(Chr:Pos:Ref:Alt) | Nearby Gene | Consequence | Impact | biotype |
| --- | --- | --- | --- | --- | --- |
| Subscapular | 4:37913653:G:A | TBC1D1 | intron variant;<br>intron variant, non-coding transcript variant | MODIFIER | Protein coding |
| Subscapular | 4:170712621:G:A | - | intergenic variant | MODIFIER | - |
| Subscapular | 5:18788713:C:T | - | intergenic variant | MODIFIER | - |
| Subscapular | 6:91502173:T:G | - | intergenic variant | MODIFIER | - |
| Subscapular | 6:169835797:G:T | LINC00574 | intron variant, non-coding transcript variant;<br>downstream gene variant | MODIFIER | lncRNA |
| Subscapular | 8:41342622:C:T | - | intergenic variant | MODIFIER | - |
| Subscapular | 15:68770607:C:T | ENSG00000306312 | intron variant, non-coding transcript variant | MODIFIER | lncRNA |
| Subscapular | 16:82793423:C:G | CDH13;<br>LOC101928446 | intron variant;<br>intron variant, NMD transcript variant;<br>intron variant, non-coding transcript variant | MODIFIER | Protein coding |
| Subscapular | 17:47813532:A:G | OSBPL7 | intron variant;<br>upstream gene variant;<br>intron variant, NMD transcript variant;<br>downstream gene variant;<br>intron variant, non-coding transcript variant | MODIFIER | Protein coding |
| Subscapular | 17:68140179:G:C | LRRC37A16P;<br>SH3GL1P3;<br>LINC00674 | intron variant, non-coding transcript variant;<br>upstream gene variant;<br>downstream gene variant | MODIFIER | lncRNA |
| Subscapular | 17:70984038:A:G | - | intergenic variant | MODIFIER | - |
| Subscapular | 17:75303550:A:G | - | intergenic variant | MODIFIER | - |

#### d) Bayesian fine mapping with number of SNPs in 95% credible set and top SNP in each credible set with annotation

| Trait | Index SNP (Chr:Pos:Ref:Alt) | *Range_cs (kb)* | *SNPs_cs* | *SNPs (pip>0.9)* | *SNPs (pip>0.5)* | *SNPs (pip>0.1)* | *Top_SNP* | *Top_PIP* | *Nearby Genes from Top SNP* | Consequence | Impact | biotype |
|---|---|---|---|---|---|---|---|---|---|---|---|---|
| Subscapular | 4:37913653:G:A | 949.4 | 383 | 0 | 0 | 2 | 4:37913653:G:A | 0.3541 | TBC1D1 | Intron variant; intron variant, non-coding transcript variant | MODIFIER | Protein coding |
| Subscapular | 4:170712621:G:A | 156.6 | 146 | 0 | 0 | 0 | 4:170712621:G:A | 0.0243 | - | Intergenic variant | MODIFIER | - |
| Subscapular | 5:18788713:C:T | 43.2 | 12 | 0 | 0 | 1 | 5:18788713:C:T | 0.3969 | - | Intergenic variant | MODIFIER | - |
| Subscapular | 6:91502173:T:G | 997.8 | 832 | 0 | 1 | 1 | 6:91502173:T:G | 0.5486 | - | Intergenic variant | MODIFIER | - |
| Subscapular | 6:169835797:G:T | 775.6 | 222 | 0 | 0 | 0 | 6:169835797:G:T | 0.0649 | LINC00574 | Intron variant, non-coding transcript variant; downstream gene variant | MODIFIER | lncRNA |
| Subscapular | 8:41342622:C:T | 995.1 | 618 | 0 | 1 | 1 | 8:41342622:C:T | 0.8306 | - | Regulatory region variant; intergenic variant | MODIFIER | enhancer |
| Subscapular | 15:68770607:C:T | 15 | 13 | 0 | 1 | 2 | 15:68770607:C:T | 0.5279 | ENSG00000306312 | Intron variant, non-coding transcript variant | MODIFIER | lncRNA |
| Subscapular | 16:82793423:C:G | 991.1 | 318 | 0 | 0 | 4 | 16:82793423:C:G | 0.2273 | CDH13; LOC101928446 | Intron variant; intron variant, NMD transcript variant; intron variant, non-coding transcript variant | MODIFIER | Protein coding |
| Subscapular | 17:47813532:A:G | 991.4 | 974 | 0 | 0 | 2 | 17:47813532:A:G | 0.4413 | OSBPL7 | Intron variant; upstream gene variant; intron variant, NMD transcript variant; downstream gene variant; intron variant, non-coding transcript variant | MODIFIER | Protein coding |
| Subscapular | 17:68140179:G:C | 958.3 | 443 | 0 | 0 | 0 | 17:68140179:G:C | 0.0449 | LRRC37A16P; SH3GL1P3; LINC00674 | Intron variant, non-coding transcript variant; upstream gene variant; downstream gene variant | MODIFIER | lncRNA |
| Subscapular | 17:70984038:A:G | 974.6 | 99 | 0 | 1 | 1 | 17:70984038:A:G | 0.5426 | - | Intergenic variant | MODIFIER | - |
| Subscapular | 17:75303550:A:G | 837 | 219 | 0 | 0 | 0 | 17:75303550:A:G | 0.0558 | - | Intergenic variant | MODIFIER | - |

*a) Signals were selected on conditional p-values (--cojo-slct, --cojo-p 5e-6, --cojo-collinear 0.9). The marginal P (S4a Table) and the joint P (S4b Table) from the final COJO model are both shown. The marginal p values can exceed $5 \times 10^{-6}$ for a signal selected after conditioning (†). The joint p values can slightly exceed it because COJO re-estimates standard errors in the joint model (*).*

*b) Loci at which PAINTOR’s estimate of the prior effect variance was not positive could not be fine-mapped and are listed without credible sets (#).*

### S5 Table: Independently associated loci in meta-analysis of suprailiac Skinfold thickness identified by GCTA-COJO stepwise selection at $p < 5×10^{-6}$

#### a) GWAS Summary

| | ***Meta-analysis of Suprailiac Skinfold thickness (*Total: 4,801, Males: 2,042, Females: 2,759*)*** | | | | | | | | | | | |
|---|---|---|---|---|---|---|---|---|---|---|---|---|
| | | | ***Test Statistics in Meta-analysis*** | | | ***Test Statistics in Males*** | | | ***Test Statistics in Females*** | | | |
| **Trait** | **SNP** (Chr:Pos:Ref:Alt) | **RefA** | **Meta-Freq** | **Meta-Effect (SE)** | **Meta-P** | **Male-Freq** | **Male-Effect (SE)** | **Male-P** | **Fem-Freq** | **Fem-Effect (SE)** | **Fem-P** | **HET_P** |
| Suprailiac | 1:94129998:T:G | T | 0.3434 | 0.1817 (0.0314) | 6.89E-09 | 0.3448 | 0.1756 (0.0477) | 2.30E-04 | 0.3423 | 0.1863 (0.0416) | 7.65E-06 | 8.65E-01 |
| Suprailiac | 1:110445953:G:A | G | 0.4017 | 0.1489 (0.0306) | 1.14E-06 | 0.4030 | 0.1937 (0.0461) | 2.69E-05 | 0.4007 | 0.1137 (0.0409) | 5.43E-03 | 1.95E-01 |
| Suprailiac | 1:167528771:G:A | A | 0.0608 | 0.3027 (0.0616) | 8.87E-07 | 0.0615 | 0.2112 (0.0927) | 2.27E-02 | 0.0603 | 0.3749 (0.0824) | 5.35E-06 | 1.87E-01 |
| Suprailiac | 2:134079617:GA:G | G | 0.013 | 0.6649 (0.1298) | 3.04E-07 | 0.0118 | 0.8956 (0.2072) | 1.54E-05 | 0.0138 | 0.5156 (0.1666) | 1.97E-03 | 1.53E-01 |
| Suprailiac | 2:231000740:C:T | C | 0.2568 | 0.157 (0.0343) | 4.64E-06 | 0.2444 | 0.1691 (0.0532) | 1.46E-03 | 0.2657 | 0.1483 (0.0448) | 9.38E-04 | 7.65E-01 |
| Suprailiac | 3:51126533:C:A | C | 0.2562 | 0.1666 (0.034) | 9.76E-07 | 0.2591 | 0.2186 (0.0514) | 2.12E-05 | 0.2539 | 0.1261 (0.0454) | 5.46E-03 | 1.77E-01 |
| Suprailiac | 6:106945375:T:C | C | 0.0128 | 0.7003 (0.134) | 1.74E-07 | 0.0152 | 0.7080 (0.1900) | 1.94E-04 | 0.0105 | 0.6926 (0.1891) | 2.49E-04 | 9.54E-01 |
| Suprailiac | 6:123392972:C:T | C | 0.4769 | -0.1389 (0.0299) | 3.50E-06 | 0.4821 | -0.1420 (0.0455) | 1.79E-03 | 0.4728 | -0.1365 (0.0398) | 5.99E-04 | 9.28E-01 |
| Suprailiac | 10:115835028:C:T | T | 0.0191 | -0.5333 (0.1109) | 1.53E-06 | 0.0198 | -0.3971 (0.1625) | 1.46E-02 | 0.0185 | -0.6520 (0.1518) | 1.73E-05 | 2.52E-01 |
| Suprailiac | 12:22922089:C:T | C | 0.2367 | 0.1582 (0.0345) | 4.45E-06 | 0.2397 | 0.1408 (0.0521) | 6.86E-03 | 0.2343 | 0.1717 (0.0460) | 1.88E-04 | 6.56E-01 |
| Suprailiac | 14:30877806:T:C | C | 0.2149 | 0.1856 (0.0363) | 3.12E-07 | 0.2216 | 0.1657 (0.0543) | 2.29E-03 | 0.2095 | 0.2015 (0.0487) | 3.52E-05 | 6.24E-01 |
| Suprailiac | 14:55885990:T:A | A | 0.4127 | 0.1513 (0.0302) | 5.53E-07 | 0.4153 | 0.1318 (0.0456) | 3.82E-03 | 0.4107 | 0.1666 (0.0404) | 3.68E-05 | 5.67E-01 |
| Suprailiac | 15:43150358:A:G | G | 0.0599 | 0.3022 (0.0633) | 1.81E-06 | 0.0595 | 0.3523 (0.0969) | 2.79E-04 | 0.0602 | 0.2649 (0.0836) | 1.52E-03 | 4.95E-01 |
| Suprailiac | 16:81023888:T:G | G | 0.043 | -0.3464 (0.0751) | 3.94E-06 | 0.0453 | -0.3489 (0.1107) | 1.62E-03 | 0.0410 | -0.3443 (0.1022) | 7.51E-04 | 9.76E-01 |
| Suprailiac | 22:22701401:C:T | T | 0.0134 | -0.6351 (0.1333) | 1.89E-06 | 0.0137 | -0.8332 (0.1990) | 2.82E-05 | 0.0132 | -0.4738 (0.1795) | 8.31E-03 | 1.80E-01 |

#### b) Conditional and Joint Analysis

| | | | | | ***COJO Analysis*** | | | |
|---|---|---|---|---|---|---|---|---|
| **Trait** | **SNP (Chr:Pos:Ref:Alt)** | **A1** | **Est. Freq** | **Joint beta** | **SE** | **Joint P** | **Est. N** | **LD (r)** |
| Suprailiac | 1:94129998:T:G | T | 0.3436 | 0.1817 | 0.0315 | 8.06E-09 | 4793 | 0 |
| Suprailiac | 1:110445953:G:A | G | 0.4017 | 0.1489 | 0.0307 | 1.21E-06 | 4745 | 0 |
| Suprailiac | 1:167528771:G:A | A | 0.0608 | 0.3027 | 0.0617 | 9.46E-07 | 4928 | 0 |
| Suprailiac | 2:134079617:GA:G | G | 0.0130 | 0.6649 | 0.1301 | 3.23E-07 | 4938 | 0 |
| Suprailiac | 2:231000740:C:T | C | 0.2561 | 0.1570 | 0.0344 | 4.93E-06 | 4758 | 0 |
| Suprailiac | 3:51126533:C:A | C | 0.2563 | 0.1666 | 0.0341 | 1.02E-06 | 4847 | 0 |
| Suprailiac | 6:106945375:T:C | C | 0.0127 | 0.7003 | 0.1344 | 1.87E-07 | 4702 | 0 |
| Suprailiac | 6:123392972:C:T | C | 0.4765 | -0.1389 | 0.0300 | 3.56E-06 | 4790 | 0 |
| Suprailiac | 10:115835028:C:T | T | 0.0191 | -0.5333 | 0.1112 | 1.61E-06 | 4634 | 0 |
| Suprailiac | 12:22922089:C:T | C | 0.2372 | 0.1582 | 0.0346 | 4.73E-06 | 4969 | 0 |
| Suprailiac | 14:30877806:T:C | C | 0.2151 | 0.1856 | 0.0364 | 3.40E-07 | 4801 | 0 |
| Suprailiac | 14:55885990:T:A | A | 0.4138 | 0.1513 | 0.0303 | 5.81E-07 | 4829 | 0 |
| Suprailiac | 15:43150358:A:G | G | 0.0601 | 0.3022 | 0.0634 | 1.91E-06 | 4733 | 0 |
| Suprailiac | 16:81023888:T:G | G | 0.0428 | -0.3464 | 0.0753 | 4.18E-06 | 4602 | 0 |
| Suprailiac | 22:22701401:C:T | T | 0.0132 | -0.6351 | 0.1336 | 2.00E-06 | 4545 | 0 |

*LD (r): signed correlation between a conditionally independent signal and the next selected signal on the same chromosome (ordered by position), as reported by GCTA-COJO in the LD reference sample. It is 0 for the last signal on a chromosome and for signals more than 10 Mb apart (beyond the COJO window).*

#### c) Index SNPs annotation

| ***Trait*** | **Index SNP (Chr:Pos:Ref:Alt)** | **Nearby Gene** | **Consequence** | **Impact** | **biotype** |
|---|---|---|---|---|---|
| *Suprailiac* | 1:94129998:T:G | - | intergenic variant | MODIFIER | - |
| *Suprailiac* | 1:110445953:G:A | LAMTOR5-AS1 | downstream gene variant | MODIFIER | lncRNA |
| *Suprailiac* | 1:167528771:G:A | CREG1;<br>LOC107985224 | downstream gene variant | MODIFIER | lncRNA |
| *Suprailiac* | 2:134079617:GA:G | - | intergenic variant | MODIFIER | - |
| *Suprailiac* | 2:231000740:C:T | SPATA3;<br>SPATA3-AS1 | intron variant, non-coding transcript variant;<br>upstream gene variant;<br>intron variant;<br>intron variant, NMD transcript variant | MODIFIER | Protein coding |

| | | | | | |
|---|---|---|---|---|---|
| *Suprailiac* | 3:51126533:C:A | DOCK3 | intron variant | MODIFIER | Protein coding |
| *Suprailiac* | 6:106945375:T:C | ENSG00000300574 | upstream gene variant | MODIFIER | lncRNA |
| *Suprailiac* | 6:123392972:C:T | TRDN;<br>TRDN-AS1 | intron variant;<br>intron variant, non-coding transcript variant | MODIFIER | Protein coding |
| *Suprailiac* | 10:115835028:C:T | ATRNL1 | intron variant;<br>intron variant, NMD transcript variant | MODIFIER | Protein coding |
| *Suprailiac* | 12:22922089:C:T | LINC02955 | intron variant, non-coding transcript variant | MODIFIER | lncRNA |
| *Suprailiac* | 14:30877806:T:C | COCH;<br>LOC100506071 | intron variant;<br>upstream gene variant;<br>intron variant, NMD transcript variant;<br>intron variant, non-coding transcript variant | MODIFIER | Protein coding |
| *Suprailiac* | 14:55885990:T:A | ENSG00000259868 | intron variant, non-coding transcript variant | MODIFIER | lncRNA |
| *Suprailiac* | 15:43150358:A:G | TMEM62 | intron variant;<br>downstream gene variant;<br>intron variant, NMD transcript variant;<br>intron variant, non-coding transcript variant | MODIFIER | Protein coding |
| *Suprailiac* | 16:81023888:T:G | CENPN;<br>CENPN-AS1;<br>CMC2 | downstream gene variant;<br>intron variant;<br>intron variant, non-coding transcript variant;<br>upstream gene variant;<br>non-coding transcript exon variant | MODIFIER | Protein coding |
| *Suprailiac* | 22:22701401:C:T | IGLV2-23;<br>IGLV3-22;<br>IGLVVI-22-1;<br>LL22NC03-102D1.18 | downstream gene variant;<br>upstream gene variant;<br>intron variant, non-coding transcript variant | MODIFIER | IG-V gene |

#### d) Bayesian fine mapping with number of SNPs in 95% credible set and top SNP in each credible set with annotation

| Trait | Index SNP (Chr:Pos:Ref:Alt) | *Range_cs (kb)* | *SNPs_cs* | *SNPs (pip>0.9)* | *SNPs (pip>0.5)* | *SNPs (pip>0.1)* | *Top_SNP* | *Top_PIP* | *Nearby Genes from Top SNP* | Consequence | Impact | biotype |
|---|---|---|---|---|---|---|---|---|---|---|---|---|
| Suprailiac | 1:94129998:T:G | 8.9 | 8 | 0 | 0 | 6 | 1:94129998:T:G | 0.2291 | - | Intergenic variant | MODIFIER | - |
| Suprailiac | 1:110445953:G:A | 619.2 | 83 | 0 | 0 | 2 | 1:110445953:G:A | 0.4033 | LAMTOR5-AS1 | Downstream gene variant | MODIFIER | lncRNA |
| Suprailiac | 1:167528771:G:A | 845.1 | 50 | 0 | 1 | 1 | 1:167528771:G:A | 0.8870 | CREG1;<br>LOC107985224 | Downstream gene variant | MODIFIER | lncRNA |
| Suprailiac | 2:134079617:GA:G | 329.5 | 12 | 0 | 0 | 3 | 2:134079617:GA:G | 0.2717 | - | Intergenic variant | MODIFIER | - |
| Suprailiac | 2:231000740:C:T | 576.5 | 132 | 0 | 0 | 0 | 2:230999814:A:G | 0.0881 | SPATA3;<br>SPATA3-AS1 | Splice donor region variant, intron variant, non-coding transcript variant; upstream gene variant; intron variant; intron variant, NMD transcript variant; intron variant, non-coding transcript variant | MODIFIER | Protein coding |

| | | | | | | | | | | | |
|---|---|---|---|---|---|---|---|---|---|---|---|
| Suprailiac | 3:51126533:C:A | 995.7 | 508 | 0 | 0 | 0 | 3:51384757:A:G | 0.0184 | DOCK3; MANF | Downstream gene variant; upstream gene variant; non-coding transcript exon variant; intron variant, non-coding transcript variant; splice polypyrimidine tract variant, intron variant, non-coding transcript variant; regulatory region variant | MODIFIER | Protein coding |
| Suprailiac | 6:106945375:T:C | 242.4 | 4 | 1 | 1 | 1 | 6:106945375:T:C | 0.9198 | ENSG00000300574 | Upstream gene variant | MODIFIER | lncRNA |
| Suprailiac | 6:123392972:C:T | 490.2 | 122 | 0 | 0 | 0 | 6:123392972:C:T | 0.0805 | TRDN; TRDN-AS1 | Intron variant; intron variant, non-coding transcript variant | MODIFIER | Protein coding |
| Suprailiac | 10:115835028:C:T | 591.2 | 12 | 0 | 0 | 2 | 10:115835028:C:T | 0.3192 | ATRNL1 | Intron variant; intron variant, NMD transcript variant | MODIFIER | Protein coding |
| Suprailiac | 12:22922089:C:T[#] | - | - | - | - | - | - | - | - | - | - | - |
| Suprailiac | 14:30877806:T:C | 554.5 | 62 | 0 | 1 | 1 | 14:30877806:T:C | 0.5867 | COCH; LOC100506071 | Intron variant; upstream gene variant; intron variant, NMD transcript variant; intron variant, non-coding transcript variant | MODIFIER | Protein coding |
| Suprailiac | 14:55885990:T:A | 618.5 | 119 | 0 | 0 | 5 | 14:55885990:T:A | 0.2272 | ENSG00000259868 | Intron variant, non-coding transcript variant | MODIFIER | lncRNA |
| Suprailiac | 15:43150358:A:G | 437.8 | 7 | 0 | 0 | 3 | 15:43150358:A:G | 0.4350 | TMEM62 | Intron variant; downstream gene variant; intron variant, NMD transcript variant; intron variant, non-coding transcript variant; regulatory region variant | MODIFIER | Protein coding |
| Suprailiac | 16:81023888:T:G | 319.1 | 92 | 0 | 0 | 0 | 16:81023888:T:G | 0.0745 | CENPN; CENPN-AS1; CMC2 | Downstream gene variant; intron variant; intron variant, non-coding transcript variant; upstream gene variant; non-coding transcript exon variant | MODIFIER | Protein coding |
| Suprailiac | 22:22701401:C:T | 220 | 10 | 0 | 0 | 5 | 22:22753688:C:G | 0.2419 | IGLV3-15 | Upstream gene variant; downstream gene variant; regulatory region variant | MODIFIER | IG-V pseudogene |

*a) Signals were selected on conditional p-values (--cojo-slct, --cojo-p 5e-6, --cojo-collinear 0.9). The marginal P (S5a Table) and the joint P (S5b Table) from the final COJO model are both shown. The marginal p values can exceed $5×10^{-6}$ for a signal selected after conditioning (†). The joint p values can slightly exceed it because COJO re-estimates standard errors in the joint model (*).*

*b) Loci at which PAINTOR’s estimate of the prior effect variance was not positive could not be fine-mapped and are listed without credible sets (#).*

### S6 Table: Independently associated loci in meta-analysis of triceps skinfold thickness identified by GCTA-COJO stepwise selection at $p < 5×10^{-6}$

#### a) GWAS Summary

| | ***Meta-analysis of Suprailiac Skinfold thickness (*Total: 4,841, Males: 2,045, Females: 2,796*)*** | | | | | | | | | | | |
|---|---|---|---|---|---|---|---|---|---|---|---|---|
| | | | ***Test Statistics in Meta-analysis*** | | | ***Test Statistics in Males*** | | | ***Test Statistics in Females*** | | | |
| **Trait** | **SNP (Chr:Pos:Ref:Alt)** | **RefA** | **Meta-Freq** | **Meta-Effect (SE)** | **Meta-P** | **Male-Freq** | **Male-Effect (SE)** | **Male-P** | **Fem-Freq** | **Fem-Effect (SE)** | **Fem-P** | **HET_P** |
| Triceps | 3:12758586:C:T | T | 0.1763 | 0.2011 (0.037) | 5.59E-08 | 0.1802 | 0.2547 (0.0544) | 2.89E-06 | 0.1729 | 0.1549 (0.0505) | 2.15E-03 | 1.79E-01 |
| Triceps | 4:120033695:A:T | T | 0.0753 | 0.2495 (0.053) | 2.53E-06 | 0.0736 | 0.2208 (0.0801) | 5.86E-03 | 0.0767 | 0.2719 (0.0707) | 1.21E-04 | 6.33E-01 |
| Triceps | 10:82423627:T:C | C | 0.0163 | -0.5592 (0.1154) | 1.25E-06 | 0.0115 | -0.7649 (0.2009) | 1.41E-04 | 0.0186 | -0.4580 (0.1409) | 1.15E-03 | 2.11E-01 |
| Triceps | 13:45341346:A:C | C | 0.0128 | -0.621 (0.1291) | 1.50E-06 | 0.0132 | -0.9164 (0.1966) | 3.14E-06 | 0.0125 | -0.3971 (0.1712) | 2.03E-02 | 4.64E-02 |
| Triceps | 13:84824496:T:C | C | 0.0527 | -0.3063 (0.0627) | 1.02E-06 | 0.0533 | -0.3462 (0.0900) | 1.19E-04 | 0.0520 | -0.2687 (0.0873) | 2.09E-03 | 5.36E-01 |
| Triceps | 14:97193936:G:C | C | 0.0108 | 0.6328 (0.1367) | 3.70E-06 | 0.0110 | 0.6382 (0.2029) | 1.65E-03 | 0.0106 | 0.6283 (0.1851) | 6.90E-04 | 9.71E-01 |
| Triceps | 15:69279329:C:T | T | 0.1447 | 0.1875 (0.04) | 2.80E-06 | 0.1487 | 0.1922 (0.0592) | 1.16E-03 | 0.1415 | 0.1836 (0.0543) | 7.29E-04 | 9.15E-01 |
| Triceps | 15:97401230:T:C | C | 0.2718 | 0.1448 (0.0316) | 4.70E-06 | 0.2704 | 0.1772 (0.0474) | 1.87E-04 | 0.2729 | 0.1189 (0.0425) | 5.11E-03 | 3.59E-01 |
| Triceps | 16:804689:G:C | C | 0.2503 | -0.1625 (0.0325) | 5.83E-07 | 0.2418 | -0.1258 (0.0494) | 1.09E-02 | 0.2568 | -0.1906 (0.0432) | 1.03E-05 | 3.24E-01 |
| Triceps | 16:55875358:T:A | T | 0.347 | 0.1432 (0.0298) | 1.52E-06 | 0.3511 | 0.1431 (0.0444) | 1.26E-03 | 0.3437 | 0.1433 (0.0402) | 3.60E-04 | 9.97E-01 |
| Triceps | 16:88276977:C:G | G | 0.065 | -0.2761 (0.0563) | 9.44E-07 | 0.0665 | -0.2772 (0.0828) | 8.13E-04 | 0.0637 | -0.2751 (0.0768) | 3.42E-04 | 9.85E-01 |
| Triceps | 20:55364403:C:G | G | 0.019 | 0.4705 (0.1) | 2.56E-06 | 0.0188 | 0.4684 (0.1504) | 1.84E-03 | 0.0191 | 0.4722 0.1340 | 4.24E-04 | 9.85E-01 |

#### b) Conditional and Joint Analysis

| | | | | | ***COJO Analysis*** | | | |
| --- | --- | --- | --- | --- | --- | --- | --- | --- |
| **Trait** | **SNP (Chr:Pos:Ref:Alt)** | **A1** | **Est. Freq** | **Joint beta** | **SE** | **Joint P** | **Est. N** | **LD (r)** |
| Triceps | 3:12758586:C:T | T | 0.1757 | 0.2011 | 0.0371 | 5.99E-08 | 4787 | 0 |
| Triceps | 4:120033695:A:T | T | 0.0754 | 0.2495 | 0.0531 | 2.64E-06 | 4874 | 0 |
| Triceps | 10:82423627:T:C | C | 0.0157 | -0.5592 | 0.1157 | 1.34E-06 | 4461 | 0 |
| Triceps | 13:45341346:A:C | C | 0.0128 | -0.6210 | 0.1294 | 1.60E-06 | 4524 | 0 |
| Triceps | 13:84824496:T:C | C | 0.0525 | -0.3063 | 0.0628 | 1.10E-06 | 4855 | 0 |
| Triceps | 14:97193936:G:C | C | 0.0108 | 0.6328 | 0.1370 | 3.85E-06 | 4775 | 0 |
| Triceps | 15:69279329:C:T | T | 0.1443 | 0.1875 | 0.0401 | 2.91E-06 | 4814 | 0 |
| Triceps | 15:97401230:T:C | C | 0.2719 | 0.1448 | 0.0317 | 4.81E-06 | 4824 | 0 |
| Triceps | 16:804689:G:C | C | 0.2508 | -0.1625 | 0.0326 | 6.11E-07 | 4806 | 0 |
| Triceps | 16:55875358:T:A | T | 0.3473 | 0.1432 | 0.0299 | 1.63E-06 | 4736 | 0 |
| Triceps | 16:88276977:C:G | G | 0.0651 | -0.2761 | 0.0564 | 9.95E-07 | 4947 | 0 |
| Triceps | 20:55364403:C:G | G | 0.0194 | 0.4705 | 0.1002 | 2.66E-06 | 5115 | 0 |

*LD (r): signed correlation between a conditionally independent signal and the next selected signal on the same chromosome (ordered by position), as reported by GCTA-COJO in the LD reference sample. It is 0 for the last signal on a chromosome and for signals more than 10 Mb apart (beyond the COJO window).*

#### c) Index SNPs annotation

| Trait | Index SNP (Chr:Pos:Ref:Alt) | Nearby Gene | Consequence | Impact | biotype |
|---|---|---|---|---|---|
| *Triceps* | 3:12758586:C:T | TMEM40 | intron variant | MODIFIER | Protein coding |
| *Triceps* | 4:120033695:A:T | LOC124900770 | downstream gene variant | MODIFIER | lncRNA |
| *Triceps* | 10:82423627:T:C | NRG3 | intron variant;<br>intron variant, NMD transcript variant;<br>downstream gene variant;<br>intron variant, non-coding transcript variant | MODIFIER | Protein coding |
| *Triceps* | 13:45341346:A:C | TPT1;<br>SNORA31;<br>TPT1-AS1;<br>SNORA31B;<br>LOC124903169 | upstream gene variant;<br>non-coding transcript exon variant;<br>downstream gene variant | MODIFIER | snoRNA |
| *Triceps* | 13:84824496:T:C | | intergenic variant | MODIFIER | - |
| *Triceps* | 14:97193936:G:C | LINC02304 | intron variant, non-coding transcript variant;<br>downstream gene variant | MODIFIER | lncRNA |
| *Triceps* | 15:69279329:C:T | PAQR5-DT | intron variant, non-coding transcript variant;<br>upstream gene variant;<br>downstream gene variant | MODIFIER | lncRNA |
| *Triceps* | 15:97401230:T:C | LINC00923;<br>LINC02253;<br>LINC02254 | intron variant, non-coding transcript variant;<br>downstream gene variant | MODIFIER | lncRNA |
| *Triceps* | 16:804689:G:C | GNG13;<br>CHTF18 | upstream gene variant;<br>downstream gene variant | MODIFIER | Protein coding |
| *Triceps* | 16:55875358:T:A | CES5A | 5’ UTR variant;<br>intron variant;<br>upstream gene variant;<br>intron variant, NMD transcript variant | MODIFIER | Protein coding |
| *Triceps* | 16:88276977:C:G | LINC02182;ZNF469 | intron variant, non-coding transcript variant;<br>intron variant | MODIFIER | lncRNA |
| *Triceps* | 20:55364403:C:G | LINC01440 | intron variant, non-coding transcript variant | MODIFIER | lncRNA |

#### d) Bayesian fine mapping with number of SNPs in 95% credible set and top SNP in each credible set with annotation

| Trait | Index SNP (Chr:Pos:Ref:Alt) | *Range_cs (kb)* | *SNPs_cs* | *SNPs (pip>0.9)* | *SNPs (pip>0.5)* | *SNPs (pip>0.1)* | *Top_SNP* | *Top_PIP* | *Nearby Genes from Top SNP* | Consequence | Impact | biotype |
|---|---|---|---|---|---|---|---|---|---|---|---|---|
| *Triceps* | 3:12758586:C:T | 611.7 | 126 | 0 | 1 | 1 | 3:12758586:C:T | 0.6874 | TMEM40 | intron variant: regulatory region variant | MODIFIER | Protein coding |
| *Triceps* | 4:120033695:A:T | 997.7 | 916 | 0 | 1 | 1 | 4:120033695:A:T | 0.7226 | LOC124900770 | downstream gene variant | MODIFIER | lncRNA |
| *Triceps* | 10:82423627:T:C | 990.3 | 471 | 0 | 0 | 2 | 10:82423627:T:C | 0.4997 | NRG3 | intron variant; intron variant, NMD transcript variant; downstream gene variant; intron variant, non-coding transcript variant | MODIFIER | Protein coding |
| *Triceps* | 13:45341346:A:C | 102.5 | 51 | 0 | 0 | 1 | 13:45341346:A:C | 0.1104 | TPT1; SNORA31; TPT1-AS1; SNORA31B; LOC124903169 | upstream gene variant; non-coding transcript exon variant; downstream gene variant; regulatory region variant | MODIFIER | snoRNA |
| *Triceps* | 13:84824496:T:C | 690.3 | 17 | 0 | 0 | 2 | 13:84824496:T:C | 0.3202 | - | intergenic variant | MODIFIER | - |
| *Triceps* | 14:97193936:G:C | 993.8 | 102 | 0 | 0 | 3 | 14:97193936:G:C | 0.2752 | LINC02304 | intron variant, non-coding transcript variant; downstream gene variant | MODIFIER | lncRNA |
| *Triceps* | 15:69279329:C:T | 848.8 | 215 | 0 | 0 | 1 | 15:69279329:C:T | 0.1928 | PAQR5-DT | intron variant, non-coding transcript variant; upstream gene variant; downstream gene variant | MODIFIER | lncRNA |
| *Triceps* | 15:97401230:T:C | 968.6 | 1013 | 0 | 1 | 1 | 15:97401230:T:C | 0.5662 | LINC00923; LINC02253; LINC02254 | intron variant, non-coding transcript variant; downstream gene variant | MODIFIER | lncRNA |
| *Triceps* | 16:804689:G:C | 314 | 26 | 0 | 0 | 2 | 16:804689:G:C | 0.4202 | GNG13; CHTF18 | upstream gene variant; downstream gene variant; regulatory region variant | MODIFIER | Protein coding |
| *Triceps* | 16:55875358:T:A | 963.6 | 294 | 0 | 1 | 1 | 16:55875358:T:A | 0.7852 | CES5A | 5 prime UTR variant; intron variant: upstream gene variant; intron variant, NMD transcript variant | MODIFIER | protein coding |
| *Triceps* | 16:88276977:C:G | 410.5 | 52 | 0 | 0 | 4 | 16:88282519:C:T | 0.3761 | LINC02182; ZNF469 | intron variant, non-coding transcript variant; intron variant; regulatory region variant | MODIFIER | lncRNA |
| *Triceps* | 20:55364403:C:G | 970.5 | 310 | 0 | 0 | 2 | 20:55364403:C:G | 0.3616 | LINC01440 | intron variant, non-coding transcript variant | MODIFIER | lncRNA |

*a) Signals were selected on conditional p-values (--cojo-slct, --cojo-p 5e-6, --cojo-collinear 0.9). The marginal P (S6a Table) and the joint P (S6b Table) from the final COJO model are both shown. The marginal p values can exceed $5×10^{-6}$ for a signal selected after conditioning (†). The joint p values can slightly exceed it because COJO re-estimates standard errors in the joint model (*).*

*b) Loci at which PAINTOR’s estimate of the prior effect variance was not positive could not be fine-mapped and are listed without credible sets (#).*

### S7 Table: Independently associated loci in sex-stratified analyses of abdominal skinfold thickness identified by GCTA-COJO stepwise selection at $p < 5×10^{-6}$

#### a) GWAS Summary

| Trait | SNP (Chr:Pos:Ref:Alt) | RefA | Meta-FREQ | Meta-EFFECT (SE) | Meta-P | Male-FREQ | Male-EFFECT (SE) | Male-P | Fem-FREQ | Fem-EFFECT (SE) | Fem-P | Het-P |
|---|---|---|---|---|---|---|---|---|---|---|---|---|
| ***Suggestively significant independent SNPs identified from Male-stratified GWAS ( N = 2,042)*** | | | | | | | | | | | | |
| Abdominal | 1:100347352:T:C | T | 0.2708 | -0.1308 (0.0320) | 4.35E-05 | 0.2823 | -0.2203 (0.0480) | 4.52E-06 | 0.2616 | -0.0594 (0.0429) | 1.66E-01 | 1.25E-02 |
| Abdominal | 12:1425065:T:G | G | 0.0708 | 0.2148 (0.0558) | 1.17E-04 | 0.0725 | 0.3877 (0.0836) | 3.49E-06 | 0.0694 | 0.0760 (0.0748) | 3.10E-01 | 5.47E-03 |
| Abdominal | 13:40481795:C:A | A | 0.0775 | 0.2442 (0.0536) | 5.27E-06 | 0.0771 | 0.3745 (0.0811) | 3.88E-06 | 0.0777 | 0.1430 (0.0715) | 4.54E-02 | 3.22E-02 |
| Abdominal | 15:77545511:C:T | T | 0.0185 | 0.4992 (0.1044) | 1.73E-06 | 0.0181 | 0.8017 (0.1608) | 6.14E-07 | 0.0188 | 0.2788 (0.1372) | 4.22E-02 | 1.34E-02 |
| Abdominal | 18:70621235:GT:G | G | 0.0395 | -0.2769 (0.0760) | 2.71E-04 | 0.0367 | -0.5704 (0.1214) | 2.61E-06 | 0.0412 | -0.0873 (0.0975) | 3.71E-01 | 1.92E-03 |
| Abdominal | 20:40068495:A:G | G | 0.1169 | 0.1223 (0.0449) | 6.46E-03 | 0.1163 | 0.3140 (0.0685) | 4.59E-06 | 0.1173 | -0.0221 (0.0595) | 7.10E-01 | 2.12E-04 |
| ***Suggestively significant independent SNPs identified from Female-stratified GWAS ( N = 2,766)*** | | | | | | | | | | | | |
| Abdominal | 3:73108216:G:C | C | 0.1479 | 0.1152 (0.0399) | 3.84E-03 | 0.1420 | -0.0626 (0.0615) | 3.09E-01 | 0.1522 | 0.2442 (0.0524) | 3.09E-06 | 1.45E-04 |
| Abdominal | 10:1538978:G:A | A | 0.0139 | 0.4702 (0.1192) | 8.03E-05 | 0.0147 | 0.0630 (0.1847) | 7.33E-01 | 0.0134 | 0.7612 (0.1561) | 1.09E-06 | 3.89E-03 |
| Abdominal | 10:75923786:T:C | C | 0.2960 | -0.1327 (0.0318) | 2.96E-05 | 0.2943 | -0.0394 (0.0480) | 4.12E-01 | 0.2974 | -0.2055 (0.0424) | 1.25E-06 | 9.51E-03 |
| Abdominal | 10:111292414:A:C | C | 0.2213 | 0.1434 (0.0342) | 2.68E-05 | 0.2243 | 0.0574 (0.0518) | 2.68E-01 | 0.2191 | 0.2093 (0.0454) | 4.01E-06 | 2.75E-02 |
| Abdominal | 12:13732409:A:G | G | 0.0524 | -0.2490 (0.0664) | 1.75E-04 | 0.0531 | -0.0516 (0.0994) | 6.04E-01 | 0.0519 | -0.4074 (0.0891) | 4.80E-06 | 7.69E-03 |
| Abdominal | 13:60233805:G:T | T | 0.0350 | -0.2671 (0.0815) | 1.06E-03 | 0.0367 | 0.0108 (0.1164) | 9.26E-01 | 0.0333 | -0.5349 (0.1143) | 2.84E-06 | 8.19E-04 |
| Abdominal | 16:55146208:CTCT:C | C | 0.0172 | 0.3889 (0.1125) | 5.48E-04 | 0.0152 | -0.0663 (0.1855) | 7.21E-01 | 0.0184 | 0.6538 (0.1415) | 3.85E-06 | 2.03E-03 |
| Abdominal | 16:80512286:T:C | T | 0.1872 | 0.1406 (0.0371) | 1.53E-04 | 0.1895 | 0.0285 (0.0560) | 6.11E-01 | 0.1855 | 0.2285 (0.0496) | 4.08E-06 | 7.51E-03 |
| Abdominal | 17:35353788:G:A | G | 0.0792 | -0.2129 (0.0546) | 9.73E-05 | 0.0757 | -0.0444 (0.0835) | 5.95E-01 | 0.0819 | -0.3389 (0.0722) | 2.69E-06 | 7.63E-03 |

| | | | | | | | | | | | | |
|---|---|---|---|---|---|---|---|---|---|---|---|---|
| Abdominal | 18:78291172:A:T | A | 0.3346 | 0.0945 (0.0303) | 1.83E-03 | 0.3274 | -0.0378 (0.0463) | 4.14E-01 | 0.3400 | 0.1940 (0.0401) | 1.34E-06 | 1.54E-04 |
| Abdominal | 19:5155362:T:C | T | 0.1330 | -0.1239 (0.0430) | 3.96E-03 | 0.1366 | 0.0452 (0.0635) | 4.76E-01 | 0.1300 | -0.2674 (0.0585) | 4.79E-06 | 2.92E-04 |

#### b) Conditional and Joint Analysis

| | ***COJO Analysis*** | | | | | | | |
|---|---|---|---|---|---|---|---|---|
| ***Trait*** | **SNP (Chr:Pos:Ref:Alt)** | **A1** | **Est. Freq** | **Joint beta** | **SE** | **Joint P** | **Est. N** | **LD (r)** |
| ***Suggestively significant independent SNPs identified from Male-stratified GWAS (N = 2,042)*** | | | | | | | | |
| Abdominal | 1:100347352:T:C | T | 0.2827 | -0.2203 | 0.0483 | 5.02E-06* | 2072 | 0 |
| Abdominal | 12:1425065:T:G | G | 0.0727 | 0.3877 | 0.0840 | 3.90E-06 | 2063 | 0 |
| Abdominal | 13:40481795:C:A | A | 0.0766 | 0.3745 | 0.0815 | 4.32E-06 | 2068 | 0 |
| Abdominal | 15:77545511:C:T | T | 0.0179 | 0.8017 | 0.1617 | 7.10E-07 | 2103 | 0 |
| Abdominal | 18:70621235:GT:G | G | 0.0369 | -0.5704 | 0.1221 | 2.97E-06 | 1855 | 0 |
| Abdominal | 20:40068495:A:G | G | 0.1154 | 0.3140 | 0.0689 | 5.11E-06* | 2007 | 0 |
| ***Suggestively significant independent SNPs identified from Female-stratified GWAS (N = 2,766)*** | | | | | | | | |
| Abdominal | 3:73108216:G:C | C | 0.1521 | 0.2442 | 0.0525 | 3.35E-06 | 2861 | 0 |
| Abdominal | 10:1538978:G:A | A | 0.0132 | 0.7612 | 0.1567 | 1.19E-06 | 3145 | 0 |
| Abdominal | 10:75923786:T:C | C | 0.2979 | -0.2055 | 0.0426 | 1.38E-06 | 2691 | 0 |
| Abdominal | 10:111292414:A:C | C | 0.2201 | 0.2093 | 0.0456 | 4.33E-06 | 2870 | 0 |
| Abdominal | 12:13732409:A:G | G | 0.0516 | -0.4074 | 0.0894 | 5.22E-06* | 2590 | 0 |
| Abdominal | 13:60233805:G:T | T | 0.0328 | -0.5350 | 0.1148 | 3.14E-06 | 2406 | 0 |
| Abdominal | 16:55146208:CTCT:C | C | 0.0183 | 0.6538 | 0.1421 | 4.18E-06 | 2790 | 0 |
| Abdominal | 16:80512286:T:C | T | 0.1854 | 0.2285 | 0.0498 | 4.43E-06 | 2722 | 0 |
| Abdominal | 17:35353788:G:A | G | 0.0819 | -0.3389 | 0.0725 | 2.95E-06 | 2577 | 0 |
| Abdominal | 18:78291172:A:T | A | 0.3415 | 0.1940 | 0.0403 | 1.47E-06 | 2797 | 0 |
| Abdominal | 19:5155362:T:C | T | 0.1302 | -0.2674 | 0.0587 | 5.20E-06* | 2616 | 0 |

*LD (r): signed correlation between a conditionally independent signal and the next selected signal on the same chromosome (ordered by position), as reported by GCTA-COJO in the LD reference sample. It is 0 for the last signal on a chromosome and for signals more than 10 Mb apart (beyond the COJO window).*

#### c) Index SNPs annotation

| Trait | *Index SNP (Chr:Pos:Ref:Alt)* | *Nearby Gene* | *Consequence* | *Impact* | *biotype* |
| --- | --- | --- | --- | --- | --- |
| ***Suggestively significant independent SNPs identified from Male-stratified GWAS (N = 2,042)*** | | | | | |
| Abdominal | 1:100347352:T:C | CDC14A | downstream gene variant;<br>intron variant;<br>upstream gene variant;<br>intron variant, NMD transcript variant;<br>intron variant, non-coding transcript variant | MODIFIER | lncRNA |
| Abdominal | 12:1425065:T:G | ERC1 | intron variant, NMD transcript variant;<br>intron variant;<br>intron variant, non-coding transcript variant | MODIFIER | protein coding |
| Abdominal | 13:40481795:C:A | LINC00598 | upstream gene variant;<br>intron variant, non-coding transcript variant | MODIFIER | lncRNA |
| Abdominal | 15:77545511:C:T | ENSG00000259420 | intron variant, non-coding transcript variant | MODIFIER | lncRNA |
| Abdominal | 18:70621235:GT:G | ENSG00000297062 | intron variant, non-coding transcript variant | MODIFIER | lncRNA |
| Abdominal | 20:40068495:A:G | - | intergenic variant | MODIFIER | - |
| ***Suggestively significant independent SNPs identified from Female-stratified GWAS (N = 2,766)*** | | | | | |
| Abdominal | 3:73108216:G:C | RNU2-64P;<br>LOC107986098 | upstream gene variant;<br>intron variant, non-coding transcript variant | MODIFIER | snRNA |
| Abdominal | 10:1538978:G:A | ADARB2-AS1;<br>ADARB2 | downstream gene variant;<br>intron variant;<br>intron variant, non -coding transcript variant | MODIFIER | protein coding |
| Abdominal | 10:75923786:T:C | LRMDA | intron variant;<br>intron variant, non-coding transcript variant | MODIFIER | protein coding |
| Abdominal | 10:111292414:A:C | - | intergenic variant | MODIFIER | - |
| Abdominal | 12:13732409:A:G | GRIN2B | intron variant;<br>intron variant, NMD transcript variant | MODIFIER | protein coding |
| Abdominal | 13:60233805:G:T | LINC00434 | intron variant, non-coding transcript variant | MODIFIER | lncRNA |
| Abdominal | 16:55146208:CTCT:C | - | intergenic variant | MODIFIER | - |
| Abdominal | 16:80512286:T:C | DYNLRB2-AS1 | intron variant, non-coding transcript variant;<br>downstream gene variant | MODIFIER | lncRNA |
| Abdominal | 17:35353788:G:A | SLFN11 | synonymous variant;<br>upstream gene variant | LOW | protein coding |
| Abdominal | 18:78291172:A:T | - | intergenic variant | MODIFIER | - |
| Abdominal | 19:5155362:T:C | KDM4B;<br>PTPRS | downstream gene variant | MODIFIER | protein coding |

#### d) Bayesian fine mapping with number of SNPs in 95% credible set and top SNP in each credible set with annotation

| Trait | *Index SNP* | *Range_cs (kb)* | *SNPs_cs* | *SNPs (pip> 0.9)* | *SNPs (pip> 0.5)* | *SNPs (pip> 0.1)* | *Top_SNP* | *Top_PIP* | *Nearby Genes from Top SNP* | *Consequence* | *Impact* | *biotype* |
|---|---|---|---|---|---|---|---|---|---|---|---|---|
| ***Suggestively significant independent SNPs identified from Male-stratified GWAS (N = 2,042)*** | | | | | | | | | | | | |
| Abdominal | 1:100347352:T:C | 998.7 | 1038 | 0 | 0 | 1 | 1:100347352:T:C | 0.2290 | CDC14A | downstream gene variant; intron variant; upstream gene variant; intron variant, NMD transcript variant; intron variant, non-coding transcript variant | MODIFIER | lncRNA |
| Abdominal | 12:1425065:T:G | 991.6 | 445 | 0 | 0 | 1 | 12:1425065:T:G | 0.2610 | ERC1 | intron variant, NMD transcript variant; intron variant; intron variant, non-coding transcript variant | MODIFIER | Protein coding |
| Abdominal | 13:40481795:C:A | 957.9 | 1033 | 0 | 0 | 2 | 13:40481795:C:A | 0.2524 | LINC00598 | upstream gene variant; intron variant, non-coding transcript variant | MODIFIER | lncRNA |
| Abdominal | 15:77545511:C:T | 482.7 | 29 | 0 | 1 | 2 | 15:77545511:C:T | 0.5861 | ENSG00000259420 | intron variant, non-coding transcript variant | MODIFIER | lncRNA |
| Abdominal | 18:70621235:GT:G | 466.2 | 76 | 0 | 0 | 0 | 18:70621235:GT:G | 0.0570 | ENSG00000297062 | intron variant, non-coding transcript variant | MODIFIER | lncRNA |
| Abdominal | 20:40068495:A:G | 986.8 | 463 | 0 | 0 | 2 | 20:40068495:A:G | 0.3106 | - | intergenic variant | MODIFIER | - |
| ***Suggestively significant independent SNPs identified from Female-stratified GWAS (N = 2,766)*** | | | | | | | | | | | | |
| Abdominal | 3:73108216:G:C[#] | - | - | - | - | - | - | - | - | - | - | - |
| Abdominal | 10:1538978:G:A[#] | - | - | - | - | - | - | - | - | - | - | - |
| Abdominal | 10:75923786:T:C | 986.2 | 385 | 0 | 1 | 1 | 10:75923786:T:C | 0.6778 | LRMDA | intron variant; intron variant, non-coding transcript variant | MODIFIER | Protein coding |
| Abdominal | 10:111292414:A:C | 972.2 | 359 | 0 | 0 | 3 | 10:111292414:A:C | 0.1699 | - | intergenic variant | MODIFIER | - |
| Abdominal | 12:13732409:A:G | 688.2 | 272 | 0 | 0 | 0 | 12:13732409:A:G | 0.0465 | GRIN2B | intron variant; intron variant, NMD transcript variant | MODIFIER | Protein coding |
| Abdominal | 13:60233805:G:T | 886.7 | 39 | 0 | 0 | 2 | 13:60233805:G:T | 0.3677 | LINC00434 | intron variant, non-coding transcript variant | MODIFIER | lncRNA |
| Abdominal | 16:55146208:CTCT:C | 999.2 | 768 | 0 | 0 | 2 | 16:55146208:CTCT:C | 0.4127 | - | intergenic variant | MODIFIER | - |
| Abdominal | 16:80512286:T:C | 991.7 | 1204 | 0 | 0 | 1 | 16:80512286:T:C | 0.4153 | DYNLRB2-AS1 | intron variant, non-coding transcript variant; downstream gene variant | MODIFIER | lncRNA |
| Abdominal | 17:35353788:G:A | 999 | 1486 | 0 | 0 | 1 | 17:35353788:G:A | 0.4903 | SLFN11 | synonymous variant; upstream gene variant | LOW | Protein coding |
| Abdominal | 18:78291172:A:T | 999.6 | 443 | 0 | 1 | 1 | 18:78291172:A:T | 0.6169 | - | intergenic variant | MODIFIER | - |
| Abdominal | 19:5155362:T:C | 998.6 | 1053 | 0 | 0 | 1 | 19:5155362:T:C | 0.2868 | KDM4B; PTPRS | downstream gene variant | MODIFIER | Protein coding |

*a) Signals were selected on conditional p-values (--cojo-slct, --cojo-p 5e-6, --cojo-collinear 0.9). The marginal P (S7a Table) and the joint P (S7b Table) from the final COJO model are both shown. The marginal p values can exceed $5×10^{-6}$ for a signal selected after conditioning (†). The joint p values can slightly exceed it because COJO re-estimates standard errors in the joint model (*).*

*b) Loci at which PAINTOR’s estimate of the prior effect variance was not positive could not be fine-mapped and are listed without credible sets (#).*

### S8 Table: Independently associated loci in sex-stratified analyses of forearm skinfold thickness identified by GCTA-COJO stepwise selection at $p < 5×10^{-6}$

#### a) GWAS Summary

| Trait | SNP (Chr:Pos:Ref:Alt) | RefA | Meta-FREQ | Meta-EFFECT (SE) | Meta-P | Male-FREQ | Male-EFFECT (SE) | Male-P | Fem-FREQ | Fem-EFFECT (SE) | Fem-P | Het-P |
|---|---|---|---|---|---|---|---|---|---|---|---|---|
| ***Suggestively significant independent SNPs identified from Male-stratified GWAS (N = 2,041)*** | | | | | | | | | | | | |
| Forearm | 4:83489669:A:C | C | 0.0142 | 0.2743 (0.1032) | 7.84E-03 | 0.0135 | 0.7162 (0.1533) | 2.99E-06 | 0.0148 | -0.0914 (0.1395) | 5.12E-01 | 9.76E-05 |
| Forearm | 14:80684893:G:A | G | 0.2126 | 0.1006 (0.0299) | 7.67E-04 | 0.2180 | 0.1973 (0.0430) | 4.55E-06 | 0.2074 | 0.0103 (0.0416) | 8.04E-01 | 1.79E-03 |
| Forearm | 19:56626911:A:G | G | 0.0183 | -0.2530 (0.0929) | 6.44E-03 | 0.0169 | -0.6392 (0.1392) | 4.40E-06 | 0.0195 | 0.0565 (0.1246) | 6.50E-01 | 1.96E-04 |
| ***Suggestively significant independent SNPs identified from Male-stratified GWAS (N = 2,796)*** | | | | | | | | | | | | |
| Forearm | 3:12441019:G:T | T | 0.1497 | 0.2564 (0.0345) | 1.04E-13 | 0.1561 | 0.1220 (0.0488) | 1.25E-02 | 0.1434 | 0.3906 (0.0487) | 1.12E-15 | 9.83E-05 |
| Forearm | 3:31188713:C:A | A | 0.2207 | 0.1402 (0.0299) | 2.79E-06 | 0.2195 | 0.0808 (0.0439) | 6.55E-02 | 0.2217 | 0.1916 (0.0409) | 2.76E-06 | 6.48E-02 |
| Forearm | 4:98956251:T:G | T | 0.3254 | -0.0963 (0.0265) | 2.78E-04 | 0.3349 | -0.0101 (0.0377) | 7.88E-01 | 0.3162 | -0.1806 (0.0373) | 1.25E-06 | 1.30E-03 |
| Forearm | 4:152011111:A:G | A | 0.0922 | 0.1483 (0.0428) | 5.35E-04 | 0.0985 | 0.0037 (0.0602) | 9.51E-01 | 0.0858 | 0.2966 (0.0609) | 1.14E-06 | 6.27E-04 |
| Forearm | 9:125446648:A:C | A | 0.3563 | 0.0942 (0.0257) | 2.49E-04 | 0.3579 | -0.0070 (0.0372) | 8.51E-01 | 0.3548 | 0.1865 (0.0356) | 1.56E-07 | 1.71E-04 |
| Forearm | 12:48546598:C:T | T | 0.4262 | 0.1023 (0.0243) | 2.54E-05 | 0.4280 | 0.0428 (0.0356) | 2.30E-01 | 0.4247 | 0.1539 (0.0332) | 3.54E-06 | 2.25E-02 |
| Forearm | 14:48922666:A:G | G | 0.0286 | 0.2242 (0.0743) | 2.54E-03 | 0.0257 | -0.0870 (0.1112) | 4.34E-01 | 0.0309 | 0.4747 (0.0998) | 1.96E-06 | 1.70E-04 |
| Forearm | 17:7554474:T:C | C | 0.1140 | 0.1218 (0.0390) | 1.77E-03 | 0.1134 | -0.0321 (0.0566) | 5.71E-01 | 0.1144 | 0.2603 (0.0537) | 1.25E-06 | 1.79E-04 |
| Forearm | 17:50560158:C:T | T | 0.1852 | 0.2569 (0.0316) | 4.56E-16 | 0.1788 | 0.1571 (0.0466) | 7.42E-04 | 0.1906 | 0.3424 (0.0431) | 1.95E-15 | 3.52E-03 |
| Forearm | 20:61233003:A:G | G | 0.1522 | -0.1205 (0.0341) | 4.04E-04 | 0.1529 | -0.0129 (0.0487) | 7.92E-01 | 0.1515 | -0.2235 (0.0477) | 2.74E-06 | 2.00E-03 |
| Forearm | 22:45219893:G:T | G | 0.1690 | 0.1289 (0.0335) | 1.20E-04 | 0.1651 | 0.0127 (0.0480) | 7.92E-01 | 0.1727 | 0.2393 (0.0468) | 3.15E-07 | 7.24E-04 |

#### b) Conditional and Joint Analysis

| | ***COJO Analysis*** | | | | | | | |
|---|---|---|---|---|---|---|---|---|
| ***Trait*** | **SNP (Chr:Pos:Ref:Alt)** | **A1** | **Est. Freq** | **Joint beta** | **SE** | **Joint P** | **Est. N** | **LD (r)** |
| ***Suggestively significant independent SNPs identified from Male-stratified GWAS (N = 2,041)*** | | | | | | | | |
| Forearm | 4:83489669:A:C | C | 0.0133 | 0.7162 | 0.1541 | 3.35E-06 | 2047 | 0 |
| Forearm | 14:80684893:G:A | G | 0.2182 | 0.1973 | 0.0432 | 5.07E-06[*] | 2027 | 0 |
| Forearm | 19:56626911:A:G | G | 0.0167 | -0.6392 | 0.1399 | 4.91E-06 | 1986 | 0 |
| ***Suggestively significant independent SNPs identified from Male-stratified GWAS (N = 2,796)*** | | | | | | | | |
| Forearm | 3:12441019:G:T | T | 0.1433 | 0.3906 | 0.0493 | 2.34E-15 | 2726 | 0 |
| Forearm | 3:31188713:C:A | A | 0.2219 | 0.1916 | 0.0410 | 3.00E-06 | 2804 | 0 |
| Forearm | 4:98956251:T:G | T | 0.3162 | -0.1806 | 0.0374 | 1.39E-06 | 2691 | 0 |
| Forearm | 4:152011111:A:G | A | 0.0856 | 0.2966 | 0.0612 | 1.26E-06 | 2771 | 0 |
| Forearm | 9:125446648:A:C | A | 0.3543 | 0.1865 | 0.0357 | 1.78E-07 | 2787 | 0 |
| Forearm | 12:48546598:C:T | T | 0.4250 | 0.1539 | 0.0333 | 3.82E-06 | 3003 | 0 |
| Forearm | 14:48922666:A:G | G | 0.0308 | 0.4747 | 0.1002 | 2.15E-06 | 2706 | 0 |
| Forearm | 17:7554474:T:C | C | 0.1149 | 0.2603 | 0.0539 | 1.38E-06 | 2764 | 0 |
| Forearm | 17:50560158:C:T | T | 0.1903 | 0.3424 | 0.0436 | 3.93E-15 | 2780 | 0 |
| Forearm | 20:61233003:A:G | G | 0.1514 | -0.2235 | 0.0478 | 2.99E-06 | 2767 | 0 |
| Forearm | 22:45219893:G:T | G | 0.1722 | 0.2393 | 0.0470 | 3.59E-07 | 2576 | 0 |

*LD (r): signed correlation between a conditionally independent signal and the next selected signal on the same chromosome (ordered by position), as reported by GCTA-COJO in the LD reference sample. It is 0 for the last signal on a chromosome and for signals more than 10 Mb apart (beyond the COJO window).*

#### c) Index SNPs annotation

| **Trait** | ***Index SNP (Chr:Pos:Ref:Alt)*** | ***Nearby Gene*** | ***Consequence*** | ***Impact*** | ***biotype*** |
| --- | --- | --- | --- | --- | --- |
| ***Suggestively significant independent SNPs identified from Male-stratified GWAS (N = 2,041)*** | | | | | |
| Forearm | 4:83489669:A:C | ABRAXAS1 | upstream gene variant;<br>intron variant | MODIFIER | Protein coding |
| Forearm | 14:80684893:G:A | CEP128 | intron variant;<br>intron variant, NMD transcript variant;<br>intron variant, non-coding transcript variant | MODIFIER | Protein coding |
| Forearm | 19:56626911:A:G | ZNF71;<br>ZNF71-SMIM17 | downstream gene variant;<br>intron variant, non-coding transcript variant | MODIFIER | Protein coding |
| ***Suggestively significant independent SNPs identified from Female-stratified GWAS (N = 2,796)*** | | | | | |
| *Forearm* | 3:12441019:G:T | ENSG00000296333 | upstream gene variant | MODIFIER | lncRNA |
| *Forearm* | 3:31188713:C:A | ENSG00000297141 | intron variant, non-coding transcript variant | MODIFIER | lncRNA |
| *Forearm* | 4:98956251:T:G | FAM177A1P1 | Non-coding transcript exon variant;<br>intron variant, non-coding transcript variant;<br>upstream gene variant | MODIFIER | Processed pseudogene |
| *Forearm* | 4:152011111:A:G | ENSG00000286720 | upstream gene variant;<br>intron variant, non-coding transcript variant | MODIFIER | lncRNA |
| *Forearm* | 9:125446648:A:C | MAPKAP1 | intron variant;<br>intron variant, non-coding transcript variant;<br>intron variant, NMD transcript variant | MODIFIER | Protein coding |
| *Forearm* | 12:48546598:C:T | - | intergenic variant | MODIFIER | - |
| *Forearm* | 14:48922666:A:G | LOC105378178 | intron variant, non-coding transcript variant | MODIFIER | lncRNA |
| *Forearm* | 17:7554474:T:C | TNFSF12;<br>TNFSF13;<br>TNFSF12-TNFSF13 | intron variant;<br>intron variant, NMD transcript variant;<br>upstream gene variant;<br>intron variant, non-coding transcript variant;<br>downstream gene variant | MODIFIER | Protein coding |
| *Forearm* | 17:50560158:C:T | SPATA20;<br>CACNA1G;<br>CACNA1G-AS1 | downstream gene variant;<br>upstream gene variant;<br>intron variant, non-coding transcript variant | MODIFIER | Protein coding |
| *Forearm* | 20:61233003:A:G | ENSG00000293822 | intron variant, non-coding transcript variant;<br>upstream gene variant | MODIFIER | lncRNA |
| *Forearm* | 22:45219893:G:T | KIAA0930 | intron variant;<br>intron variant, NMD transcript variant;<br>intron variant, non-coding transcript variant | MODIFIER | Protein coding |

#### d) Bayesian fine mapping with number of SNPs in 95% credible set and top SNP in each credible set with annotation

| Trait | Index SNP (Chr:Pos:Ref:Alt) | Range_cs (kb) | SNPs_cs | SNPs (pip>0.9) | SNPs (pip>0.5) | SNPs (pip>0.1) | Top_SNP | Top_PIP | Nearby Genes from Top SNP | Consequence | Impact | biotype |
|---|---|---|---|---|---|---|---|---|---|---|---|---|
| ***Suggestively significant independent SNPs identified from GWAS in Male-stratified GWAS (N = 2,041)*** | | | | | | | | | | | | |
| *Forearm* | 4:83489669:A:C[#] | - | - | - | - | - | - | - | - | - | - | - |
| *Forearm* | 14:80684893:G:A | 511.7 | 233 | 0 | 0 | 0 | 14:80684893:G:A | 0.0617 | CEP128 | Intron variant; intron variant, NMD transcript variant; intron variant non-coding transcript variant | MODIFIER | Protein coding |
| *Forearm* | 19:56626911:A:G | 999 | 1247 | 0 | 1 | 2 | 19:56626911:A:G | 0.6464 | ZNF71; ZNF71-SMIM17 | Downstream gene variant; intron variant, non-coding transcript variant | MODIFIER | Protein coding |
| ***Suggestively significant independent SNPs identified from Female-stratified GWAS (N = 2,796)*** | | | | | | | | | | | | |
| Forearm | 3:12441019:G:T | 149 | 5 | 0 | 1 | 1 | 3:12441019:G:T | 0.7867 | ENSG00000296333 | upstream gene variant; regulatory region variant | MODIFIER | lncRNA |
| Forearm | 3:31188713:C:A[#] | - | - | - | - | - | - | - | - | - | - | - |
| Forearm | 4:98956251:T:G | 969.7 | 372 | 0 | 1 | 1 | 4:98956251:T:G | 0.7561 | FAM177A1P1 | Non-coding transcript exon variant; intron variant, non-coding transcript variant; upstream gene variant | MODIFIER | Processed pseudogene |
| Forearm | 4:152011111:A:G | 267.8 | 60 | 0 | 0 | 4 | 4:152011111:A:G | 0.3558 | ENSG00000286720 | upstream gene variant; intron variant, non-coding transcript variant | MODIFIER | lncRNA |
| Forearm | 9:125446648:A:C | 272.1 | 71 | 0 | 0 | 2 | 9:125446648:A:C | 0.4747 | MAPKAP1 | intron variant; intron variant, non-coding transcript variant; intron variant, NMD transcript variant; regulatory region variant | MODIFIER | Protein coding |
| Forearm | 12:48546598:C:T | 480.5 | 92 | 0 | 0 | 3 | 12:48546598:C:T | 0.1524 | - | intergenic variant | MODIFIER | - |
| Forearm | 14:48922666:A:G[#] | - | - | - | - | - | - | - | - | - | - | - |
| Forearm | 17:7554474:T:C | 992.5 | 133 | 0 | 0 | 2 | 17:7554474:T:C | 0.3927 | TNFSF12; TNFSF13; TNFSF12-TNFSF13 | intron variant; intron variant, NMD transcript variant; upstream gene variant; intron variant, non-coding transcript variant; downstream gene variant | MODIFIER | Protein coding |
| Forearm | 17:50560158:C:T | 19.2 | 10 | 0 | 0 | 3 | 17:50550799:A:G | 0.4291 | SPATA20 | missense variant; downstream gene variant; non-coding transcript exon variant; 3 prime UTR variant, NMD transcript variant; missense variant, NMD transcript variant | MODERATE | Protein coding |
| Forearm | 20:61233003:A:G | 999.8 | 787 | 0 | 0 | 2 | 20:61233003:A:G | 0.3429 | ENSG00000293822 | intron variant, non-coding transcript variant; upstream gene variant | MODIFIER | lncRNA |
| Forearm | 22:45219893:G:T | 394.2 | 55 | 0 | 0 | 2 | 22:45219893:G:T | 0.2186 | KIAA0930 | intron variant; intron variant, NMD transcript variant; intron variant, non-coding transcript variant | MODIFIER | Protein coding |

*a) Signals were selected on conditional p-values (--cojo-slct, --cojo-p 5e-6, --cojo-collinear 0.9). The marginal P (S8a Table) and the joint P (S8b Table) from the final COJO model are both shown. The marginal p values can exceed $5×10^{-6}$ for a signal selected after conditioning (†). The joint p values can slightly exceed it because COJO re-estimates standard errors in the joint model (*).*

*b) Loci at which PAINTOR’s estimate of the prior effect variance was not positive could not be fine-mapped and are listed without credible sets (#).*

### S9 Table: Independently associated loci in sex-stratified analyses of subscapular skinfold thickness identified by GCTA-COJO stepwise selection at $p < 5×10^{-6}$

#### a) GWAS Summary

| Trait | SNP (Chr:Pos:Ref:Alt) | RefA | Meta-FREQ | Meta-EFFECT (SE) | Meta-P | Male-FREQ | Male-EFFECT (SE) | Male-P | Fem-FREQ | Fem-EFFECT (SE) | Fem-P | Het-P |
|---|---|---|---|---|---|---|---|---|---|---|---|---|
| ***Suggestively significant independent SNPs identified from Male-stratified GWAS (N = 2,042)*** | | | | | | | | | | | | |
| *Subscapular* | 1:43990199:T:C | C | 0.1680 | 0.1212 (0.0385) | 1.66E-03 | 0.1663 | 0.2719 (0.0578) | 2.53E-06 | 0.1695 | 0.0004 (0.0517) | 9.93E-01 | 4.65E-04 |
| *Subscapular* | 1:102325728:A:C | C | 0.0913 | 0.1695 (0.0494) | 6.08E-04 | 0.0867 | 0.3405 (0.0739) | 4.06E-06 | 0.0951 | 0.0309 (0.0665) | 6.42E-01 | 1.84E-03 |
| *Subscapular* | 2:197353811:C:G | G | 0.4081 | -0.0811 (0.0287) | 4.64E-03 | 0.4089 | -0.2061 (0.0426) | 1.34E-06 | 0.4074 | 0.0218 (0.0387) | 5.73E-01 | 7.56E-05 |
| *Subscapular* | 6:63574674:AG:A | A | 0.0272 | 0.3420 (0.0867) | 7.98E-05 | 0.0282 | 0.6151 (0.1265) | 1.15E-06 | 0.0264 | 0.0998 (0.1191) | 4.02E-01 | 3.01E-03 |
| *Subscapular* | 7:72489556:C:CA | C | 0.1344 | 0.1477 (0.0420) | 4.41E-04 | 0.1352 | 0.3082 (0.0625) | 8.10E-07 | 0.1337 | 0.0152 (0.0568) | 7.89E-01 | 5.17E-04 |
| *Subscapular* | 8:127471690:C:T | T | 0.2073 | 0.1558 (0.0353) | 1.03E-05 | 0.2103 | 0.2417 (0.0518) | 3.11E-06 | 0.2047 | 0.0814 (0.0483) | 9.19E-02 | 2.36E-02 |
| *Subscapular* | 9:6637267:G:A | A | 0.0415 | 0.1907 (0.0708) | 7.12E-03 | 0.0451 | 0.4748 (0.1007) | 2.43E-06 | 0.0381 | -0.0875 (0.0996) | 3.80E-01 | 7.23E-05 |
| *Subscapular* | 13:49535011:G:GTGAC | GTGAC | 0.3438 | -0.0918 (0.0303) | 2.50E-03 | 0.3362 | -0.2233 (0.0453) | 8.04E-07 | 0.3499 | 0.0157 (0.0409) | 7.01E-01 | 8.92E-05 |
| *Subscapular* | 14:38129851:G:A | A | 0.0150 | 0.3376 (0.1174) | 4.02E-03 | 0.0122 | 0.9533 (0.1871) | 3.48E-07 | 0.0167 | -0.0619 (0.1507) | 6.81E-01 | 2.38E-05 |
| *Subscapular* | 14:55752672:G:C | C | 0.0411 | 0.2784 (0.0715) | 9.89E-05 | 0.0446 | 0.5097 (0.1027) | 6.94E-07 | 0.0377 | 0.0607 (0.0996) | 5.42E-01 | 1.70E-03 |
| *Subscapular* | 19:42542022:T:C | C | 0.3790 | 0.1091 (0.0303) | 3.17E-04 | 0.3822 | 0.2250 (0.0448) | 5.20E-07 | 0.3763 | 0.0117 (0.0411) | 7.77E-01 | 4.53E-04 |
| *Subscapular* | 21:17355264:T:C | C | 0.1912 | 0.0550 (0.0358) | 1.25E-01 | 0.1868 | 0.2462 (0.0538) | 4.82E-06 | 0.1946 | -0.0972 (0.0480) | 4.29E-02 | 1.94E-06 |
| ***Suggestively significant independent SNPs identified from Female-stratified GWAS (N = 2,782)*** | | | | | | | | | | | | |
| *Subscapular* | 1:232482797:G:A | A | 0.0733 | -0.1503 (0.0550) | 6.25E-03 | 0.0730 | 0.0858 (0.0814) | 2.92E-01 | 0.0735 | -0.3481 (0.0745) | 3.01E-06 | 8.49E-05 |
| *Subscapular* | 3:83753675:A:G | G | 0.1031 | -0.1207 (0.0474) | 1.09E-02 | 0.1053 | 0.0888 (0.0687) | 1.96E-01 | 0.1012 | -0.3115 (0.0656) | 2.01E-06 | 2.48E-05 |
| *Subscapular* | 5:18788713:C:T | T | 0.0314 | 0.4426 (0.0809) | 4.40E-08 | 0.0331 | 0.3198 (0.1175) | 6.48E-03 | 0.0298 | 0.5531 (0.1114) | 6.96E-07 | 1.50E-01 |

| | | | | | | | | | | | | |
|---|---|---|---|---|---|---|---|---|---|---|---|---|
| *Subscapular* | 5:165568334:T:C | C | 0.0468 | 0.2249<br>(0.0681) | 9.63E-04 | 0.0485 | -0.0473<br>(0.1005) | 6.38E-01 | 0.0453 | 0.4562<br>(0.0926) | 8.48E-07 | 2.30E-04 |
| *Subscapular* | 7:95404139:T:C | C | 0.0332 | 0.2601<br>(0.0796) | 1.09E-03 | 0.0348 | -0.0354<br>(0.1173) | 7.63E-01 | 0.0318 | 0.5128<br>(0.1084) | 2.25E-06 | 5.98E-04 |
| *Subscapular* | 8:17637344:T:C | T | 0.4621 | 0.0875<br>(0.0284) | 2.05E-03 | 0.4655 | -0.0264<br>(0.0422) | 5.31E-01 | 0.4594 | 0.1813<br>(0.0383) | 2.24E-06 | 2.71E-04 |
| *Subscapular* | 9:4408185:C:T | T | 0.0457 | -0.2825<br>(0.0687) | 3.88E-05 | 0.0387 | -0.0803<br>(0.1086) | 4.60E-01 | 0.0503 | -0.4171<br>(0.0886) | 2.51E-06 | 1.63E-02 |
| *Subscapular* | 13:103333368:A:G | G | 0.0131 | -0.4911<br>(0.1252) | 8.74E-05 | 0.0135 | -0.1525<br>(0.1763) | 3.87E-01 | 0.0128 | -0.8358<br>(0.1778) | 2.60E-06 | 6.36E-03 |
| *Subscapular* | 14:52274879:G:A | A | 0.0211 | 0.2157<br>(0.0985) | 2.85E-02 | 0.0225 | -0.2431<br>(0.1439) | 9.11E-02 | 0.0198 | 0.6200<br>(0.1351) | 4.43E-06 | 1.23E-05 |
| *Subscapular* | 20:58467937:C:T | T | 0.0875 | 0.2169<br>(0.0503) | 1.64E-05 | 0.0857 | 0.0948<br>(0.0764) | 2.14E-01 | 0.0890 | 0.3106<br>(0.0669) | 3.47E-06 | 3.36E-02 |
| *Subscapular* | 20:61445418:C:T | T | 0.0742 | 0.2004<br>(0.0541) | 2.10E-04 | 0.0762 | 0.0012<br>(0.0801) | 9.88E-01 | 0.0726 | 0.3671<br>(0.0733) | 5.44E-07 | 7.50E-04 |

#### b) Conditional and Joint Analysis

| | | | | ***COJO Analysis*** | | | | | |
|---|---|---|---|---|---|---|---|---|---|
| ***Trait*** | **SNP (Chr:Pos:Ref:Alt)** | **A1** | **A2** | **Est. Freq** | **Joint beta** | **SE** | **Joint P** | **Est. N** | **LD (r)** |
| ***Suggestively significant independent SNPs identified from Male-stratified GWAS (N = 2,042)*** | | | | | | | | | |
| Subscapular | 1:43990199:T:C | C | T | 0.1656 | 0.2719 | 0.0581 | 2.86E-06 | 1947 | 0 |
| Subscapular | 1:102325728:A:C | C | A | 0.0866 | 0.3405 | 0.0742 | 4.52E-06 | 2086 | 0 |
| Subscapular | 2:197353811:C:G | G | C | 0.4091 | -0.2061 | 0.0429 | 1.53E-06 | 2048 | 0 |
| Subscapular | 6:63574674:AG:A | A | AG | 0.0279 | 0.6151 | 0.1271 | 1.31E-06 | 2058 | 0 |
| Subscapular | 7:72489556:C:CA | C | CA | 0.1348 | 0.3082 | 0.0629 | 9.39E-07 | 1971 | 0 |
| Subscapular | 8:127471690:C:T | T | C | 0.2102 | 0.2417 | 0.0521 | 3.49E-06 | 2019 | 0 |
| Subscapular | 9:6637267:G:A | A | G | 0.0451 | 0.4748 | 0.1012 | 2.73E-06 | 2064 | 0 |
| Subscapular | 13:49535011:G:GTGAC | GTGAC | G | 0.3354 | -0.2233 | 0.0455 | 9.33E-07 | 1968 | 0 |
| Subscapular | 14:38129851:G:A | A | G | 0.0121 | 0.9533 | 0.1882 | 4.06E-07 | 2126 | 0 |
| Subscapular | 14:55752672:G:C | C | G | 0.0449 | 0.5097 | 0.1033 | 8.06E-07 | 2003 | 0 |
| Subscapular | 19:42542022:T:C | C | T | 0.3817 | 0.2250 | 0.0451 | 6.13E-07 | 1894 | 0 |
| Subscapular | 21:17355264:T:C | C | T | 0.1862 | 0.2462 | 0.0541 | 5.36E-06* | 2047 | 0 |
| ***Suggestively significant independent SNPs identified from Female-stratified GWAS (N = 2,782)*** | | | | | | | | | |
| *Subscapular* | 1:232482797:G:A | A | G | 0.0730 | -0.3481 | 0.0748 | 3.28E-06 | 2705 | 0 |
| *Subscapular* | 3:83753675:A:G | G | A | 0.1015 | -0.3115 | 0.0658 | 2.22E-06 | 2616 | 0 |
| *Subscapular* | 5:18788713:C:T | T | C | 0.0299 | 0.5531 | 0.1119 | 7.73E-07 | 2844 | 0 |
| *Subscapular* | 5:165568334:T:C | C | T | 0.0458 | 0.4562 | 0.0930 | 9.43E-07 | 2755 | 0 |
| *Subscapular* | 7:95404139:T:C | C | T | 0.0315 | 0.5128 | 0.1088 | 2.46E-06 | 2826 | 0 |
| *Subscapular* | 8:17637344:T:C | T | C | 0.4599 | 0.1813 | 0.0385 | 2.44E-06 | 2806 | 0 |
| *Subscapular* | 9:4408185:C:T | T | C | 0.0504 | -0.4171 | 0.0890 | 2.74E-06 | 2727 | 0 |
| *Subscapular* | 13:103333368:A:G | G | A | 0.0126 | -0.8358 | 0.1786 | 2.86E-06 | 2567 | 0 |
| *Subscapular* | 14:52274879:G:A | A | G | 0.0199 | 0.6200 | 0.1355 | 4.78E-06 | 2896 | 0 |
| *Subscapular* | 20:58467937:C:T | T | C | 0.0890 | 0.3079 | 0.0672 | 4.59E-06 | 2819 | 0.0083 |
| *Subscapular* | 20:61445418:C:T | T | C | 0.0735 | 0.3643 | 0.0736 | 7.40E-07 | 2828 | 0 |

*LD (r): signed correlation between a conditionally independent signal and the next selected signal on the same chromosome (ordered by position), as reported by GCTA-COJO in the LD reference sample. It is 0 for the last signal on a chromosome and for signals more than 10 Mb apart (beyond the COJO window).*

##### c) Index SNPs annotation

| **Trait** | ***Index SNP (Chr:Pos:Ref:Alt)*** | ***Nearby Gene*** | ***Consequence*** | ***Impact*** | ***biotype*** | ***SHIFT*** | ***PolyPhen*** |
|---|---|---|---|---|---|---|---|
| ***Suggestively significant independent SNPs identified from Male-stratified GWAS (N = 2,042)*** | | | | | | | |
| Subscapular | 1:43990199:T:C | B4GALT2;<br>SLC6A9;<br>CCDC24 | intron variant;<br>downstream gene variant;<br>upstream gene variant;<br>intron variant, NMD transcript variant | MODIFIER | Protein coding | - | - |
| Subscapular | 1:102325728:A:C | ENSG00000233359 | intron variant, non-coding transcript variant | MODIFIER | lncRNA | - | - |
| Subscapular | 2:197353811:C:G | - | intergenic variant | MODIFIER | - | - | - |
| Subscapular | 6:63574674:AG:A | PTP4A1;<br>LOC128125822;<br>LGSN;<br>LOC124901228 | intron variant;<br>intron variant, non-coding transcript variant;<br>upstream gene variant;<br>intron variant, NMD transcript variant | MODIFIER | lncRNA | - | - |
| Subscapular | 7:72489556:C:CA | CALN1 | intron variant | MODIFIER | Protein coding | - | - |
| Subscapular | 8:127471690:C:T | CASC8 | intron variant, non-coding transcript variant | MODIFIER | lncRNA | - | - |
| Subscapular | 9:6637267:G:A | GLDC;<br>RPL23AP57 | intron variant;<br>upstream gene variant;<br>intron variant, non-coding transcript variant | MODIFIER | Protein coding | - | - |
| Subscapular | 13:49535011:G:GTGAC | RCBTB1 | intron variant;<br>intron variant, non-coding transcript variant | MODIFIER | Protein coding | - | - |
| Subscapular | 14:38129851:G:A | ENSG00000259048 | intron variant, non-coding transcript variant | MODIFIER | lncRNA | - | - |
| Subscapular | 14:55752672:G:C | ENSG00000258784 | intron variant, non-coding transcript variant | MODIFIER | lncRNA | - | - |
| Subscapular | 19:42542022:T:C | LIPE-AS1;<br>CEACAM1 | intron variant, non-coding transcript variant;<br>intron variant | MODIFIER | lncRNA | - | - |
| Subscapular | 21:17355264:T:C | - | intergenic variant | MODIFIER | - | - | - |
| ***Suggestively significant independent SNPs identified from Female-stratified GWAS (N = 2,782)*** | | | | | | | |
| Subscapular | 1:232482797:G:A | SIPA1L2 | intron variant;<br>intron variant, NMD transcript variant | MODIFIER | Protein coding | - | - |
| Subscapular | 3:83753675:A:G | - | intergenic variant | MODIFIER | - | - | - |
| Subscapular | 5:18788713:C:T | - | intergenic variant | MODIFIER | - | - | - |
| Subscapular | 5:165568334:T:C | ENSG00000253693 | intron variant, non-coding transcript variant | MODIFIER | lncRNA | - | - |
| Subscapular | 7:95404139:T:C | PON2;LOC107986822 | downstream gene variant;<br>intron variant, non-coding transcript variant | MODIFIER | Protein coding | - | - |
| Subscapular | 8:17637344:T:C | PDGFRL | intron variant;<br>intron variant, non-coding transcript variant | MODIFIER | Protein coding | - | - |
| Subscapular | 9:4408185:C:T | GLIS3 | intron variant | MODIFIER | Protein coding | - | - |
| Subscapular | 13:103333368:A:G | - | intergenic variant | MODIFIER | - | - | - |

| | | | | | | | |
|---|---|---|---|---|---|---|---|
| Subscapular | 14:52274879:G:A | PTGDR | missense variant;<br>3 ‘ UTR variant;<br>intron variant, non-coding transcript variant | MODERATE | Protein coding | deleterious(0) | Possibly damaging (0.485) |
| Subscapular | 20:58467937:C:T | APCDD1L | intron variant;<br>downstream gene variant | MODIFIER | Protein coding | - | - |
| Subscapular | 20:61445418:C:T | CDH4 | intron variant | MODIFIER | Protein coding | - | - |

#### d) Bayesian fine mapping with number of SNPs in 95% credible set and top SNP in each credible set with annotation

| Trait | *Index SNP (Chr:Pos:Ref:Alt)* | *Chr* | *Range_cs (kb)* | *SNPs_cs* | *SNPs (pip>0.9)* | *SNPs (pip>0.5)* | *SNPs (pip>0.1)* | *Top_SNP* | *Top_PIP* | *Nearby Genes from Top SNP* | *Consequence* | *Impact* | *biotype* | *SHIFT* | *Poly Phen* |
| --- | --- | --- | --- | --- | --- | --- | --- | --- | --- | --- | --- | --- | --- | --- | --- |
| ***Suggestively significant independent SNPs identified from Male-stratified GWAS (N = 2,042)*** | | | | | | | | | | | | | | | |
| Subscapular | 1:43990199:T:C | 1 | 926 | 438 | 0 | 1 | 1 | 1:43990199:T:C | 0.6621 | B4GALT2; SLC6A9; CCDC24 | intron variant; downstream gene variant; upstream gene variant; intron variant, NMD transcript variant | MODIFIER | Protein coding | - | - |
| Subscapular | 1:102325728:A:C | 1 | 997.3 | 939 | 0 | 0 | 3 | 1:102325728:A:C | 0.2822 | ENSG00000233359 | intron variant, non-coding transcript variant | MODIFIER | lncRNA | - | - |
| Subscapular | 2:197353811:C:G | 2 | 545.5 | 157 | 0 | 0 | 0 | 2:197353811:C:G | 0.0270 | - | intergenic variant | MODIFIER | - | - | - |
| Subscapular | 6:63574674:AG:A | 6 | 505.1 | 8 | 0 | 0 | 2 | 6:63574674:AG:A | 0.3692 | PTP4A1; LOC128125822; LGSN; LOC124901228 | intron variant; intron variant, non-coding transcript variant; upstream gene variant; intron variant, NMD transcript variant; regulatory region variant | MODIFIER | lncRNA | - | - |
| Subscapular | 7:72489556:C:CA | 7 | 120.1 | 30 | 0 | 0 | 1 | 7:72489556:C:CA | 0.1256 | CALN1 | intron variant | MODIFIER | Protein coding | - | - |
| Subscapular | 8:127471690:C:T | 8 | 983 | 355 | 0 | 0 | 2 | 8:127471690:C:T | 0.3085 | CASC8 | intron variant, non-coding transcript variant | MODIFIER | lncRNA | - | - |
| Subscapular | 9:6637267:G:A | 9 | 994.2 | 117 | 0 | 0 | 2 | 9:6637267:G:A | 0.3543 | GLDC; RPL23AP57 | intron variant; upstream gene variant; intron variant, non-coding transcript variant | MODIFIER | Protein coding | - | - |
| Subscapular | 13:49535011:G:GTGAC | 13 | 110.8 | 25 | 0 | 0 | 5 | 13:49535011:G:GTGAC | 0.1847 | RCBTB1 | intron variant; intron variant, non-coding transcript variant | MODIFIER | Protein coding | - | - |
| Subscapular | 14:38129851:G:A | 14 | 73.1 | 4 | 0 | 0 | 4 | 14:38129851:G:A | 0.2956 | ENSG00000259048 | intron variant, non-coding transcript variant | MODIFIER | lncRNA | - | - |
| Subscapular | 14:55752672:G:C | 14 | 633.1 | 188 | 0 | 1 | 1 | 14:55752672:G:C | 0.6380 | ENSG00000258784 | intron variant, non-coding transcript variant; regulatory region variant | MODIFIER | lncRNA | - | - |
| Subscapular | 19:42542022:T:C | 19 | 273.2 | 128 | 0 | 0 | 0 | 19:42542022:T:C | 0.0337 | LIPE-AS1;CEACAM1 | intron variant, non-coding transcript variant; intron variant | MODIFIER | lncRNA | - | - |
| Subscapular | 21:17355264:T:C | 21 | 997.4 | 396 | 0 | 0 | 1 | 21:17355264:T:C | 0.1933 | - | intergenic variant | MODIFIER | - | - | - |
| ***Suggestively significant independent SNPs identified from Female-stratified GWAS (N = 2,782)*** | | | | | | | | | | | | | | | |
| Subscapular | 1:232482797:G:A | 1 | 997.9 | 1756 | 0 | 1 | 1 | 1:232482797:G:A | 0.6308 | SIPA1L2 | intron variant; intron variant, NMD transcript variant | MODIFIER | Protein coding | - | - |

| | | | | | | | | | | | | | | |
|---|---|---|---|---|---|---|---|---|---|---|---|---|---|---|
| Subscapular | 3:83753675:A:G | 3 | 927.6 | 317 | 0 | 0 | 2 | 3:83753675:A:G | 0.4135 | - | intergenic variant | MODIFIER | - | - | - |
| Subscapular | 5:18788713:C:T | 5 | 121.1 | 4 | 0 | 0 | 1 | 5:18788713:C:T | 0.1737 | - | intergenic variant | MODIFIER | - | - | - |
| Subscapular | 5:165568334:T:C | 5 | 43.2 | 13 | 0 | 0 | 3 | 5:165568334:T:C | 0.3977 | ENSG00000253693 | intron variant, non-coding transcript variant | MODIFIER | lncRNA | - | - |
| Subscapular | 7:95404139:T:C | 7 | 998.5 | 577 | 0 | 1 | 2 | 7:95404139:T:C | 0.5143 | PON2;LOC107986822 | downstream gene variant; intron variant, non-coding transcript variant | MODIFIER | Protein coding | - | - |
| Subscapular | 8:17637344:T:C | 8 | 678.9 | 434 | 0 | 0 | 1 | 8:17637344:T:C | 0.1179 | PDGFRL | intron variant; intron variant, non-coding transcript variant | MODIFIER | Protein coding | - | - |
| Subscapular | 9:4408185:C:T | 9 | 284.8 | 51 | 0 | 0 | 2 | 9:4408185:C:T | 0.1752 | GLIS3 | intron variant | MODIFIER | Protein coding | - | - |
| Subscapular | 13:103333368:A:G | 13 | 988.9 | 385 | 0 | 0 | 3 | 13:103333368:A:G | 0.4476 | | intergenic variant | MODIFIER | - | - | - |
| Subscapular | 14:52274879:G:A | 14 | 512.2 | 24 | 0 | 1 | 1 | 14:52274879:G:A | 0.8459 | PTGDR | missense variant; 3 prime UTR variant; intron variant, non-coding transcript variant | MODERATE | Protein coding | deleterious(0) | Possibly damaging (0.485) |
| Subscapular | 20:58467937:C:T | 20 | 997.5 | 796 | 0 | 1 | 1 | 20:58467937:C:T | 0.5436 | APCDD1L | intron variant; downstream gene variant; regulatory region variant | MODIFIER | Protein coding | - | - |
| Subscapular | 20:61445418:C:T | 20 | 67.5 | 5 | 0 | 0 | 4 | 20:61445418:C:T | 0.3201 | CDH4 | intron variant | MODIFIER | Protein coding | - | - |

*a) Signals were selected on conditional p-values (--cojo-slct, --cojo-p 5e-6, --cojo-collinear 0.9). The marginal P (S9a Table) and the joint P (S9b Table) from the final COJO model are both shown. The marginal p values can exceed $5×10^{-6}$ for a signal selected after conditioning (†). The joint p values can slightly exceed it because COJO re-estimates standard errors in the joint model (*).*

*b) Loci at which PAINTOR’s estimate of the prior effect variance was not positive could not be fine-mapped and are listed without credible sets (#).*

### S10 Table: Independently associated loci in sex-stratified analyses of suprailiac skinfold thickness identified by GCTA-COJO stepwise selection at $p < 5×10^{-6}$

#### a) GWAS Summary

| Trait | SNP (Chr:Pos:Ref:Alt) | RefA | Meta-FREQ | Meta-EFFECT (SE) | Meta-P | Male-FREQ | Male-EFFECT (SE) | Male-P | Fem-FREQ | Fem-EFFECT (SE) | Fem-P | Het-P |
|---|---|---|---|---|---|---|---|---|---|---|---|---|
| ***Suggestively significant independent SNPs identified from Male-stratified GWAS (N = 2,042)*** | | | | | | | | | | | | |
| Suprailiac | 2:84311301:G:A | A | 0.0130 | -0.3515 (0.1334) | 8.42E-03 | 0.0125 | -1.0681 (0.2121) | 4.76E-07 | 0.0134 | 0.1174 (0.1716) | 4.94E-01 | 1.39E-05 |
| Suprailiac | 2:223010792:A:T | T | 0.0120 | -0.2816 (0.1369) | 3.97E-02 | 0.0122 | -1.0084 (0.2132) | 2.24E-06 | 0.0118 | 0.2288 (0.1786) | 2.00E-01 | 8.64E-06 |
| Suprailiac | 3:38641530:G:C | G | 0.2448 | -0.1149 (0.0344) | 8.34E-04 | 0.2351 | -0.2450 (0.0532) | 4.06E-06 | 0.2517 | -0.0213 (0.0451) | 6.36E-01 | 1.33E-03 |
| Suprailiac | 6:147570369:A:G | G | 0.4655 | 0.1151 (0.0301) | 1.30E-04 | 0.4645 | 0.2526 (0.0463) | 4.85E-08 | 0.4663 | 0.0146 (0.0396) | 7.11E-01 | 9.31E-05 |
| Suprailiac | 6:167420715:A:G | A | 0.3660 | -0.1348 (0.0304) | 9.62E-06 | 0.3631 | -0.2238 (0.0467) | 1.65E-06 | 0.3681 | -0.0689 (0.0402) | 8.61E-02 | 1.19E-02 |
| Suprailiac | 8:132210035:C:T | T | 0.0121 | 0.4666 (0.1372) | 6.74E-04 | 0.0118 | 0.9918 (0.2097) | 2.24E-06 | 0.0123 | 0.0730 (0.1815) | 6.88E-01 | 9.22E-04 |
| Suprailiac | 9:19360875:T:C | C | 0.0393 | -0.2665 (0.0761) | 4.65E-04 | 0.0362 | -0.6364 (0.1205) | 1.28E-07 | 0.0413 | -0.0207 (0.0982) | 8.33E-01 | 7.47E-05 |
| Suprailiac | 9:66648337:G:A | A | 0.0143 | 0.3238 (0.1236) | 8.82E-03 | 0.0132 | 0.9179 (0.1901) | 1.38E-06 | 0.0150 | -0.1118 (0.1628) | 4.92E-01 | 3.88E-05 |
| Suprailiac | 10:39560472:G:A | A | 0.0170 | 0.2531 (0.1132) | 2.53E-02 | 0.0159 | 0.8336 (0.1717) | 1.21E-06 | 0.0178 | -0.1929 (0.1505) | 2.00E-01 | 6.95E-06 |
| Suprailiac | 11:99011451:T:C | C | 0.0193 | -0.3182 (0.1104) | 3.94E-03 | 0.0186 | -0.8032 (0.1729) | 3.40E-06 | 0.0198 | 0.0153 (0.1434) | 9.15E-01 | 2.69E-04 |
| Suprailiac | 14:38129851:G:A | A | 0.0151 | 0.1580 (0.1234) | 2.00E-01 | 0.0122 | 0.9747 (0.1993) | 1.01E-06 | 0.0169 | -0.3488 (0.1570) | 2.63E-02 | 1.83E-07 |
| Suprailiac | 14:53913279:GC:G | G | 0.0355 | -0.3209 (0.0816) | 8.50E-05 | 0.0343 | -0.5998 (0.1291) | 3.42E-06 | 0.0362 | -0.1352 (0.1054) | 1.99E-01 | 5.32E-03 |
| Suprailiac | 15:69770928:G:T | T | 0.1875 | 0.1484 (0.0385) | 1.17E-04 | 0.1890 | 0.2816 (0.0585) | 1.49E-06 | 0.1863 | 0.0465 (0.0512) | 3.64E-01 | 2.49E-03 |
| ***Suggestively significant independent SNPs identified from Female-stratified GWAS (N = 2,759)*** | | | | | | | | | | | | |
| Suprailiac | 2:46842630:C:T | T | 0.3285 | -0.0949 (0.0317) | 2.79E-03 | 0.3259 | 0.0456 (0.0490) | 3.52E-01 | 0.3304 | -0.1966 (0.0417) | 2.38E-06 | 1.66E-04 |
| Suprailiac | 4:165752221:C:T | T | 0.2753 | -0.1046 (0.0333) | 1.66E-03 | 0.2786 | 0.0308 (0.0503) | 5.40E-01 | 0.2727 | -0.2097 (0.0443) | 2.24E-06 | 3.36E-04 |
| Suprailiac | 13:33136300:C:T | T | 0.0321 | 0.2674 | 1.45E-03 | 0.0316 | -0.1080 | 4.03E-01 | 0.0324 | 0.5421 | 9.30E-07 | 1.31E-04 |

| | | | | | | | | | | | | |
|---|---|---|---|---|---|---|---|---|---|---|---|---|
| | | | | (0.0840) | | | (0.1292) | | | (0.1105) | | |
| Suprailiac | 14:90741734:A:G | G | 0.0717 | 0.2049<br>(0.0582) | 4.29E-04 | 0.0676 | -0.0050<br>(0.0916) | 9.56E-01 | 0.0745 | 0.3468<br>(0.0753) | 4.14E-06 | 3.01E-03 |
| Suprailiac | 15:88223289:G:A | A | 0.0237 | 0.4145<br>(0.0971) | 1.96E-05 | 0.0213 | 0.1688<br>(0.1548) | 2.75E-01 | 0.0252 | 0.5738<br>(0.1246) | 4.15E-06 | 4.16E-02 |
| Suprailiac | 18:77797803:G:T | T | 0.1441 | -0.1851<br>(0.0422) | 1.14E-05 | 0.1398 | -0.0424<br>(0.0647) | 5.12E-01 | 0.1473 | -0.2909<br>(0.0557) | 1.73E-07 | 3.58E-03 |
| Suprailiac | 21:44328869:G:A | A | 0.0612 | 0.1974<br>(0.0620) | 1.46E-03 | 0.0597 | -0.0832<br>(0.0972) | 3.92E-01 | 0.0622 | 0.3902<br>(0.0806) | 1.28E-06 | 1.77E-04 |

#### b) Conditional and Joint Analysis

| | | | | | **COJO Analysis** | | | |
|---|---|---|---|---|---|---|---|---|
| **Trait** | **SNP** | **A1** | **Est. Freq** | **Joint beta** | **SE** | **Joint P** | **Est. N** | **LD (r)** |
| **Suggestively significant independent SNPs identified from Male-stratified GWAS (N = 2,042)** | | | | | | | | |
| Suprailiac | 2:84311301:G:A | A | 0.0126 | -1.0681 | 0.2135 | 5.64E-07 | 1872 | 0 |
| Suprailiac | 2:223010792:A:T | T | 0.0121 | -1.0084 | 0.2144 | 2.55E-06 | 1894 | 0 |
| Suprailiac | 3:38641530:G:C | G | 0.2359 | -0.2450 | 0.0534 | 4.52E-06 | 2050 | 0 |
| Suprailiac | 6:147570369:A:G | G | 0.4639 | 0.2526 | 0.0466 | 6.07E-08 | 1945 | 0 |
| Suprailiac | 6:167420715:A:G | A | 0.3637 | -0.2238 | 0.0469 | 1.88E-06 | 2064 | 0 |
| Suprailiac | 8:132210035:C:T | T | 0.0119 | 0.9918 | 0.2108 | 2.53E-06 | 2040 | 0 |
| Suprailiac | 9:19360875:T:C | C | 0.0359 | -0.6364 | 0.1213 | 1.54E-07 | 2048 | 0 |
| Suprailiac | 9:66648337:G:A | A | 0.0133 | 0.9179 | 0.1910 | 1.55E-06 | 2210 | 0 |
| Suprailiac | 10:39560472:G:A | A | 0.0162 | 0.8336 | 0.1726 | 1.36E-06 | 2256 | 0 |
| Suprailiac | 11:99011451:T:C | C | 0.0184 | -0.8032 | 0.1739 | 3.83E-06 | 1906 | 0 |
| Suprailiac | 14:38129851:G:A | A | 0.0121 | 0.9748 | 0.2004 | 1.15E-06 | 2167 | 0 |
| Suprailiac | 14:53913279:GC:G | G | 0.0339 | -0.5998 | 0.1299 | 3.86E-06 | 1885 | 0 |
| Suprailiac | 15:69770928:G:T | T | 0.1894 | 0.2816 | 0.0589 | 1.71E-06 | 1982 | 0 |
| **Suggestively significant independent SNPs identified from GWAS in Females (N = 2,759)** | | | | | | | | |
| Suprailiac | 2:46842630:C:T | T | 0.3292 | -0.1966 | 0.0418 | 2.60E-06 | 2808 | 0 |
| Suprailiac | 4:165752221:C:T | T | 0.2724 | -0.2097 | 0.0445 | 2.45E-06 | 2769 | 0 |
| Suprailiac | 13:33136300:C:T | T | 0.0324 | 0.5421 | 0.1109 | 1.03E-06 | 2815 | 0 |
| Suprailiac | 14:90741734:A:G | G | 0.0737 | 0.3468 | 0.0756 | 4.49E-06 | 2760 | 0 |
| Suprailiac | 15:88223289:G:A | A | 0.0251 | 0.5738 | 0.1251 | 4.49E-06 | 2831 | 0 |
| Suprailiac | 18:77797803:G:T | T | 0.1471 | -0.2909 | 0.0559 | 1.98E-07 | 2766 | 0 |
| Suprailiac | 21:44328869:G:A | A | 0.0620 | 0.3902 | 0.0809 | 1.41E-06 | 2851 | 0 |

*LD (r): signed correlation between a conditionally independent signal and the next selected signal on the same chromosome (ordered by position), as reported by GCTA-COJO in the LD reference sample. It is 0 for the last signal on a chromosome and for signals more than 10 Mb apart (beyond the COJO window).*

#### c) Index SNPs annotation

| **Trait** | ***Index SNP*** | ***Nearby Gene*** | ***Consequence*** | ***Impact*** | ***biotype*** |
|---|---|---|---|---|---|
| ***Suggestively significant independent SNPs identified from Male-stratified GWAS (N = 2,042)*** | | | | | |
| Suprailiac | 2:84311301:G:A | LOC107985905 | upstream gene variant;<br>intron variant, non-coding transcript variant | MODIFIER | lncRNA |
| Suprailiac | 2:223010792:A:T | - | intergenic variant | MODIFIER | - |
| Suprailiac | 3:38641530:G:C | SCN5A | intron variant;<br>intron variant, non-coding transcript variant;<br>intron variant, NMD transcript variant | MODIFIER | Protein coding |
| Suprailiac | 6:147570369:A:G | SAMD5 | downstream gene variant;<br>intron variant | MODIFIER | Protein coding |
| Suprailiac | 6:167420715:A:G | LOC105378126 | intron variant, non-coding transcript variant;<br>upstream gene variant | MODIFIER | lncRNA |
| Suprailiac | 8:132210035:C:T | KCNQ3 | intron variant;<br>intron variant, non-coding transcript variant;<br>intron variant, NMD transcript variant | MODIFIER | Protein coding |
| Suprailiac | 9:19360875:T:C | DENND4C | intron variant;<br>downstream gene variant;<br>intron variant, non-coding transcript variant;<br>intron variant, NMD transcript variant | MODIFIER | Protein coding |
| Suprailiac | 9:66648337:G:A | ENSG00000308601 | downstream gene variant;<br>upstream gene variant | MODIFIER | lncRNA |
| Suprailiac | 10:39560472:G:A | - | intergenic variant | MODIFIER | - |
| Suprailiac | 11:99011451:T:C | - | intergenic variant | MODIFIER | - |
| Suprailiac | 14:38129851:G:A | ENSG00000259048 | intron variant, non-coding transcript variant | MODIFIER | lncRNA |
| Suprailiac | 14:53913279:GC:G | LOC107984676 | downstream gene variant;<br>intron variant, non-coding transcript variant | MODIFIER | Processed pseudogene |
| Suprailiac | 15:69770928:G:T | DRAIC;<br>LOC107984788 | intron variant, non-coding transcript variant | MODIFIER | lncRNA |
| ***Suggestively significant independent SNPs identified from Female-stratified GWAS (N = 2,759)*** | | | | | |
| Suprailiac | 2:46842630:C:T | LINC01118;<br>LINC01119 | intron variant, non-coding transcript variant;<br>upstream gene variant | MODIFIER | lncRNA |
| Suprailiac | 4:165752221:C:T | LINC01179 | intron variant, non-coding transcript variant | MODIFIER | lncRNA |
| Suprailiac | 13:33136300:C:T | STARD13 | intron variant;<br>downstream gene variant | MODIFIER | Protein coding |
| Suprailiac | 14:90741734:A:G | TTC7B | intron variant;<br>downstream gene variant | MODIFIER | Protein coding |
| Suprailiac | 15:88223289:G:A | NTRK3 | intron variant;<br>intron variant, non-coding transcript variant | MODIFIER | Protein coding |

| | | | | | |
|---|---|---|---|---|---|
| Suprailiac | 18:77797803:G:T | - | intergenic variant | MODIFIER | - |
| Suprailiac | 21:44328869:G:A | CFAP410; PFKL | downstream gene variant; upstream gene variant | MODIFIER | Protein coding |

#### d) Bayesian fine mapping with number of SNPs in 95% credible set and top SNP in each credible set with annotation

| Trait | *Index SNP (Chr:Pos:Ref:Alt)* | *Range_cs (kb)* | *SNPs_cs* | *SNPs (pip>0.9)* | *SNPs (pip>0.5)* | *SNPs (pip>0.1)* | *Top_SNP* | *Top_PIP* | *Nearby Genes from Top SNP* | *Consequence* | *Impact* | *biotype* |
|---|---|---|---|---|---|---|---|---|---|---|---|---|
| ***Suggestively significant independent SNPs identified from Male-stratified GWAS (N = 2,042)*** | | | | | | | | | | | | |
| Suprailiac | 2:84311301:G:A | 983.8 | 754 | 1 | 1 | 1 | 2:84311301:G:A | 0.9029 | LOC107985905 | upstream gene variant; intron variant, non-coding transcript variant | MODIFIER | lncRNA |
| Suprailiac | 2:223010792:A:T | 380.5 | 7 | 0 | 1 | 2 | 2:223010792:A:T | 0.7302 | - | regulatory region variant; intergenic variant | MODIFIER | enhancer |
| Suprailiac | 3:38641530:G:C | 540 | 55 | 0 | 0 | 2 | 3:38641530:G:C | 0.1562 | SCN5A | intron variant; intron variant, non-coding transcript variant; intron variant, NMD transcript variant | MODIFIER | Protein coding |
| Suprailiac | 6:147570369:A:G | 30.7 | 24 | 0 | 0 | 1 | 6:147579874:A:G | 0.2101 | SAMD5 | intron variant; regulatory region variant | MODIFIER | Protein coding |
| Suprailiac | 6:167420715:A:G | 997.9 | 1333 | 0 | 0 | 2 | 6:167420715:A:G | 0.2208 | LOC105378126 | intron variant, non-coding transcript variant; upstream gene variant | MODIFIER | lncRNA |
| Suprailiac | 8:132210035:C:T | 517 | 14 | 0 | 0 | 4 | 8:132210035:C:T | 0.2956 | KCNQ3 | intron variant; intron variant, non-coding transcript variant; intron variant, NMD transcript variant | MODIFIER | Protein coding |
| Suprailiac | 9:19360875:T:C | 220.1 | 15 | 0 | 0 | 3 | 9:19360875:T:C | 0.1947 | DENND4C | intron variant; downstream gene variant; intron variant, non-coding transcript variant; intron variant, NMD transcript variant | MODIFIER | Protein coding |
| Suprailiac | 9:66648337:G:A | 88.7 | 2 | 0 | 0 | 2 | 9:66648337:G:A | 0.4802 | ENSG00000308601 | downstream gene variant; upstream gene variant | MODIFIER | lncRNA |
| Suprailiac | 10:39560472:G:A | 574.8 | 1743 | 0 | 1 | 1 | 10:39560472:G:A | 0.5908 | - | intergenic variant | MODIFIER | - |
| Suprailiac | 11:99011451:T:C | 27.4 | 67 | 0 | 0 | 0 | 11:99011451:T:C | 0.0362 | - | intergenic variant | MODIFIER | - |
| Suprailiac | 14:38129851:G:A | 987.9 | 182 | 0 | 0 | 3 | 14:38129851:G:A | 0.3267 | ENSG00000259048 | intron variant, non-coding transcript variant | MODIFIER | lncRNA |
| Suprailiac | 14:53913279:GC:G | 984.9 | 426 | 0 | 1 | 1 | 14:53913279:GC:G | 0.5276 | LOC107984676 | downstream gene variant; intron variant, non-coding transcript variant | MODIFIER | Processed pseudogene |
| Suprailiac | 15:69770928:G:T | 977.6 | 482 | 0 | 1 | 1 | 15:69770928:G:T | 0.7279 | DRAIC; LOC107984788 | intron variant, non-coding transcript variant | MODIFIER | lncRNA |
| ***Suggestively significant independent SNPs identified from Female-stratified GWAS (N = 2,759)*** | | | | | | | | | | | | |
| Suprailiac | 2:46842630:C:T | 999.2 | 2295 | 0 | 0 | 1 | 2:46842630:C:T | 0.3036 | LINC01118; LINC01119 | intron variant, non-coding transcript variant; upstream gene variant | MODIFIER | lncRNA |

| | | | | | | | | | | | |
|---|---|---|---|---|---|---|---|---|---|---|---|
| Suprailiac | 4:165752221:C:T | 907.8 | 1071 | 0 | 0 | 2 | 4:165752221:C:T | 0.2514 | LINC01179 | intron variant, non-coding transcript variant | MODIFIER | lncRNA |
| Suprailiac | 13:33136300:C:T | 336 | 14 | 0 | 1 | 2 | 13:33136300:C:T | 0.7414 | STARD13 | intron variant; downstream gene variant | MODIFIER | Protein coding |
| Suprailiac | 14:90741734:A:G | 980.8 | 769 | 0 | 0 | 2 | 14:90741734:A:G | 0.2735 | TTC7B | intron variant; downstream gene variant | MODIFIER | Protein coding |
| Suprailiac | 15:88223289:G:A | 991.3 | 415 | 0 | 1 | 1 | 15:88223289:G:A | 0.5389 | NTRK3 | intron variant; intron variant, non-coding transcript variant | MODIFIER | Protein coding |
| Suprailiac | 18:77797803:G:T | 25.2 | 32 | 0 | 0 | 0 | 18:77797803:G:T | 0.0404 | - | intergenic variant | MODIFIER | - |
| Suprailiac | 21:44328869:G:A | 946.2 | 42 | 0 | 0 | 1 | 21:44328869:G:A | 0.1115 | CFAP410; PFKL | downstream gene variant; upstream gene variant | MODIFIER | Protein coding |

*a) Signals were selected on conditional p-values (--cojo-slct, --cojo-p 5e-6, --cojo-collinear 0.9). The marginal P (S10a Table) and the joint P (S10b Table) from the final COJO model are both shown. The marginal p values can exceed $5×10^{-6}$ for a signal selected after conditioning (†). The joint p values can slightly exceed it because COJO re-estimates standard errors in the joint model (*).*

*b) Loci at which PAINTOR’s estimate of the prior effect variance was not positive could not be fine-mapped and are listed without credible sets (#).*

### S11 Table: Independently associated loci in sex-stratified analyses of triceps skinfold thickness identified by GCTA-COJO stepwise selection at $p < 5 \times 10^{-6}$

#### a) GWAS Summary

| Trait | SNP (Chr:Pos:Ref:Alt) | RefA | Meta-FREQ | Meta-EFFECT (SE) | Meta-P | Male-FREQ | Male-EFFECT (SE) | Male-P | Fem-FREQ | Fem-EFFECT (SE) | Fem-P | Het-P |
|---|---|---|---|---|---|---|---|---|---|---|---|---|
| ***Suggestively significant independent SNPs identified from Male-stratified GWAS (N = 2,045)*** | | | | | | | | | | | | |
| Triceps | 3:12758586:C:T | T | 0.1763 | 0.2011 (0.0370) | 5.59E-08 | 0.1802 | 0.2547 (0.0544) | 2.89E-06 | 0.1729 | 0.1549 (0.0505) | 2.15E-03 | 1.79E-01 |
| Triceps | 4:11623964:G:A | A | 0.3373 | 0.1066 (0.0297) | 3.34E-04 | 0.3462 | 0.2033 (0.0442) | 4.29E-06 | 0.3299 | 0.0270 (0.0401) | 5.01E-01 | 3.16E-03 |
| Triceps | 4:180382073:G:A | A | 0.0428 | 0.2314 (0.0696) | 8.89E-04 | 0.0462 | 0.5113 (0.1003) | 3.43E-07 | 0.0397 | -0.0292 (0.0968) | 7.63E-01 | 1.05E-04 |
| Triceps | 5:90910368:C:A | A | 0.1655 | -0.1512 (0.0379) | 6.58E-05 | 0.1663 | -0.2860 (0.0554) | 2.45E-07 | 0.1649 | -0.0329 (0.0519) | 5.27E-01 | 8.57E-04 |
| Triceps | 6:36937505:G:A | A | 0.0106 | -0.3597 (0.1441) | 1.26E-02 | 0.0108 | -1.0910 (0.2206) | 7.60E-07 | 0.0106 | 0.1849 (0.1904) | 3.32E-01 | 1.20E-05 |
| Triceps | 11:25178794:G:A | A | 0.1441 | -0.1030 (0.0401) | 1.02E-02 | 0.1399 | -0.3122 (0.0610) | 3.11E-07 | 0.1474 | 0.0555 (0.0531) | 2.96E-01 | 5.46E-06 |
| Triceps | 11:95602493:C:T | T | 0.3818 | -0.1054 (0.0289) | 2.60E-04 | 0.3853 | -0.2165 (0.0433) | 5.85E-07 | 0.3789 | -0.0169 (0.0387) | 6.63E-01 | 5.88E-04 |
| Triceps | 13:45341346:A:C | C | 0.0128 | -0.6210 (0.1291) | 1.50E-06 | 0.0132 | -0.9164 (0.1966) | 3.14E-06 | 0.0125 | -0.3971 (0.1712) | 2.03E-02 | 4.64E-02 |
| Triceps | 17:67608203:T:C | T | 0.0259 | -0.2106 (0.0881) | 1.68E-02 | 0.0237 | -0.6562 (0.1386) | 2.19E-06 | 0.0274 | 0.0917 (0.1141) | 4.22E-01 | 3.10E-05 |
| Triceps | 21:31224160:T:C | C | 0.0160 | -0.3967 (0.1136) | 4.77E-04 | 0.0156 | -0.8491 (0.1736) | 1.01E-06 | 0.0163 | -0.0585 (0.1501) | 6.97E-01 | 5.71E-04 |
| Triceps | 22:50518897:C:T | T | 0.0778 | 0.1715 (0.0518) | 9.32E-04 | 0.0814 | 0.3538 (0.0763) | 3.57E-06 | 0.0747 | 0.0158 (0.0706) | 8.23E-01 | 1.15E-03 |
| ***Suggestively significant independent SNPs identified from Female-stratified GWAS (N = 2,796)*** | | | | | | | | | | | | |
| Triceps | 1:26207506:C:T | T | 0.1765 | 0.1617 (0.0368) | 1.14E-05 | 0.1694 | 0.0548 (0.0564) | 3.31E-01 | 0.1817 | 0.2411 (0.0486) | 7.14E-07 | 1.24E-02 |
| Triceps | 1:106824704:G:A | A | 0.0177 | -0.3039 (0.1077) | 4.78E-03 | 0.0169 | 0.1542 (0.1615) | 3.40E-01 | 0.0184 | -0.6711 (0.1446) | 3.46E-06 | 1.40E-04 |
| Triceps | 2:156796812:T:C | C | 0.0365 | 0.2192 (0.0742) | 3.13E-03 | 0.0337 | -0.1134 (0.1160) | 3.28E-01 | 0.0384 | 0.4493 (0.0965) | 3.22E-06 | 1.92E-04 |
| Triceps | 2:213722435:G:A | A | 0.3995 | 0.0824 (0.0289) | 4.35E-03 | 0.3844 | -0.0440 (0.0435) | 3.12E-01 | 0.4115 | 0.1827 (0.0387) | 2.37E-06 | 9.88E-05 |
| Triceps | 3:28735381:T:C | C | 0.3845 | -0.1280 | 7.92E-06 | 0.3782 | -0.0615 | 1.55E-01 | 0.3893 | -0.1796 | 2.57E-06 | 4.10E-02 |

| | | | | | | | | | | | | |
|---|---|---|---|---|---|---|---|---|---|---|---|---|
| | | | | (0.0286) | | | (0.0433) | | | (0.0382) | | |
| Triceps | 3:73108216:G:C | C | 0.1476 | 0.1407<br>(0.0390) | 3.15E-04 | 0.1421 | 0.0064<br>(0.0589) | 9.13E-01 | 0.1520 | 0.2457<br>(0.0521) | 2.43E-06 | 2.35E-03 |
| Triceps | 7:137052252:G:T | T | 0.0159 | 0.3106<br>(0.1134) | 6.17E-03 | 0.0166 | -0.1649<br>(0.1660) | 3.20E-01 | 0.0152 | 0.7272<br>(0.1553) | 2.85E-06 | 8.68E-05 |
| Triceps | 11:116141210:A:G | G | 0.2160 | 0.0961<br>(0.0341) | 4.80E-03 | 0.2208 | -0.0420<br>(0.0499) | 4.00E-01 | 0.2117 | 0.2168<br>(0.0467) | 3.38E-06 | 1.52E-04 |
| Triceps | 17:75090289:C:T | T | 0.1307 | -0.1237<br>(0.0418) | 3.06E-03 | 0.1330 | 0.0537<br>(0.0608) | 3.77E-01 | 0.1286 | -0.2822<br>(0.0575) | 9.03E-07 | 5.90E-05 |

#### b) Conditional and Joint Analysis

| | | | COJO Analysis | | | | | |
|---|---|---|---|---|---|---|---|---|
| **Suggestively significant independent SNPs identified from Male-stratified GWAS (N = 2,045)** | | | | | | | | |
| **Trait** | **SNP** | **A1** | **Est. Freq** | **Joint beta** | **SE** | **Joint P** | **Est. N** | **LD (r)** |
| **Suggestively significant independent SNPs identified from Male-stratified GWAS (N = 2,045)** | | | | | | | | |
| Triceps | 3:12758586:C:T | T | 0.1797 | 0.2547 | 0.0547 | 3.25E-06 | 2028 | 0 |
| Triceps | 4:11623964:G:A | A | 0.3463 | 0.2033 | 0.0444 | 4.79E-06 | 2008 | 0 |
| Triceps | 4:180382073:G:A | A | 0.0458 | 0.5113 | 0.1009 | 4.05E-07 | 1999 | 0 |
| Triceps | 5:90910368:C:A | A | 0.1673 | -0.2860 | 0.0558 | 2.90E-07 | 2082 | 0 |
| Triceps | 6:36937505:G:A | A | 0.0107 | -1.0910 | 0.2221 | 9.03E-07 | 1709 | 0 |
| Triceps | 11:25178794:G:A | A | 0.1404 | -0.3122 | 0.0614 | 3.68E-07 | 1979 | 0 |
| Triceps | 11:95602493:C:T | T | 0.3851 | -0.2165 | 0.0436 | 6.82E-07 | 1993 | 0 |
| Triceps | 13:45341346:A:C | C | 0.0133 | -0.9164 | 0.1977 | 3.58E-06 | 1761 | 0 |
| Triceps | 17:67608203:T:C | T | 0.0238 | -0.6562 | 0.1393 | 2.47E-06 | 1997 | 0 |
| Triceps | 21:31224160:T:C | C | 0.0155 | -0.8491 | 0.1747 | 1.17E-06 | 1910 | 0 |
| Triceps | 22:50518897:C:T | T | 0.0812 | 0.3538 | 0.0767 | 3.99E-06 | 2039 | 0 |
| **Suggestively significant independent SNPs identified from Female-stratified GWAS (N = 2,796)** | | | | | | | | |
| Triceps | 1:26207506:C:T | T | 0.1818 | 0.2411 | 0.0488 | 7.94E-07 | 2836 | 0 |
| Triceps | 1:106824704:G:A | A | 0.0183 | -0.6711 | 0.1451 | 3.77E-06 | 2640 | 0 |
| Triceps | 2:156796812:T:C | C | 0.0383 | 0.4493 | 0.0968 | 3.49E-06 | 2901 | 0 |
| Triceps | 2:213722435:G:A | A | 0.4115 | 0.1827 | 0.0389 | 2.59E-06 | 2750 | 0 |
| Triceps | 3:28735381:T:C | C | 0.3894 | -0.1796 | 0.0383 | 2.79E-06 | 2880 | 0 |
| Triceps | 3:73108216:G:C | C | 0.1521 | 0.2457 | 0.0523 | 2.65E-06 | 2849 | 0 |
| Triceps | 7:137052252:G:T | T | 0.0151 | 0.7272 | 0.1559 | 3.10E-06 | 2763 | 0 |
| Triceps | 11:116141210:A:G | G | 0.2114 | 0.2168 | 0.0468 | 3.67E-06 | 2748 | 0 |
| Triceps | 17:75090289:C:T | T | 0.1286 | -0.2822 | 0.0577 | 1.00E-06 | 2695 | 0 |

*LD (r): signed correlation between a conditionally independent signal and the next selected signal on the same chromosome (ordered by position), as reported by GCTA-COJO in the LD reference sample. It is 0 for the last signal on a chromosome and for signals more than 10 Mb apart (beyond the COJO window).*

#### c) Index SNPs annotation

| **Trait** | ***Index SNP (Chr:Pos:Ref:Alt)*** | ***Nearby Gene*** | ***Consequence*** | ***Impact*** | ***biotype*** |
| --- | --- | --- | --- | --- | --- |
| ***Suggestively significant independent SNPs identified from Male-stratified GWAS (N = 2,045)*** | | | | | |
| Triceps | 3:12758586:C:T | TMEM40 | intron variant | MODIFIER | Protein coding |
| Triceps | 4:11623964:G:A | LOC107986178 | upstream gene variant;<br>intron variant, non-coding transcript variant | MODIFIER | lncRNA |
| Triceps | 4:180382073:G:A | - | intergenic variant | MODIFIER | - |
| Triceps | 5:90910368:C:A | ADGRV1 | intron variant;<br>intron variant, non-coding transcript variant;<br>intron variant, NMD transcript variant | MODIFIER | Protein coding |
| Triceps | 6:36937505:G:A | ENSG00000232598 | downstream gene variant | MODIFIER | lncRNA |
| Triceps | 11:25178794:G:A | - | intergenic variant | MODIFIER | - |
| Triceps | 11:95602493:C:T | ENSG00000285842 | intron variant, non-coding transcript variant | MODIFIER | lncRNA |
| Triceps | 13:45341346:A:C | TPT1;SNORA31;<br>TPT1-AS1;<br>SNORA31B;<br>LOC124903169 | upstream gene variant;<br>non-coding transcript exon variant;<br>downstream gene variant | MODIFIER | snoRNA |
| Triceps | 17:67608203:T:C | PITPNC1 | intron variant, non-coding transcript variant;<br>intron variant;<br>upstream gene variant | MODIFIER | Protein coding |
| Triceps | 21:31224160:T:C | TIAM1 | intron variant;<br>intron variant, non-coding transcript variant | MODIFIER | Protein coding |
| Triceps | 22:50518897:C:T | SCO2;<br>NCAPH2 | downstream gene variant;<br>intron variant;<br>upstream gene variant | MODIFIER | Protein coding |
| ***Suggestively significant independent SNPs identified from Female-stratified GWAS (N = 2,759)*** | | | | | |
| Triceps | 1:26207506:C:T | ZPLD2P;<br>CATSPER4 | upstream gene variant;<br>downstream gene variant | MODIFIER | Transcribed unitary pseudogene |
| Triceps | 1:106824704:G:A | LINC01661 | intron variant, non-coding transcript variant | MODIFIER | lncRNA |
| Triceps | 2:156796812:T:C | LOC124907897 | intron variant, non-coding transcript variant | MODIFIER | lncRNA |
| Triceps | 2:213722435:G:A | SPAG16 | intron variant;<br>intron variant, NMD transcript variant;<br>intron variant, non-coding transcript variant | MODIFIER | Protein coding |
| Triceps | 3:28735381:T:C | RBMS3; | intron variant, non-coding transcript variant; | MODIFIER | lncRNA |

| | | | | | |
|---|---|---|---|---|---|
| | | LINC00693 | intron variant | | |
| Triceps | 3:73108216:G:C | RNU2-64P;<br>LOC107986098 | upstream gene variant;<br>intron variant, non-coding transcript variant | MODIFIER | snRNA |
| Triceps | 7:137052252:G:T | LOC349160 | intron variant, non-coding transcript variant | MODIFIER | lncRNA |
| Triceps | 11:116141210:A:G | ENSG00000294837 | intron variant, non-coding transcript variant | MODIFIER | lncRNA |
| Triceps | 17:75090289:C:T | SLC16A5;<br>Y_RNA | intron variant;<br>upstream gene variant;<br>intron variant, non-coding transcript variant;<br>5’ UTR variant | MODIFIER | Protein coding |

### d) Bayesian fine mapping with number of SNPs in 95% credible set and top SNP in each credible set with annotation

**Suggestively significant independent SNPs identified from GWAS in Males**

| Trait | Index SNP (Chr:Pos:Ref:Alt) | Chr | Range_cs (kb) | SNPs_cs | SNPs (pip>0.9) | SNPs (pip>0.5) | SNPs (pip>0.1) | Top_SNP | Top_PIP | Nearby Genes from Top SNP | Consequence | Impact | biotype |
|---|---|---|---|---|---|---|---|---|---|---|---|---|---|
| ***Suggestively significant independent SNPs identified from Male-stratified GWAS (N = 2,045)*** | | | | | | | | | | | | | |
| *Triceps* | 3:12758586:C:T | 3 | 596.2 | 237 | 0 | 0 | 1 | 3:12758586:C:T | 0.3376 | TMEM40 | intron variant; regulatory region variant | MODIFIER | Protein coding |
| *Triceps* | 4:11623964:G:A | 4 | 326.2 | 203 | 0 | 0 | 1 | 4:11623964:G:A | 0.1885 | LOC107986178 | upstream gene variant; intron variant, non-coding transcript variant; regulatory region variant | MODIFIER | lncRNA |
| *Triceps* | 4:180382073:G:A | 4 | 98.8 | 4 | 0 | 1 | 2 | 4:180382073:G:A | 0.5816 | - | intergenic variant | MODIFIER | - |
| *Triceps* | 5:90910368:C:A | 5 | 100.8 | 76 | 0 | 0 | 2 | 5:90909376:T:G | 0.1661 | ADGRV1 | intron variant; intron variant, non-coding transcript variant; intron variant, NMD transcript variant; regulatory region variant | MODIFIER | Protein coding |
| *Triceps* | 6:36937505:G:A | 6 | 998.4 | 628 | 0 | 1 | 1 | 6:36937505:G:A | 0.8606 | ENSG00000232598 | downstream gene variant | MODIFIER | lncRNA |
| *Triceps* | 11:25178794:G:A | 11 | 0 | 1 | 1 | 1 | 1 | 11:25178794:G:A | 0.9637 | - | intergenic variant | MODIFIER | - |
| *Triceps* | 11:95602493:C:T | 11 | 132.4 | 60 | 1 | 1 | 1 | 11:95602493:C:T | 0.9183 | ENSG00000285842 | intron variant, non-coding transcript variant | MODIFIER | lncRNA |
| *Triceps* | 13:45341346:A:C | 13 | 95.2 | 48 | 0 | 0 | 1 | 13:45341346:A:C | 0.1106 | TPT1; SNORA31; TPT1-AS1; SNORA31B; LOC124903169 | upstream gene variant; non-coding transcript exon variant; downstream gene variant; regulatory region variant | MODIFIER | snoRNA |
| *Triceps* | 17:67608203:T:C | 17 | 992 | 274 | 0 | 1 | 2 | 17:67608203:T:C | 0.6471 | PITPNC1 | intron variant, non-coding transcript variant; intron variant; upstream gene variant | MODIFIER | Protein coding |
| *Triceps* | 21:31224160:T:C | 21 | 324.5 | 88 | 0 | 0 | 2 | 21:31224160:T:C | 0.3801 | TIAM1 | intron variant; intron variant, non-coding transcript variant | MODIFIER | Protein coding |
| *Triceps* | 22:50518897:C:T | 22 | 786.9 | 2130 | 0 | 0 | 1 | 22:50518897:C:T | 0.1181 | SCO2; NCAPH2 | downstream gene variant; intron variant; upstream gene variant | MODIFIER | Protein coding |
| ***Suggestively significant independent SNPs identified from Female-stratified GWAS (N = 2,759)*** | | | | | | | | | | | | | |
| *Triceps* | 1:26207506:C:T | 1 | 205.2 | 5 | 0 | 1 | 2 | 1:26207506:C:T | 0.7276 | ZPLD2P; CATSPER4 | upstream gene variant; downstream gene variant | MODIFIER | transcribed unitary pseudogene |
| *Triceps* | 1:106824704:G:A | 1 | 997.5 | 1432 | 0 | 1 | 1 | 1:106824704:G:A | 0.6238 | LINC01661 | intron variant, non-coding transcript variant | MODIFIER | lncRNA |
| *Triceps* | 2:156796812:T:C | 2 | 470.3 | 76 | 0 | 0 | 4 | 2:156796812:T:C | 0.2315 | LOC124907897 | intron variant, non-coding transcript variant | MODIFIER | lncRNA |

| | | | | | | | | | | | | | |
|---|---|---|---|---|---|---|---|---|---|---|---|---|---|
| *Triceps* | 2:213722435:G:A | 2 | 886.5 | 76 | 0 | 0 | 1 | 2:213722435:G:A | 0.1069 | SPAG16 | intron variant; intron variant, NMD transcript variant; intron variant, non-coding transcript variant | MODIFIER | Protein coding |
| *Triceps* | 3:28735381:T:C | 3 | 999.1 | 939 | 0 | 0 | 0 | 3:28735381:T:C | 0.0862 | RBMS3; LINC00693 | intron variant, non-coding transcript variant; intron variant | MODIFIER | lncRNA |
| *Triceps* | 3:73108216:G:C | 3 | 913.8 | 190 | 0 | 0 | 1 | 3:73108216:G:C | 0.2336 | RNU2-64P; LOC107986098 | upstream gene variant; intron variant, non-coding transcript variant | MODIFIER | snRNA |
| *Triceps* | 7:137052252:G:T | 7 | 973.2 | 57 | 0 | 0 | 1 | 7:137052252:G:T | 0.2507 | LOC349160 | intron variant, non-coding transcript variant | MODIFIER | lncRNA |
| *Triceps* | 11:116141210:A:G | 11 | 998.6 | 1017 | 0 | 0 | 2 | 11:116141210:A:G | 0.2246 | ENSG00000294837 | intron variant, non-coding transcript variant | MODIFIER | lncRNA |
| *Triceps* | 17:75090289:C:T | 17 | 934.6 | 39 | 0 | 0 | 4 | 17:75090289:C:T | 0.3719 | SLC16A5; Y_RNA | intron variant; upstream gene variant; intron variant, non-coding transcript variant; 5 prime UTR variant | MODIFIER | Protein coding |

*a) Signals were selected on conditional p-values (--cojo-slct, --cojo-p 5e-6, --cojo-collinear 0.9). The marginal P (S11a Table) and the joint P (S11b Table) from the final COJO model are both shown. The marginal p values can exceed $5×10^{-6}$ for a signal selected after conditioning (†). The joint p values can slightly exceed it because COJO re-estimates standard errors in the joint model (*).*

*b) Loci at which PAINTOR’s estimate of the prior effect variance was not positive could not be fine-mapped and are listed without credible sets (#).*

### S12 Table: Purity and LD-block structure of the 95% credible sets of conditionally independent signals in the meta-analysis and sex-stratified analyses.

| Analysis | Trait | Lead SNP | PIP (Lead SNP) | Range_cs (kb) | SNPs in cs | Purity (min $\lvert r \rvert$)[a] | Number of LD blocks[b] | SNPs in Top LD block | PIP (Top LD block) | SNPs with $\lvert r \rvert \geq 0.5$ with Top SNP[c] | PIP (SNPs with $\lvert r \rvert \geq 0.5$ with Top SNP) | $\lvert r \rvert$ (Lead SNP-Top SNP) | Localization[d,e] |
|---|---|---|---|---|---|---|---|---|---|---|---|---|---|
| Meta-analysis | Abdominal skinfold | 6:16899547:G:T | 0.3480 | 984.9 | 79 | <0.01 | 19 | 9 | 0.9096 | 11 | 0.9103 | 1 | One LD block |
| Meta-analysis | Abdominal skinfold | 8:138645181:T:A | 0.6804 | 999.2 | 1591 | <0.01 | 166 | 4 | 0.7321 | 6 | 0.7496 | 1 | Not localized |
| Meta-analysis | Abdominal skinfold | 10:52826734:TCTC:T | 0.1879 | 958 | 242 | <0.01 | 24 | 1 | 0.1879 | 1 | 0.1879 | 1 | Not localized |
| Meta-analysis | Abdominal skinfold | 10:92845304:G:A | 0.0281 | 258.3 | 124 | 0.20 | 3 | 121 | 0.9427 | 123 | 0.9446 | 0.9952 | One LD block |
| Meta-analysis | Abdominal skinfold | 11:96937284:A:C | 0.0400 | 98.6 | 38 | 0.92 | 1 | 38 | 0.9541 | 38 | 0.9541 | 1 | Pure credible set |
| Meta-analysis | Abdominal skinfold | 12:8883177:G:A | 0.4105 | 981.1 | 334 | <0.01 | 24 | 35 | 0.8906 | 35 | 0.8906 | 1 | One LD block |
| Meta-analysis | Abdominal skinfold | 15:76318238:A:T | 0.1883 | 801.7 | 34 | 0.61 | 1 | 34 | 0.9510 | 34 | 0.9510 | 1 | Pure credible set |
| Meta-analysis | Abdominal skinfold | 15:77545511:C:T | 0.5239 | 530.3 | 16 | 0.04 | 2 | 2 | 0.9108 | 2 | 0.9108 | 1 | One LD block |
| Meta-analysis | Abdominal skinfold | 17:79335608:C:T | 0.1436 | 451.8 | 88 | <0.01 | 7 | 26 | 0.3572 | 30 | 0.4522 | 1 | Not localized |
| Meta-analysis | Abdominal skinfold | 22:44489710:A:G[f] | - | - | - | - | - | - | - | - | - | - | - |
| Meta-analysis | Forearm skinfold | 1:78556513:T:C | 0.1214 | 590.2 | 46 | 0.43 | 2 | 13 | 0.7981 | 45 | 0.9382 | 0.998 | Predominantly one LD block |
| Meta-analysis | Forearm skinfold | 1:230745317:C:T | 0.1284 | 949.2 | 404 | <0.01 | 35 | 1 | 0.1284 | 1 | 0.1284 | 1 | Not localized |
| Meta-analysis | Forearm skinfold | 2:109630958:C:T | 0.0811 | 121.6 | 22 | 0.90 | 1 | 22 | 0.9518 | 22 | 0.9518 | 1 | Pure credible set |
| Meta-analysis | Forearm skinfold | 3:12441019:G:T | 0.6278 | 149 | 6 | 0.91 | 1 | 6 | 0.9536 | 6 | 0.9536 | 1 | Pure credible set |
| Meta-analysis | Forearm skinfold | 3:30872153:C:A | 0.0859 | 459.7 | 78 | 0.15 | 5 | 29 | 0.7735 | 75 | 0.9453 | 1 | Predominantly one LD block |
| Meta-analysis | Forearm skinfold | 5:2384602:C:G | 0.0833 | 729.4 | 54 | <0.01 | 9 | 22 | 0.9423 | 26 | 0.9441 | 1 | One LD block |
| Meta-analysis | Forearm skinfold | 6:128078512:C:T | 0.0436 | 165.7 | 51 | 0.88 | 1 | 51 | 0.9531 | 51 | 0.9531 | 0.8783 | Pure credible set |
| Meta-analysis | Forearm skinfold | 9:14846995:C:T | 0.1853 | 990 | 88 | <0.01 | 17 | 8 | 0.7832 | 14 | 0.8363 | 0.8891 | Predominantly one LD block |
| Meta-analysis | Forearm skinfold | 11:24720295:T:A | 0.1667 | 579.1 | 73 | 0.05 | 8 | 8 | 0.8441 | 10 | 0.8570 | 0.9967 | Predominantly one LD block |
| Meta-analysis | Forearm skinfold | 16:81140996:A:C | 0.0583 | 234.8 | 57 | 0.18 | 3 | 53 | 0.8859 | 54 | 0.8883 | 0.9315 | Predominantly one LD block |
| Meta-analysis | Forearm skinfold | 17:50555682:G:A | 0.1728 | 21.8 | 11 | 0.99 | 1 | 11 | 0.9611 | 11 | 0.9611 | 0.9976 | Pure credible set |
| Meta-analysis | Forearm skinfold | 17:65969239:G:A | 0.1401 | 898.1 | 742 | <0.01 | 13 | 8 | 0.2376 | 19 | 0.4043 | 1 | Not localized |

| | | | | | | | | | | | | |
|---|---|---|---|---|---|---|---|---|---|---|---|---|
| Meta-analysis | Subscapular skinfold | 4:37913653:G:A | 0.3541 | 949.4 | 383 | <0.01 | 62 | 5 | 0.5521 | 43 | 0.7110 | 1 | Not localized |
| Meta-analysis | Subscapular skinfold | 4:170712621:G:A | 0.0243 | 156.6 | 146 | 0.60 | 1 | 146 | 0.9501 | 146 | 0.9501 | 1 | Pure credible set |
| Meta-analysis | Subscapular skinfold | 5:18788713:C:T | 0.3969 | 43.2 | 12 | 0.94 | 1 | 12 | 0.9604 | 12 | 0.9604 | 1 | Pure credible set |
| Meta-analysis | Subscapular skinfold | 6:91502173:T:G | 0.5486 | 997.8 | 832 | <0.01 | 59 | 2 | 0.5488 | 55 | 0.6811 | 1 | Not localized |
| Meta-analysis | Subscapular skinfold | 6:169835797:G:T | 0.0649 | 775.6 | 222 | 0.11 | 4 | 211 | 0.9058 | 211 | 0.9058 | 1 | One LD block |
| Meta-analysis | Subscapular skinfold | 8:41342622:C:T | 0.8306 | 995.1 | 618 | <0.01 | 72 | 6 | 0.8369 | 22 | 0.8682 | 1 | One LD block |
| Meta-analysis | Subscapular skinfold | 15:68770607:C:T | 0.5279 | 15 | 13 | 0.89 | 1 | 13 | 0.9517 | 13 | 0.9517 | 1 | Pure credible set |
| Meta-analysis | Subscapular skinfold | 16:82793423:C:G | 0.2273 | 991.1 | 318 | <0.01 | 45 | 5 | 0.7001 | 41 | 0.8151 | 1 | Not localized |
| Meta-analysis | Subscapular skinfold | 17:47813532:A:G | 0.4413 | 991.4 | 974 | <0.01 | 55 | 13 | 0.7685 | 42 | 0.7802 | 1 | One LD block |
| Meta-analysis | Subscapular skinfold | 17:68140179:G:C | 0.0449 | 958.3 | 443 | <0.01 | 26 | 105 | 0.8282 | 113 | 0.8458 | 1 | One LD block |
| Meta-analysis | Subscapular skinfold | 17:70984038:A:G | 0.5426 | 974.6 | 99 | <0.01 | 8 | 11 | 0.7146 | 22 | 0.7274 | 1 | Not localized |
| Meta-analysis | Subscapular skinfold | 17:75303550:A:G | 0.0558 | 837 | 219 | <0.01 | 11 | 2 | 0.0588 | 90 | 0.8468 | 1 | Not localized |
| Meta-analysis | Suprailiac skinfold | 1:94129998:T:G | 0.2291 | 8.9 | 8 | 0.99 | 1 | 8 | 0.9955 | 8 | 0.9955 | 1 | Pure credible set |
| Meta-analysis | Suprailiac skinfold | 1:110445953:G:A | 0.4033 | 619.2 | 83 | <0.01 | 6 | 22 | 0.8636 | 23 | 0.8644 | 1 | One LD block |
| Meta-analysis | Suprailiac skinfold | 1:167528771:G:A | 0.8870 | 845.1 | 50 | <0.01 | 16 | 3 | 0.9223 | 5 | 0.9243 | 1 | One LD block |
| Meta-analysis | Suprailiac skinfold | 2:134079617:GA:G | 0.2717 | 329.5 | 12 | 0.77 | 1 | 12 | 0.9619 | 12 | 0.9619 | 1 | Pure credible set |
| Meta-analysis | Suprailiac skinfold | 2:231000740:C:T | 0.0616 | 576.5 | 132 | <0.01 | 11 | 39 | 0.8667 | 64 | 0.8807 | 0.9705 | One LD block |
| Meta-analysis | Suprailiac skinfold | 3:51126533:C:A | 0.0151 | 995.7 | 508 | 0.82 | 1 | 508 | 0.9504 | 508 | 0.9504 | 0.9527 | Pure credible set |
| Meta-analysis | Suprailiac skinfold | 6:106945375:T:C | 0.9198 | 242.4 | 4 | 0.14 | 2 | 1 | 0.9198 | 1 | 0.9198 | 1 | One LD block |
| Meta-analysis | Suprailiac skinfold | 6:123392972:C:T | 0.0805 | 490.2 | 122 | 0.06 | 4 | 28 | 0.7214 | 102 | 0.9119 | 1 | Not localized |
| Meta-analysis | Suprailiac skinfold | 10:115835028:C:T | 0.3192 | 591.2 | 12 | 0.84 | 1 | 12 | 0.9614 | 12 | 0.9614 | 1 | Pure credible set |
| Meta-analysis | Suprailiac skinfold | 12:22922089:C:T[f] | - | - | - | - | - | - | - | - | - | - | - |
| Meta-analysis | Suprailiac skinfold | 14:30877806:T:C | 0.5867 | 554.5 | 62 | 0.12 | 5 | 2 | 0.5884 | 58 | 0.9452 | 1 | Not localized |
| Meta-analysis | Suprailiac skinfold | 14:55885990:T:A | 0.2272 | 618.5 | 119 | <0.01 | 9 | 7 | 0.7416 | 60 | 0.8803 | 1 | Not localized |
| Meta-analysis | Suprailiac skinfold | 15:43150358:A:G | 0.4350 | 437.8 | 7 | 0.47 | 2 | 3 | 0.5734 | 7 | 0.9529 | 1 | Not localized |
| Meta-analysis | Suprailiac skinfold | 16:81023888:T:G | 0.0745 | 319.1 | 92 | <0.01 | 5 | 55 | 0.9181 | 58 | 0.9217 | 1 | One LD block |

| | | | | | | | | | | | | | |
|---|---|---|---|---|---|---|---|---|---|---|---|---|---|
| Meta-analysis | Suprailiac skinfold | 22:22701401:C:T | 0.2365 | 220 | 10 | <0.01 | 3 | 6 | 0.8952 | 6 | 0.8952 | 0.8073 | Predominantly one LD block |
| Meta-analysis | Triceps skinfold | 3:12758586:C:T | 0.6874 | 611.7 | 126 | 0.37 | 3 | 86 | 0.8442 | 126 | 0.9503 | 1 | Predominantly one LD block |
| Meta-analysis | Triceps skinfold | 4:120033695:A:T | 0.7226 | 997.7 | 916 | <0.01 | 52 | 4 | 0.7253 | 8 | 0.7285 | 1 | Not localized |
| Meta-analysis | Triceps skinfold | 10:82423627:T:C | 0.4997 | 990.3 | 471 | <0.01 | 59 | 6 | 0.9173 | 10 | 0.9239 | 1 | One LD block |
| Meta-analysis | Triceps skinfold | 13:45341346:A:C | 0.1104 | 102.5 | 51 | 0.87 | 1 | 51 | 0.9532 | 51 | 0.9532 | 1 | Pure credible set |
| Meta-analysis | Triceps skinfold | 13:84824496:T:C | 0.3202 | 690.3 | 17 | 0.03 | 2 | 13 | 0.9283 | 13 | 0.9283 | 1 | One LD block |
| Meta-analysis | Triceps skinfold | 14:97193936:G:C | 0.2752 | 993.8 | 102 | <0.01 | 22 | 8 | 0.9277 | 8 | 0.9277 | 1 | One LD block |
| Meta-analysis | Triceps skinfold | 15:69279329:C:T | 0.1928 | 848.8 | 215 | <0.01 | 10 | 70 | 0.7356 | 88 | 0.7996 | 1 | Not localized |
| Meta-analysis | Triceps skinfold | 15:97401230:T:C | 0.5662 | 968.6 | 1013 | <0.01 | 113 | 7 | 0.5921 | 32 | 0.7721 | 1 | Not localized |
| Meta-analysis | Triceps skinfold | 16:804689:G:C | 0.4202 | 314 | 26 | 0.01 | 4 | 22 | 0.9306 | 22 | 0.9306 | 1 | One LD block |
| Meta-analysis | Triceps skinfold | 16:55875358:T:A | 0.7852 | 963.6 | 294 | <0.01 | 30 | 21 | 0.7897 | 25 | 0.7917 | 1 | Predominantly one LD block |
| Meta-analysis | Triceps skinfold | 16:88276977:C:G | 0.1920 | 410.5 | 52 | <0.01 | 9 | 5 | 0.8997 | 7 | 0.9064 | 0.999 | One LD block |
| Meta-analysis | Triceps skinfold | 20:55364403:C:G | 0.3616 | 970.5 | 310 | <0.01 | 41 | 8 | 0.8559 | 40 | 0.9008 | 1 | One LD block |
| Male | Abdominal skinfold | 1:100347352:T:C | 0.2290 | 998.7 | 1038 | <0.01 | 58 | 21 | 0.3481 | 203 | 0.6650 | 1 | Not localized |
| Male | Abdominal skinfold | 12:1425065:T:G | 0.2610 | 991.6 | 445 | <0.01 | 57 | 1 | 0.261 | 20 | 0.5777 | 1 | Not localized |
| Male | Abdominal skinfold | 13:40481795:C:A | 0.2524 | 957.9 | 1033 | <0.01 | 82 | 242 | 0.8144 | 277 | 0.8242 | 1 | One LD block |
| Male | Abdominal skinfold | 15:77545511:C:T | 0.5861 | 482.7 | 29 | <0.01 | 5 | 3 | 0.9383 | 3 | 0.9383 | 1 | One LD block |
| Male | Abdominal skinfold | 18:70621235:GT:G | 0.0570 | 466.2 | 76 | 0.02 | 5 | 59 | 0.8741 | 59 | 0.8741 | 1 | One LD block |
| Male | Abdominal skinfold | 20:40068495:A:G | 0.3106 | 986.8 | 463 | <0.01 | 44 | 10 | 0.3501 | 61 | 0.8543 | 1 | Not localized |
| Male | Forearm skinfold | 4:83489669:A:C[f] | - | - | - | - | - | - | - | - | - | - | - |
| Male | Forearm skinfold | 14:80684893:G:A | 0.0617 | 511.7 | 233 | <0.01 | 6 | 96 | 0.8538 | 96 | 0.8538 | 1 | Predominantly one LD block |
| Male | Forearm skinfold | 19:56626911:A:G | 0.6464 | 999 | 1247 | <0.01 | 173 | 2 | 0.7832 | 2 | 0.7832 | 1 | One LD block |
| Male | Subscapular skinfold | 1:43990199:T:C | 0.6621 | 926 | 438 | <0.01 | 18 | 38 | 0.7059 | 78 | 0.7608 | 1 | Not localized |
| Male | Subscapular skinfold | 1:102325728:A:C | 0.2822 | 997.3 | 939 | <0.01 | 35 | 29 | 0.7016 | 82 | 0.7582 | 1 | Not localized |
| Male | Subscapular skinfold | 2:197353811:C:G | 0.0270 | 545.5 | 157 | 0.53 | 1 | 157 | 0.9502 | 157 | 0.9502 | 1 | Pure credible set |
| Male | Subscapular skinfold | 6:63574674:AG:A | 0.3692 | 505.1 | 8 | 0.96 | 1 | 8 | 0.951 | 8 | 0.9510 | 1 | Pure credible set |

| | | | | | | | | | | | | |
|---|---|---|---|---|---|---|---|---|---|---|---|---|
| Male | Subscapular skinfold | 7:72489556:C:CA | 0.1256 | 120.1 | 30 | 0.67 | 1 | 30 | 0.952 | 30 | 0.9520 | 1 | Pure credible set |
| Male | Subscapular skinfold | 8:127471690:C:T | 0.3085 | 983 | 355 | <0.01 | 35 | 7 | 0.5224 | 40 | 0.8699 | 1 | Not localized |
| Male | Subscapular skinfold | 9:6637267:G:A | 0.3543 | 994.2 | 117 | <0.01 | 18 | 10 | 0.9263 | 10 | 0.9263 | 1 | One LD block |
| Male | Subscapular skinfold | 13:49535011:G:GTGAC | 0.1847 | 110.8 | 25 | 0.41 | 2 | 24 | 0.9479 | 25 | 0.9508 | 1 | One LD block |
| Male | Subscapular skinfold | 14:38129851:G:A | 0.2956 | 73.1 | 4 | 0.86 | 1 | 4 | 0.991 | 4 | 0.9910 | 1 | Pure credible set |
| Male | Subscapular skinfold | 14:55752672:G:C | 0.6380 | 633.1 | 188 | <0.01 | 10 | 3 | 0.6895 | 3 | 0.6895 | 1 | Not localized |
| Male | Subscapular skinfold | 19:42542022:T:C | 0.0337 | 273.2 | 128 | 0.74 | 1 | 128 | 0.9506 | 128 | 0.9506 | 1 | Pure credible set |
| Male | Subscapular skinfold | 21:17355264:T:C | 0.1933 | 997.4 | 396 | <0.01 | 40 | 4 | 0.2218 | 72 | 0.6770 | 1 | Not localized |
| Male | Suprailiac skinfold | 2:84311301:G:A | 0.9029 | 983.8 | 754 | <0.01 | 43 | 2 | 0.9033 | 3 | 0.9036 | 1 | One LD block |
| Male | Suprailiac skinfold | 2:223010792:A:T | 0.7302 | 380.5 | 7 | 0.70 | 1 | 7 | 0.9508 | 7 | 0.9508 | 1 | Pure credible set |
| Male | Suprailiac skinfold | 3:38641530:G:C | 0.1562 | 540 | 55 | <0.01 | 9 | 19 | 0.8756 | 29 | 0.8886 | 1 | One LD block |
| Male | Suprailiac skinfold | 6:147570369:A:G | 0.0714 | 30.7 | 24 | 0.88 | 1 | 24 | 0.9545 | 24 | 0.9545 | 0.9329 | Pure credible set |
| Male | Suprailiac skinfold | 6:167420715:A:G | 0.2208 | 997.9 | 1333 | <0.01 | 147 | 8 | 0.6859 | 31 | 0.7045 | 1 | Not localized |
| Male | Suprailiac skinfold | 8:132210035:C:T | 0.2956 | 517 | 14 | 0.05 | 4 | 7 | 0.9341 | 7 | 0.9341 | 1 | One LD block |
| Male | Suprailiac skinfold | 9:19360875:T:C | 0.1947 | 220.1 | 15 | 0.72 | 1 | 15 | 0.9547 | 15 | 0.9547 | 1 | Pure credible set |
| Male | Suprailiac skinfold | 9:66648337:G:A | 0.4802 | 88.7 | 2 | 1.00 | 1 | 2 | 0.9604 | 2 | 0.9604 | 1 | Pure credible set |
| Male | Suprailiac skinfold | 10:39560472:G:A | 0.5908 | 574.8 | 1743 | <0.01 | 86 | 1 | 0.5908 | 10 | 0.5985 | 1 | Not localized |
| Male | Suprailiac skinfold | 11:99011451:T:C | 0.0362 | 27.4 | 67 | 0.96 | 1 | 67 | 0.9524 | 67 | 0.9524 | 1 | Pure credible set |
| Male | Suprailiac skinfold | 14:38129851:G:A | 0.3267 | 987.9 | 182 | <0.01 | 36 | 4 | 0.9366 | 4 | 0.9366 | 1 | One LD block |
| Male | Suprailiac skinfold | 14:53913279:GC:G | 0.5276 | 984.9 | 426 | <0.01 | 55 | 5 | 0.7495 | 6 | 0.7512 | 1 | Not localized |
| Male | Suprailiac skinfold | 15:69770928:G:T | 0.7279 | 977.6 | 482 | <0.01 | 68 | 7 | 0.7898 | 57 | 0.8120 | 1 | One LD block |
| Male | Triceps skinfold | 3:12758586:C:T | 0.3376 | 596.2 | 237 | <0.01 | 14 | 138 | 0.5556 | 189 | 0.6566 | 1 | Not localized |
| Male | Triceps skinfold | 4:11623964:G:A | 0.1885 | 326.2 | 203 | <0.01 | 7 | 14 | 0.2149 | 43 | 0.6918 | 1 | Not localized |
| Male | Triceps skinfold | 4:180382073:G:A | 0.5816 | 98.8 | 4 | 0.65 | 1 | 4 | 0.9501 | 4 | 0.9501 | 1 | Pure credible set |
| Male | Triceps skinfold | 5:90910368:C:A | 0.1325 | 100.8 | 76 | 0.70 | 1 | 76 | 0.9501 | 76 | 0.9501 | 0.973 | Pure credible set |
| Male | Triceps skinfold | 6:36937505:G:A | 0.8606 | 998.4 | 628 | <0.01 | 85 | 2 | 0.8786 | 2 | 0.8786 | 1 | One LD block |

| | | | | | | | | | | | | | |
|---|---|---|---|---|---|---|---|---|---|---|---|---|---|
| Male | Triceps skinfold | 11:25178794:G:A | 0.9637 | 0 | 1 | 1.00 | 1 | 1 | 0.9637 | 1 | 0.9637 | 1 | Pure credible set |
| Male | Triceps skinfold | 11:95602493:C:T | 0.9183 | 132.4 | 60 | 0.01 | 6 | 2 | 0.9199 | 2 | 0.9199 | 1 | One LD block |
| Male | Triceps skinfold | 13:45341346:A:C | 0.1106 | 95.2 | 48 | 0.88 | 1 | 48 | 0.9523 | 48 | 0.9523 | 1 | Pure credible set |
| Male | Triceps skinfold | 17:67608203:T:C | 0.6471 | 992 | 274 | <0.01 | 33 | 2 | 0.8945 | 6 | 0.9040 | 1 | One LD block |
| Male | Triceps skinfold | 21:31224160:T:C | 0.3801 | 324.5 | 88 | 0.10 | 3 | 3 | 0.7688 | 3 | 0.7688 | 1 | Predominantly one LD block |
| Male | Triceps skinfold | 22:50518897:C:T | 0.1181 | 786.9 | 2130 | <0.01 | 161 | 38 | 0.3536 | 48 | 0.3581 | 1 | Not localized |
| Female | Abdominal skinfold | 3:73108216:G:C[f] | - | - | - | - | - | - | - | - | - | - | - |
| Female | Abdominal skinfold | 10:1538978:G:A[f] | - | - | - | - | - | - | - | - | - | - | - |
| Female | Abdominal skinfold | 10:75923786:T:C | 0.6778 | 986.2 | 385 | <0.01 | 17 | 1 | 0.6778 | 3 | 0.6794 | 1 | Not localized |
| Female | Abdominal skinfold | 10:111292414:A:C | 0.1699 | 972.2 | 359 | <0.01 | 34 | 31 | 0.7524 | 51 | 0.7562 | 1 | Not localized |
| Female | Abdominal skinfold | 12:13732409:A:G | 0.0465 | 688.2 | 272 | <0.01 | 10 | 32 | 0.2411 | 65 | 0.7088 | 1 | Not localized |
| Female | Abdominal skinfold | 13:60233805:G:T | 0.3677 | 886.7 | 39 | <0.01 | 4 | 19 | 0.7056 | 20 | 0.8966 | 1 | Not localized |
| Female | Abdominal skinfold | 16:55146208:CTCT:C | 0.4127 | 999.2 | 768 | <0.01 | 75 | 11 | 0.8544 | 27 | 0.8573 | 1 | One LD block |
| Female | Abdominal skinfold | 16:80512286:T:C | 0.4153 | 991.7 | 1204 | <0.01 | 96 | 3 | 0.4590 | 97 | 0.6311 | 1 | Not localized |
| Female | Abdominal skinfold | 17:35353788:G:A | 0.4903 | 999 | 1486 | <0.01 | 117 | 32 | 0.5043 | 32 | 0.5043 | 1 | Not localized |
| Female | Abdominal skinfold | 18:78291172:A:T | 0.6169 | 999.6 | 443 | <0.01 | 44 | 4 | 0.6210 | 23 | 0.7321 | 1 | Not localized |
| Female | Abdominal skinfold | 19:5155362:T:C | 0.2868 | 998.6 | 1053 | <0.01 | 97 | 2 | 0.3835 | 89 | 0.6934 | 1 | Not localized |
| Female | Forearm skinfold | 3:12441019:G:T | 0.7867 | 149 | 5 | 0.92 | 1 | 5 | 0.9722 | 5 | 0.9722 | 1 | Pure credible set |
| Female | Forearm skinfold | 3:31188713:C:A[f] | - | - | - | - | - | - | - | - | - | - | - |
| Female | Forearm skinfold | 4:98956251:T:G | 0.7561 | 969.7 | 372 | <0.01 | 26 | 4 | 0.7609 | 73 | 0.8007 | 1 | One LD block |
| Female | Forearm skinfold | 4:152011111:A:G | 0.3558 | 267.8 | 60 | 0.03 | 6 | 29 | 0.8757 | 48 | 0.9040 | 1 | One LD block |
| Female | Forearm skinfold | 9:125446648:A:C | 0.4747 | 272.1 | 71 | 0.46 | 2 | 70 | 0.9454 | 71 | 0.9509 | 1 | One LD block |
| Female | Forearm skinfold | 12:48546598:C:T | 0.1524 | 480.5 | 92 | <0.01 | 5 | 82 | 0.9408 | 88 | 0.9467 | 1 | One LD block |
| Female | Forearm skinfold | 14:48922666:A:G[f] | - | - | - | - | - | - | - | - | - | - | - |
| Female | Forearm skinfold | 17:7554474:T:C | 0.3927 | 992.5 | 133 | <0.01 | 19 | 19 | 0.8589 | 19 | 0.8589 | 1 | Predominantly one LD block |
| Female | Forearm skinfold | 17:50560158:C:T | 0.0629 | 19.2 | 10 | 0.99 | 1 | 10 | 0.9716 | 10 | 0.9716 | 0.996 | Pure credible set |

| | | | | | | | | | | | | | |
|---|---|---|---|---|---|---|---|---|---|---|---|---|---|
| Female | Forearm skinfold | 20:61233003:A:G | 0.3429 | 999.8 | 787 | <0.01 | 74 | 59 | 0.7980 | 130 | 0.8557 | 1 | One LD block |
| Female | Forearm skinfold | 22:45219893:G:T | 0.2186 | 394.2 | 55 | <0.01 | 3 | 16 | 0.5459 | 16 | 0.5459 | 1 | Not localized |
| Female | Subscapular skinfold | 1:232482797:G:A | 0.6308 | 997.9 | 1756 | <0.01 | 175 | 10 | 0.7168 | 20 | 0.7272 | 1 | Not localized |
| Female | Subscapular skinfold | 3:83753675:A:G | 0.4135 | 927.6 | 317 | <0.01 | 11 | 7 | 0.7966 | 71 | 0.8627 | 1 | Predominantly one LD block |
| Female | Subscapular skinfold | 5:18788713:C:T | 0.1737 | 43.2 | 13 | 0.93 | 1 | 13 | 0.9502 | 13 | 0.9502 | 1 | Pure credible set |
| Female | Subscapular skinfold | 5:165568334:T:C | 0.3977 | 121.1 | 4 | 0.45 | 2 | 3 | 0.9413 | 3 | 0.9413 | 1 | One LD block |
| Female | Subscapular skinfold | 7:95404139:T:C | 0.5143 | 998.5 | 577 | <0.01 | 62 | 11 | 0.8861 | 12 | 0.8863 | 1 | One LD block |
| Female | Subscapular skinfold | 8:17637344:T:C | 0.1179 | 678.9 | 434 | <0.01 | 27 | 95 | 0.3576 | 247 | 0.8846 | 1 | Not localized |
| Female | Subscapular skinfold | 9:4408185:C:T | 0.1752 | 284.8 | 51 | <0.01 | 8 | 15 | 0.8622 | 17 | 0.8787 | 1 | Predominantly one LD block |
| Female | Subscapular skinfold | 13:103333368:A:G | 0.4476 | 988.9 | 385 | <0.01 | 56 | 5 | 0.7459 | 58 | 0.7521 | 1 | Not localized |
| Female | Subscapular skinfold | 14:52274879:G:A | 0.8459 | 512.2 | 24 | 0.08 | 3 | 14 | 0.8973 | 18 | 0.9388 | 1 | One LD block |
| Female | Subscapular skinfold | 20:58467937:C:T | 0.5436 | 997.5 | 796 | <0.01 | 120 | 14 | 0.7682 | 71 | 0.8345 | 1 | Predominantly one LD block |
| Female | Subscapular skinfold | 20:61445418:C:T | 0.3201 | 67.5 | 5 | 0.85 | 1 | 5 | 0.9616 | 5 | 0.9616 | 1 | Pure credible set |
| Female | Suprailiac skinfold | 2:46842630:C:T | 0.3036 | 999.2 | 2295 | <0.01 | 170 | 2 | 0.3165 | 37 | 0.4936 | 1 | Not localized |
| Female | Suprailiac skinfold | 4:165752221:C:T | 0.2514 | 907.8 | 1071 | <0.01 | 73 | 3 | 0.5635 | 105 | 0.8428 | 1 | Not localized |
| Female | Suprailiac skinfold | 13:33136300:C:T | 0.7414 | 336 | 14 | <0.01 | 2 | 13 | 0.9486 | 13 | 0.9486 | 1 | One LD block |
| Female | Suprailiac skinfold | 14:90741734:A:G | 0.2735 | 980.8 | 769 | <0.01 | 71 | 9 | 0.5322 | 40 | 0.8146 | 1 | Not localized |
| Female | Suprailiac skinfold | 15:88223289:G:A | 0.5389 | 991.3 | 415 | <0.01 | 48 | 14 | 0.7073 | 70 | 0.8231 | 1 | Not localized |
| Female | Suprailiac skinfold | 18:77797803:G:T | 0.0404 | 25.2 | 32 | 0.97 | 1 | 32 | 0.9629 | 32 | 0.9629 | 1 | Pure credible set |
| Female | Suprailiac skinfold | 21:44328869:G:A | 0.1115 | 946.2 | 42 | 0.22 | 2 | 10 | 0.3102 | 10 | 0.3102 | 1 | Not localized |
| Female | Triceps skinfold | 1:26207506:C:T | 0.7276 | 205.2 | 5 | 0.60 | 1 | 5 | 0.9513 | 5 | 0.9513 | 1 | Pure credible set |
| Female | Triceps skinfold | 1:106824704:G:A | 0.6238 | 997.5 | 1432 | <0.01 | 74 | 3 | 0.7079 | 55 | 0.7613 | 1 | Not localized |
| Female | Triceps skinfold | 2:156796812:T:C | 0.2315 | 470.3 | 76 | 0.02 | 5 | 8 | 0.8817 | 20 | 0.8930 | 1 | One LD block |
| Female | Triceps skinfold | 2:213722435:G:A | 0.1069 | 886.5 | 76 | 0.02 | 4 | 46 | 0.8866 | 70 | 0.9268 | 1 | Predominantly one LD block |
| Female | Triceps skinfold | 3:28735381:T:C | 0.0862 | 999.1 | 939 | <0.01 | 63 | 83 | 0.8043 | 287 | 0.8642 | 1 | One LD block |
| Female | Triceps skinfold | 3:73108216:G:C | 0.2336 | 913.8 | 190 | <0.01 | 18 | 3 | 0.3314 | 66 | 0.8847 | 1 | Not localized |

| | | | | | | | | | | | | | |
|---|---|---|---|---|---|---|---|---|---|---|---|---|---|
| Female | Triceps skinfold | 7:137052252:G:T | 0.2507 | 973.2 | 57 | 0.02 | 3 | 29 | 0.5772 | 56 | 0.9481 | 1 | Not localized |
| Female | Triceps skinfold | 11:116141210:A:G | 0.2246 | 998.6 | 1017 | <0.01 | 91 | 8 | 0.5463 | 42 | 0.8061 | 1 | Not localized |
| Female | Triceps skinfold | 17:75090289:C:T | 0.3719 | 934.6 | 39 | <0.01 | 8 | 11 | 0.9252 | 12 | 0.9256 | 1 | One LD block |

*a. Purity: minimum absolute pairwise LD correlation ($|r|$) among the variants of the credible set (cs), as in Sum of Single Effects (SuSiE); sets with purity $\geq 0.5$ are pure.*

*b. LD blocks: the credible set was partitioned by complete-linkage clustering on $1 - |r|$, cut at $|r| = 0.5$, so that every pair of variants within a block has $|r| \geq 0.5$. The top LD block is the block containing the top SNP and its PIP is the sum of the PIPs of its variants.*

*c. SNPs with $|r| \geq 0.5$ with the top SNP (top SNP included) and their summed PIP. Unlike an LD block, these variants need not be correlated with each other.*

*d. Localization:*

- ***Pure credible set:*** *purity $\geq 0.5$.*
- ***One LD block:*** *the top LD block carries $\geq 80\%$ of the credible set's posterior probability, and no other block carries $\geq 0.05$. The remaining variants are low PIP variants added to reach the 95% coverage.*
- ***Predominantly one LD block:*** *the top LD block carries $\geq 80\%$, and another block carries $\geq 0.05$.*
- ***Not localized:*** *no LD block carries $< 80\%$ of the credible set's posterior probability.*

*e. Credible sets may be impure, or not localized, for the following reasons:*

- *(i) low-PIP variants added to a single major LD block to reach 95% coverage ("One LD block");*
- *(ii) a major and a minor LD block, each internally correlated but weakly correlated with each other ("Predominantly one LD block");*
- *(iii) extended LD in this founder population, in which many moderately correlated variants tag the top SNP without forming a single block (not-localized sets with most of their posterior probability on SNPs with $|r| \geq 0.5$ with the top SNP);*
- *(iv) weak association signals, whose posterior is spread over many weakly correlated variants (not-localized sets with most of their posterior probability outside SNPs correlated with the top SNP);*
- *(v) differences in allele frequency, which limit $|r|$ between variants on the same haplotype.*

*f. Not fine-mapped: PAINTOR's estimate of the prior effect variance at this locus was not positive.*

### S13 Table: Query of cis- eQTL within ± 100 bp around each GWAS lead variant

#### Full colocalization table (ranked by GRCP)

| Rank | Trait | Locus | Ensembl ID | Gene symbol | GRCP |
| --- | --- | --- | --- | --- | --- |
| 1 | Forearm | 17:50560158 | ENSG00000136449 | **MYCBPAP** | **0.905** |
| 2 | Forearm | 17:50560158 | ENSG00000250286 | *(lncRNA, antisense EPN3)* | 0.482 |
| 3 | Forearm | 3:12441019 | ENSG00000154743 | **TSEN2** | 0.246 |
| 4 | Suprailiac | 6:147570369 | ENSG00000203727 | **SAMD5** | 0.233 |
| 5 | Forearm | 17:50560158 | ENSG00000049283 | **EPN3** | 0.185 |
| 6 | Forearm | 17:50560158 | ENSG00000006282 | SPATA20 | 0.061 |
| 7 | Suprailiac | 1:94129998 | ENSG00000198691 | ABCA4 | 0.046 |
| 8 | Forearm | 17:50560158 | ENSG00000108846 | ABCC3 | 0.041 |
| 9 | Suprailiac | 1:94129998 | ENSG00000137962 | ARHGAP29 | 0.03 |
| 10 | Forearm | 17:50560158 | ENSG00000006283 | **CACNA1G** | 0.027 |
| 11 | Forearm | 17:50560158 | ENSG00000275897 | *(novel transcript)* | 0.027 |
| 12 | Forearm | 17:50560158 | ENSG00000136444 | RSAD1 | 0.023 |
| 13 | Forearm | 17:50560158 | ENSG00000136457 | CHAD | 0.019 |

### S14 Table: SNP heritability and pairwise genetic correlations among skinfold thicknesses

| | Bivariate-GREML | | | | | | | |
|---|---|---|---|---|---|---|---|---|
| **p1_p2** | **p1_h2** | **p1_h2 (SE)** | **p2_h2** | **p2_h2 (SE)** | **Rg** | **Rg (SE)** | **z** | **p** |
| ABD_female-FOR_female | 0.1916 | 0.0537 | 0.2506 | 0.0526 | 0.2553 | 0.1724 | 1.480772 | 1.39E-01 |
| ABD_female-SUB_female | 0.1969 | 0.0537 | 0.3255 | 0.0544 | 0.5640 | 0.1139 | 4.949853 | 7.43E-07 |
| ABD_female-SUP_female | 0.1964 | 0.0534 | 0.3192 | 0.0555 | 0.8266 | 0.0886 | 9.328778 | 1.07E-20 |
| ABD_female-TRI_female | 0.1934 | 0.0534 | 0.3238 | 0.0554 | 0.6342 | 0.1274 | 4.977976 | 6.43E-07 |
| ABD_male-ABD_female | 0.2265 | 0.0700 | 0.1900 | 0.0537 | 0.4547 | 0.2275 | 1.999112 | 4.56E-02 |
| ABD_male-FOR_female | 0.2193 | 0.0704 | 0.2515 | 0.0526 | -0.0756 | 0.1919 | -0.39406 | 6.94E-01 |
| ABD_male-FOR_male | 0.2213 | 0.0704 | 0.2401 | 0.0693 | 0.1191 | 0.2146 | 0.554689 | 5.79E-01 |
| ABD_male-SUB_female | 0.2277 | 0.0704 | 0.3290 | 0.0543 | 0.1661 | 0.1686 | 0.985028 | 3.25E-01 |
| ABD_male-SUB_male | 0.2253 | 0.0704 | 0.2758 | 0.0725 | 0.6371 | 0.1577 | 4.041081 | 5.32E-05 |
| ABD_male-SUP_female | 0.2241 | 0.0699 | 0.3219 | 0.0555 | 0.4086 | 0.1795 | 2.275614 | 2.29E-02 |
| ABD_male-SUP_male | 0.2151 | 0.0704 | 0.3201 | 0.0695 | 0.6012 | 0.1356 | 4.433506 | 9.27E-06 |
| ABD_male-TRI_female | 0.2269 | 0.0700 | 0.3278 | 0.0554 | 0.3877 | 0.1742 | 2.225918 | 2.60E-02 |
| ABD_male-TRI_male | 0.2178 | 0.0703 | 0.2660 | 0.0680 | 0.4483 | 0.1812 | 2.474286 | 1.34E-02 |
| FOR_female-SUB_female | 0.2519 | 0.0526 | 0.3268 | 0.0543 | 0.1263 | 0.1349 | 0.936716 | 3.49E-01 |
| FOR_female-SUP_female | 0.2498 | 0.0526 | 0.3211 | 0.0556 | 0.1736 | 0.1378 | 1.259993 | 2.08E-01 |
| FOR_female-TRI_female | 0.2514 | 0.0525 | 0.3234 | 0.0554 | 0.3812 | 0.1262 | 3.020076 | 2.53E-03 |
| FOR_male-ABD_female | 0.2420 | 0.0692 | 0.1975 | 0.0537 | -0.2666 | 0.2054 | -1.29789 | 1.94E-01 |
| FOR_male-FOR_female | 0.2394 | 0.0693 | 0.2501 | 0.0525 | 0.1932 | 0.1844 | 1.047739 | 2.95E-01 |
| FOR_male-SUB_female | 0.2408 | 0.0692 | 0.3276 | 0.0543 | -0.1596 | 0.1635 | -0.97615 | 3.29E-01 |
| FOR_male-SUB_male | 0.2481 | 0.0692 | 0.2764 | 0.0724 | 0.6472 | 0.1699 | 3.808573 | 1.40E-04 |
| FOR_male-SUP_female | 0.2400 | 0.0693 | 0.3224 | 0.0555 | -0.0311 | 0.1651 | -0.18831 | 8.51E-01 |
| FOR_male-SUP_male | 0.2409 | 0.0692 | 0.3240 | 0.0694 | 0.3319 | 0.1737 | 1.911501 | 5.59E-02 |
| FOR_male-TRI_female | 0.2395 | 0.0693 | 0.3254 | 0.0555 | 0.0080 | 0.1630 | 0.049371 | 9.61E-01 |
| FOR_male-TRI_male | 0.2399 | 0.0692 | 0.2698 | 0.0680 | 0.6099 | 0.1600 | 3.811821 | 1.38E-04 |
| SUB_female-SUP_female | 0.3296 | 0.0543 | 0.3163 | 0.0554 | 0.5609 | 0.0909 | 6.167871 | 6.92E-10 |
| SUB_female-TRI_female | 0.3263 | 0.0543 | 0.3261 | 0.0555 | 0.4535 | 0.1018 | 4.454139 | 8.42E-06 |
| SUB_male-ABD_female | 0.2739 | 0.0725 | 0.1940 | 0.0538 | 0.0224 | 0.1975 | 0.113315 | 9.10E-01 |
| SUB_male-FOR_female | 0.2743 | 0.0725 | 0.2515 | 0.0526 | 0.0518 | 0.1741 | 0.297404 | 7.66E-01 |
| SUB_male-SUB_female | 0.2735 | 0.0727 | 0.3260 | 0.0543 | 0.3508 | 0.1619 | 2.166746 | 3.03E-02 |
| SUB_male-SUP_female | 0.2728 | 0.0725 | 0.3215 | 0.0555 | 0.1437 | 0.1597 | 0.899455 | 3.68E-01 |
| SUB_male-SUP_male | 0.2704 | 0.0725 | 0.3226 | 0.0696 | 0.3595 | 0.1502 | 2.392548 | 1.67E-02 |
| SUB_male-TRI_female | 0.2730 | 0.0726 | 0.3244 | 0.0555 | 0.0723 | 0.1570 | 0.460235 | 6.45E-01 |
| SUB_male-TRI_male | 0.2733 | 0.0725 | 0.2671 | 0.0680 | 0.3644 | 0.1692 | 2.154018 | 3.12E-02 |
| SUP_female-TRI_female | 0.3200 | 0.0555 | 0.3241 | 0.0554 | 0.4872 | 0.1073 | 4.541933 | 5.57E-06 |
| SUP_male-ABD_female | 0.3249 | 0.0696 | 0.1943 | 0.0538 | 0.0928 | 0.1806 | 0.513818 | 6.07E-01 |
| SUP_male-FOR_female | 0.3216 | 0.0696 | 0.2520 | 0.0526 | -0.0711 | 0.1602 | -0.44367 | 6.57E-01 |
| SUP_male-SUB_female | 0.3271 | 0.0695 | 0.3283 | 0.0543 | 0.1117 | 0.1423 | 0.784653 | 4.33E-01 |
| SUP_male-SUP_female | 0.3242 | 0.0691 | 0.3220 | 0.0553 | 0.4336 | 0.1496 | 2.898043 | 3.75E-03 |
| SUP_male-TRI_female | 0.3269 | 0.0695 | 0.3256 | 0.0554 | 0.1879 | 0.1428 | 1.316162 | 1.88E-01 |
| SUP_male-TRI_male | 0.3300 | 0.0695 | 0.2737 | 0.0680 | 0.6694 | 0.1337 | 5.0079 | 5.50E-07 |
| TRI_male-ABD_female | 0.2622 | 0.0680 | 0.1926 | 0.0538 | 0.2169 | 0.2005 | 1.081773 | 2.79E-01 |
| TRI_male-FOR_female | 0.2653 | 0.0680 | 0.2517 | 0.0526 | -0.0983 | 0.1725 | -0.56986 | 5.69E-01 |
| TRI_male-SUB_female | 0.2660 | 0.0681 | 0.3264 | 0.0543 | -0.0070 | 0.1549 | -0.04486 | 9.64E-01 |
| TRI_male-SUP_female | 0.2622 | 0.0675 | 0.3236 | 0.0554 | 0.4241 | 0.1635 | 2.593503 | 9.50E-03 |
| TRI_male-TRI_female | 0.2620 | 0.0676 | 0.3218 | 0.0552 | 0.4541 | 0.1644 | 2.762205 | 5.74E-03 |
